# The BORCopathies are distinguished by early-onset neurodegeneration, cerebral hypomyelination, and pontine hypoplasia

**DOI:** 10.64898/2026.12.06.26369787

**Authors:** Sebahattin Cirak, Paul Atigbire

## Abstract

The biogenesis of lysosome-related organelles complex-1 (BLOC-1)-related complex (BORC) is an eight-subunit assembly recruiting ARL8 to drive anterograde axonal lysosome transport. Biallelic variants in five subunits (*BORCS5*, *BORCS7*, *BORCS8*, *BLOC1S1*, *SNAPIN*) cause the BORCopathies, early-onset neurodegenerative disorders distinguished from BLOC-1 Hermansky-Pudlak syndrome (HPS) by fetal-to-childhood brain involvement. To establish their clinical nosology, developmental biology, and assay needs across 199 unresolved ClinVar variants, we integrated 53 published individuals (38 families), ontology comparisons, multi-omics, functional audits, and GRCh38 modeling. Twelve fetuses (11 pregnancies) were terminated and five died prenatally or in early infancy. Postnatal magnetic resonance imaging showed hypomyelination or delayed myelination (27/32) and pontine or brainstem hypoplasia (20/32), co-occurring in 17/22 primary BORC-specific scans (17/18 both reported). Human Phenotype Ontology comparisons separated BORCopathies from BLOC-1 HPS (mean Lin similarity 0.606 versus 0.175). Developmental brain transcriptomics (524 samples), proteomics, CRISPR screens, and animal models revealed prenatal *SNAPIN* peaking, 8.7-fold lower BORCS8 protein abundance than SNAPIN, and mild cell-line depletion contrasting with mouse lethality. Published assays documented bidirectional binding-versus-dispersal discordance in 5/10 missense alleles tested in mammalian cells (6/11 including zebrafish-assayed *SNAPIN* p.Arg55Trp). Across 15 AlphaFold 3 octamers, unfitted AlphaMissense attribution led ordered-core ranking (area under the receiver operating characteristic curve 0.917 versus 0.472 refitted median). Structural and attribution rules routed 44 variants and external *BORCS7* p.Val32Glu to paired testing, while predicted brain chromatin compressed ±50-kb loci to 1.37%. These findings define the BORCopathies as a recognizable neuroradiological entity in which variant validation requires neuronal or organismal models and paired assembly-dispersal assays.

**Teaser:** The BORCopathies span fetal brain malformations and childhood neurodegeneration, with cerebral hypomyelination or delayed myelination and pontine or brainstem hypoplasia co-occurring in 17 of 22 primary BORC-specific postnatal scans. Multi-omics and paired functional audits show intact binding can coexist with failed lysosome dispersal, guiding targeted assays across eight subunits.

## Introduction

Neurons depend on anterograde axonal transport of lysosomes to clear damaged organelles, sustain signaling, and deliver axonal mRNA.^1–4^ The eight-subunit biogenesis of lysosome-related organelles complex-1 (BLOC-1)-related complex (BORC) recruits the small GTPase ARL8 to lysosomes and links them to kinesin-1 and kinesin-3 motors.^1–3^ Five subunits (BORCS5, BORCS6, BORCS7, BORCS8, and KXD1) belong exclusively to canonical BORC, whereas BLOC1S1, BLOC1S2, and SNAPIN also assemble into BLOC-1.^1^

Biallelic variants in *BORCS8*,^5^ *BORCS5*,^6^ *SNAPIN*,^7^ and *BLOC1S1*^8^ cause early-onset neurodegeneration, leukodystrophy, and developmental and epileptic encephalopathy (DEE), with *BLOC1S1* rated Moderate by ClinGen on 1 April 2026 (CCID:009372). In mice, a spontaneous *Borcs7* truncation causes dystrophic axonopathy.^9^ In March 2021, our group first reported a child with seizures, spasticity, and severe developmental delay homozygous for *BORCS7* c.247C>T (p.Gln83Ter) with familial segregation.^10^ Subsequent conference reports^11,12^ and Daimagüler’s 2022 doctoral dissertation detailed the clinical course, brain magnetic resonance imaging (MRI), muscle biopsy, and segregation of this family.^13^

After we locked our primary catalog, De Pace et al. reported 11 individuals from 10 families with nine biallelic *BORCS7* variants.^14^ In our preprint on the p.Gln83Ter index family, serial MRI between ages 3.5 and 5.4 years showed progressive cerebral volume loss and mild cerebellar atrophy.^15^ Together, these cohorts define five BORCopathy genes (*BORCS5*, *BORCS7*, *BORCS8*, *BLOC1S1*, *SNAPIN*; hereafter BORC-5). To avoid self-curation circularity and private chart data, our quantitative *BORCS7* Human Phenotype Ontology (HPO) profile uses only the public external De Pace et al. series. By contrast, four BLOC-1-specific genes (*DTNBP1*, *BLOC1S3*, *BLOC1S6*, *BLOC1S5*) cause Hermansky-Pudlak syndrome (HPS) with albinism and bleeding diathesis.^16–19^ Hybrid BORC and BLOC-1 assemblies diversify endosomal trafficking,^20^ and mild hypopigmentation occurs in some *BLOC1S1* patients.^8^

Clinical sequencing deposited 199 unresolved ClinVar single-nucleotide variants (SNVs) across all eight BORC genes: 196 missense variants of uncertain significance (VUS), one unclassified missense variant, one conflicting splice allele, and one nonsense VUS. Aggregate predictors collapse conservation, structure, and splicing into one score, leaving it unclear whether a rare allele requires subunit co-immunoprecipitation, lysosome-dispersal rescue, splicing assays, or transcript-stability testing.

Cryo-electron microscopy (cryo-EM) of *Caenorhabditis elegans* BORC provides the 7.8 Å crosslink-informed AlphaFold-refined model Protein Data Bank (PDB) 9TQB fitted into Electron Microscopy Data Bank (EMDB) EMD-56129^20^ alongside map EMD-62312.^21^ Together with EndoMAP.v1 crosslinks,^22^ these anchors evaluate human AlphaFold 3 octamer topology^23^ and Gaussian network models (GNM).^24,25^ Deep-learning models, including Illumina SpliceAI-2^26,27^ and 1-Mb AlphaGenome 2,^28–30^ predict splicing and chromatin shifts, while tumor-RNA ClinVar records supply independent splicing benchmarks.^31^ Cell-type-aware chromatin atlases narrow non-coding searches in unsolved neurodevelopmental cohorts.^32^

Here we first tested whether the five BORCopathies share a neurological signature separating them from BLOC-1 HPS across the interactome and HPO. We then built an auditable GRCh38 resource and wild-type University of California, Santa Cruz (UCSC) Genome Browser Track Hub covering all eight BORC subunits and five BLOC-1 comparators. This atlas integrates octamer structure, gnomAD population counts and constraint,^33,34^ Genotype-Tissue Expression (GTEx) brain expression,^35^ AlphaMissense attributions,^36^ splicing predictions, neighbor-masked predicted central nervous system (CNS) chromatin, and assay routing.

## Methods

### Clinical neuroimaging compilation, ontology clustering, and interactome mapping

We audited all 53 published BORC-5 patients across 38 families for postnatal MRI co-occurrence, separating terminations from spontaneous deaths and unreported fields from negatives (Tables S25–S25b, Supplemental Methods S9). Curated HPO profiles covered 12 genes across 252 terms plus a 268-term matrix spanning four BORC, four HPS, three EndoMAP.v1 partners (*ATP6V0A1*, *PI4K2A*, *RAB7A*),^37–41^ and *LAMTOR2* (Tables S9, S9b, and S11).^42–44^ Expanded 13-gene Lin Best-Match-Average clustering and Venn analyses used 57 external *BORCS7* terms (Tables S9c and S19, Supplemental Methods S6).^14^

Physical networks traced orders 1–3 from all eight BORC (All-8) or five BORC-specific (Spec-5) seeds in textmining-free STRING v12.0^45^ plus EndoMAP.v1, cross-checked in IntAct,^46^ Reactome,^47^ and five sensitivity graphs (Supplemental Methods S7). Interactors mapped onto 8,465 Online Mendelian Inheritance in Man (OMIM) diseases in HPO v2026-09-01 via global information content (IC).^48,49^ Excluding six neurological HPS genes left 2,128 interactors and 3,452 non-HPS OMIM genes for order-decay tests. Provenance, depth, and decay audits paired exploratory Benjamini-Hochberg (BH) and Benjamini-Yekutieli (BY) false discovery rate (FDR) tests across 19,095 terms (IC ≥ 1.5; Tables S20–S22).

### Gene anchors, clinical variants, and population annotation

Coordinates used GENCODE v46 Matched Annotation from NCBI and EMBL-EBI (MANE) Select transcripts on GRCh38 (Table 1, Supplemental Methods S1). ClinVar XML filtering yielded 251 intragenic SNVs and four translated frameshift indels (Table S4). SNVs comprised 14 germline pathogenic or likely pathogenic (P/LP), 9 benign or likely benign (B/LB), 199 unresolved, and 29 tumor-RNA records citing PMID 31275557.^31^ gnomAD v4.1 quality-passing (PASS) joins added 71 disjoint homozygote controls, totaling 322 SNVs (Tables S5 and S7).^34^

**Table 1.** Disease Status, Genomic Architecture, AlphaFold 3 Core Fractions, Adult CNS Expression, and gnomAD Constraint Across the Eight Human BORC Subunits.

| **Subunit** | **Module** | **Human Disease (OMIM / Status)** | **MANE Transcript (aa / exons)** | **Pure-CDS 3n Exons** | **NMD Escape (%)** | **AF3 Core / Interface (%)** | **9TQB Resolved (aa)** | **GTEx CNS Median TPM** | **gnomAD LOEUF / o/e mis** | **ClinVar SNVs (P/LP; Open)** | **gnomAD PASS Hom** |
|---|---|---|---|---|---|---|---|---|---|---|---|
| BORCS5 | BORC-specific | Neurodevelopmental/neurodegenerative disorder (ORPHA:85179) | ENST00000314565.9 (196 aa / 4 ex) | 1/2 | 48.0 | 60.7 / 55.1 | 124 | 4.0 | 1.15 / 0.98 | 5; 27 | 10 |
| BORCS6 | BORC-specific | No established Mendelian disease | ENST00000389017.6 (357 aa / 1 ex) | 0/0 | 100.0 | 28.3 / 29.1 | 92 | 9.9 | 1.15 / 1.00 | 0; 49 | 17 |
| BORCS7 | BORC-specific | Early-onset neurodegeneration (De Pace 2026, n=11; Cirak 2021–2026, n=1) | ENST00000339834.10 (106 aa / 5 ex) | 2/3 | 33.0 | 85.8 / 78.3 | 106 | 24.1 | 1.66 / 0.94 | 0; 16 | 4 |
| BORCS8 | BORC-specific | Infantile-onset neurodegeneration (OMIM:620987) | ENST00000462790.8 (119 aa / 6 ex) | 1/3 | 2.5 | 88.2 / 71.4 | 105 | 11.6 | 1.11 / 1.00 | 4; 28 | 9 |
| KXD1 | BORC-specific | No established Mendelian disease | ENST00000222307.9 (176 aa / 5 ex) | 1/2 | 53.4 | 54.0 / 42.6 | 49 | 28.2 | 0.87 / 0.79 | 0; 28 | 17 |
| BLOC1S1 | Shared (BORC/BLOC-1) | Hypomyelinating leukodystrophy & DEE (ClinGen Moderate) | ENST00000548925.6 (153 aa / 4 ex) | 0/2 | 35.3 | 79.7 / 60.1 | 101 | 59.8 | 0.96 / 1.12 | 0; 28 | 8 |
| BLOC1S2 | Shared (BORC/BLOC-1) | No established Mendelian disease | ENST00000370372.7 (142 aa / 5 ex) | 3/3 | 19.7 | 75.4 / 62.0 | 116 | 32.0 | 0.99 / 0.83 | 0; 8 | 7 |
| SNAPIN | Shared (BORC/BLOC-1) | Prenatal-onset neurodevelopmental disorder (OMIM:621393) | ENST00000368685.6 (136 aa / 4 ex) | 0/2 | 37.5 | 77.9 / 57.4 | 56 | 32.9 | 1.53 / 1.03 | 5; 15 | 11 |

*Note: gnomAD v4.1 PASS Hom lists all 83 coding or splice-region quality-passing (PASS) variants with reported homozygotes across the eight genes (10 + 17 + 4 + 9 + 17 + 8 + 7 + 11); excluding 10 coding or splice-region ClinVar overlaps and 2 coding indels yields the 71 disjoint population-homozygote SNV controls in Table S5. Abbreviations: aa, amino acids; AF3, AlphaFold 3; CDS, coding sequence; ClinGen, Clinical Genome Resource; CNS, central nervous system; DEE, developmental and epileptic encephalopathy; ex, exons; gnomAD, Genome Aggregation Database; GTEx, Genotype-Tissue Expression; Hom, homozygotes; LOEUF, loss-of-function observed/expected upper bound fraction; MANE, Matched Annotation from NCBI and EMBL-EBI; mis, missense; NMD, nonsense-mediated decay; o/e, observed/expected; OMIM, Online Mendelian Inheritance in Man; ORPHA, Orphanet; PASS, quality-filter passing; PDB, Protein Data Bank; P/LP, pathogenic or likely pathogenic; SNV, single-nucleotide variant; TPM, transcripts per million.*

### Octamer modeling, multi-omics mining, splicing, and CNS chromatin

Fifteen human BORC octamers spanned three AlphaFold 3 seeds.^23^ Against *C. elegans* PDB 9TQB,^20^ we compared 4.5 Å contacts, 10 Å packing, predicted local distance difference test (pLDDT), weighted 3D (Track 1) score, and Kirchhoff GNM coupling (Supplemental Methods S2).^24,25^ EMD-62312, eight EndoMAP.v1 crosslinks, and rigid solvent-accessible surface area (SASA) across 51 post-translational modifications (PTMs) served as comparators (Tables S12, S14).^21,22^

Multi-omics mining across 37 genes integrated BrainSpan RNA-seq (524 samples),^50^ BioPlex 3.0 affinity-purification mass spectrometry (AP-MS),^51^ and OpenCell copy numbers.^52^ We added DepMap CRISPR Chronos across ≤1,258 lines,^53^ Human Protein Atlas (HPA) v25.1,^54^ GTEx v10,^35^ and gnomAD v4.1.1 loss-of-function observed/expected upper bound fraction (LOEUF).^33^ Organismal catalogs compiled 860 mouse phenotype records and Alliance orthologs (Tables S2–S3, S23–S24, Supplemental Methods S8).^55^ Pre-mRNA tables captured 3n coding-sequence exon symmetry, 55-nt nonsense-mediated decay (NMD) zones, and leave-one-codon-out (LOCO) depletion (Supplemental Methods S3). SpliceAI-2^26,27^ scored 322 SNVs; 1-Mb AlphaGenome 2^28,29^ scored 14 P/LP SNVs and 15 brain splice candidates (Tables S6, S6b, S13).

Non-coding prioritization^32^ combined 660 ±50-kb Encyclopedia of DNA Elements (ENCODE) candidate *cis*-regulatory elements (cCREs), seven AlphaGenome 2 predicted CNS chromatin tracks, and AlphaGenome Variant Impact (AVI)^30^ saturation across 364,031 bp. Masking neighboring GENCODE v46 exons ±10 bp and extragenic splicing preceded Mann-Whitney tests and an 18-track UCSC Track Hub (Supplemental Methods S5, Tables S16–S17).

### Benchmarking, functional discordance audit, and external *BORCS7* testing

Zero supervised models used AlphaGenome inputs; AVI Phred and AVI AlphaMissense attribution^36^ ran unfitted. Native M0 logistic regression combined amino-acid-gated pLDDT, contacts, 10 Å packing, and GNM rigidity with SpliceAI-2, LOCO, consequence flags, and nonsense-gated NMD sensitivity (Supplemental Methods S4). Clustering within 25 bp or 5 residues formed 53 groups for 5-fold cross-validation (CV), Leave-One-Gene-Out (LOGO), and disjoint-chromosome CV. Metrics were receiver operating characteristic area under the curve (ROC-AUC) and average precision (AP; Table 2). Ordered-core sensitivity enumerated 5,040 balanced 5-fold splits (Supplemental Methods S9).

**Table 2.**
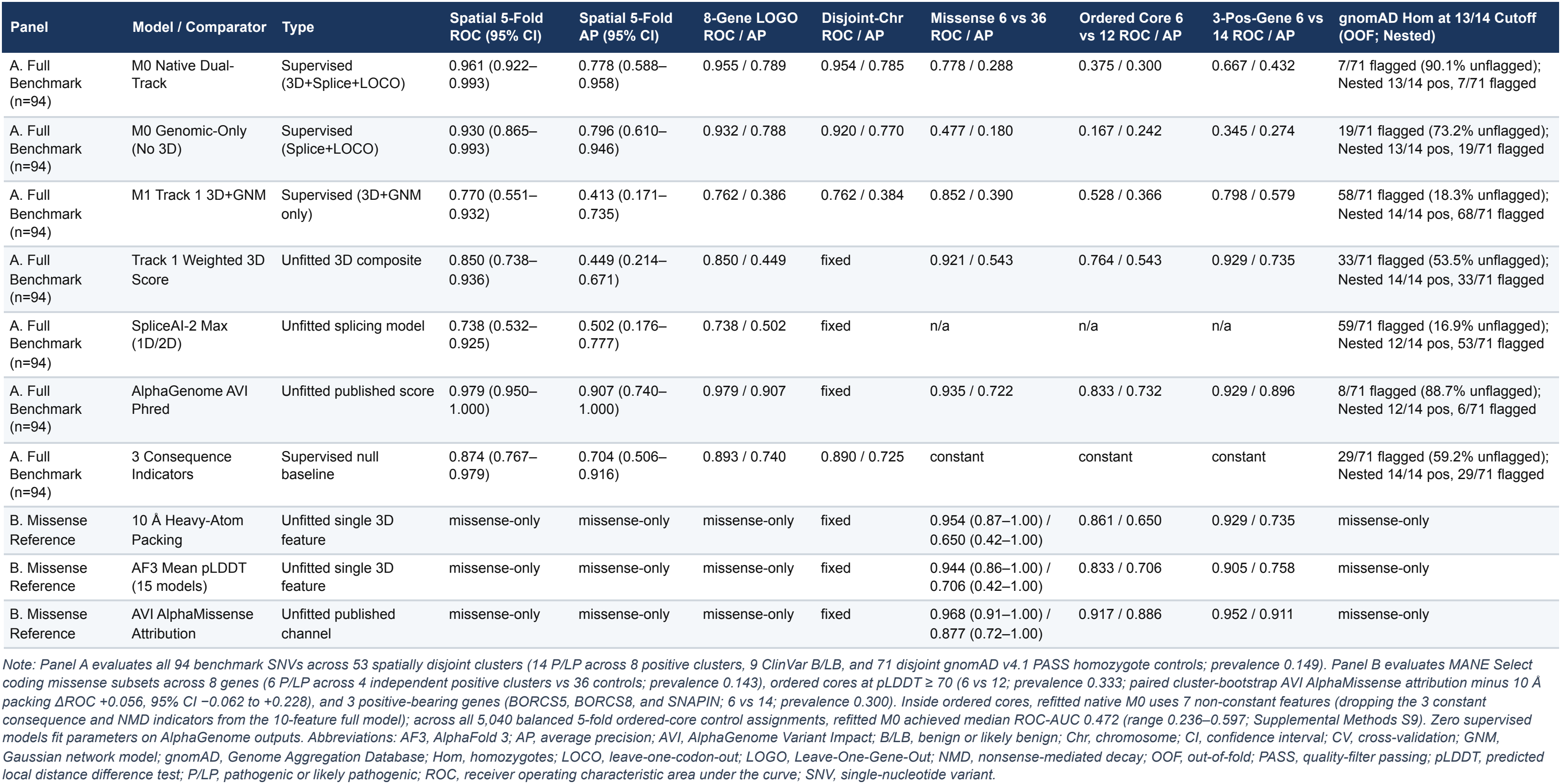
AlphaGenome-Compliant Native Benchmark and Unfitted Missense Reference Across Spatially Disjoint 5-Fold CV (53 clusters; M0 Native minus No-3D ΔROC +0.030 [−0.024 to +0.093]), 8-Gene LOGO, Disjoint-Chromosome CV, 8-Gene Missense (6 vs 36), Ordered Core (pLDDT ≥ 70, 6 vs 12), 3-Positive-Gene Missense (6 vs 14), and 13/14 Operating Points.

| **Panel** | **Model / Comparator** | **Type** | **Spatial 5-Fold ROC (95% CI)** | **Spatial 5-Fold AP (95% CI)** | **8-Gene LOGO ROC / AP** | **Disjoint-Chr ROC / AP** | **Missense 6 vs 36 ROC / AP** | **Ordered Core 6 vs 12 ROC / AP** | **3-Pos-Gene 6 vs 14 ROC / AP** | **gnomAD Hom at 13/14 Cutoff (OOF; Nested)** |
|---|---|---|---|---|---|---|---|---|---|---|
| A. Full Benchmark (n=94) | M0 Native Dual-Track | Supervised (3D+Splice+LOCO) | 0.961 (0.922–0.993) | 0.778 (0.588–0.958) | 0.955 / 0.789 | 0.954 / 0.785 | 0.778 / 0.288 | 0.375 / 0.300 | 0.667 / 0.432 | 7/71 flagged (90.1% unflagged); Nested 13/14 pos, 7/71 flagged |
| A. Full Benchmark (n=94) | M0 Genomic-Only (No 3D) | Supervised (Splice+LOCO) | 0.930 (0.865–0.993) | 0.796 (0.610–0.946) | 0.932 / 0.788 | 0.920 / 0.770 | 0.477 / 0.180 | 0.167 / 0.242 | 0.345 / 0.274 | 19/71 flagged (73.2% unflagged); Nested 13/14 pos, 19/71 flagged |
| A. Full Benchmark (n=94) | M1 Track 1 3D+GNM | Supervised (3D+GNM only) | 0.770 (0.551–0.932) | 0.413 (0.171–0.735) | 0.762 / 0.386 | 0.762 / 0.384 | 0.852 / 0.390 | 0.528 / 0.366 | 0.798 / 0.579 | 58/71 flagged (18.3% unflagged); Nested 14/14 pos, 68/71 flagged |
| A. Full Benchmark (n=94) | Track 1 Weighted 3D Score | Unfitted 3D composite | 0.850 (0.738–0.936) | 0.449 (0.214–0.671) | 0.850 / 0.449 | fixed | 0.921 / 0.543 | 0.764 / 0.543 | 0.929 / 0.735 | 33/71 flagged (53.5% unflagged); Nested 14/14 pos, 33/71 flagged |
| A. Full Benchmark (n=94) | SpliceAI-2 Max (1D/2D) | Unfitted splicing model | 0.738 (0.532–0.925) | 0.502 (0.176–0.777) | 0.738 / 0.502 | fixed | n/a | n/a | n/a | 59/71 flagged (16.9% unflagged); Nested 12/14 pos, 53/71 flagged |
| A. Full Benchmark (n=94) | AlphaGenome AVI Phred | Unfitted published score | 0.979 (0.950–1.000) | 0.907 (0.740–1.000) | 0.979 / 0.907 | fixed | 0.935 / 0.722 | 0.833 / 0.732 | 0.929 / 0.896 | 8/71 flagged (88.7% unflagged); Nested 12/14 pos, 6/71 flagged |
| A. Full Benchmark (n=94) | 3 Consequence Indicators | Supervised null baseline | 0.874 (0.767–0.979) | 0.704 (0.506–0.916) | 0.893 / 0.740 | 0.890 / 0.725 | constant | constant | constant | 29/71 flagged (59.2% unflagged); Nested 14/14 pos, 29/71 flagged |
| B. Missense Reference | 10 Å Heavy-Atom Packing | Unfitted single 3D feature | missense-only | missense-only | missense-only | fixed | 0.954 (0.87–1.00) / 0.650 (0.42–1.00) | 0.861 / 0.650 | 0.929 / 0.735 | missense-only |
| B. Missense Reference | AF3 Mean pLDDT (15 models) | Unfitted single 3D feature | missense-only | missense-only | missense-only | fixed | 0.944 (0.86–1.00) / 0.706 (0.42–1.00) | 0.833 / 0.706 | 0.905 / 0.758 | missense-only |
| B. Missense Reference | AVI AlphaMissense Attribution | Unfitted published channel | missense-only | missense-only | missense-only | fixed | 0.968 (0.91–1.00) / 0.877 (0.72–1.00) | 0.917 / 0.886 | 0.952 / 0.911 | missense-only |

*Note: Panel A evaluates all 94 benchmark SNVs across 53 spatially disjoint clusters (14 P/LP across 8 positive clusters, 9 ClinVar B/LB, and 71 disjoint gnomAD v4.1 PASS homozygote controls; prevalence 0.149). Panel B evaluates MANE Select coding missense subsets across 8 genes (6 P/LP across 4 independent positive clusters vs 36 controls; prevalence 0.143), ordered cores at pLDDT ≥ 70 (6 vs 12; prevalence 0.333; paired cluster-bootstrap AVI AlphaMissense attribution minus 10 Å packing ΔROC +0.056, 95% CI −0.062 to +0.228), and 3 positive-bearing genes (BORCS5, BORCS8, and SNAPIN; 6 vs 14; prevalence 0.300). Inside ordered cores, refitted native M0 uses 7 non-constant features (dropping the 3 constant consequence and NMD indicators from the 10-feature full model); across all 5,040 balanced 5-fold ordered-core control assignments, refitted M0 achieved median ROC-AUC 0.472 (range 0.236–0.597; Supplemental Methods S9). Zero supervised models fit parameters on AlphaGenome outputs. Abbreviations: AF3, AlphaFold 3; AP, average precision; AVI, AlphaGenome Variant Impact; B/LB, benign or likely benign; Chr, chromosome; CI, confidence interval; CV, cross-validation; GNM, Gaussian network model; gnomAD, Genome Aggregation Database; Hom, homozygotes; LOCO, leave-one-codon-out; LOGO, Leave-One-Gene-Out; NMD, nonsense-mediated decay; OOF, out-of-fold; PASS, quality-filter passing; pLDDT, predicted local distance difference test; P/LP, pathogenic or likely pathogenic; ROC, receiver operating characteristic area under the curve; SNV, single-nucleotide variant.*

Class I required MANE missense, pLDDT ≥ 70, contacts ≥ 1.5 or packing ≥ 125, and calibrated AVI AlphaMissense attribution ≥ 0.35 (Tables S8, S13). We audited 19 published alleles (17 dual-assayed), including *BLOC1S1* p.Ala115Ser^56^ and *BORCS7* p.Gln83Ter (Table S15),^15^ and evaluated locked rules on nine external *BORCS7* alleles (Table S18, Supplemental Methods S6).^14^

## Results

### Patient-level MRI co-occurrence, clinical differentiation, and exploratory ontology delineation of the BORCopathies

To determine how often hypomyelination or delayed myelination and pontine or brainstem hypoplasia co-occur within the same individual, we audited every published BORCopathy patient (53 individuals in 38 families; Figure 1D, Tables S25–S25b). Seventeen early courses ended before postnatal MRI: 12 terminated fetuses across 11 pregnancies for fetal malformations and 5 spontaneous fetal, neonatal, or early-infant deaths. Thirty-two individuals underwent postnatal brain MRI, while four surviving individuals lacked reported or reviewed postnatal MRI. Across all 32 scans, hypomyelination or delayed myelination appeared in 27 (84.4%) and pontine or brainstem hypoplasia in 20 (62.5%). Both features co-occurred in the same patient in 17 of 32 scans overall (53.1%) and 17 of 22 (77.3%) across primary BORC-specific cohorts. Excluding four *BORCS7* scans lacking explicit pontine statements yielded 17 of 18 (94.4%).

**Figure 1.**
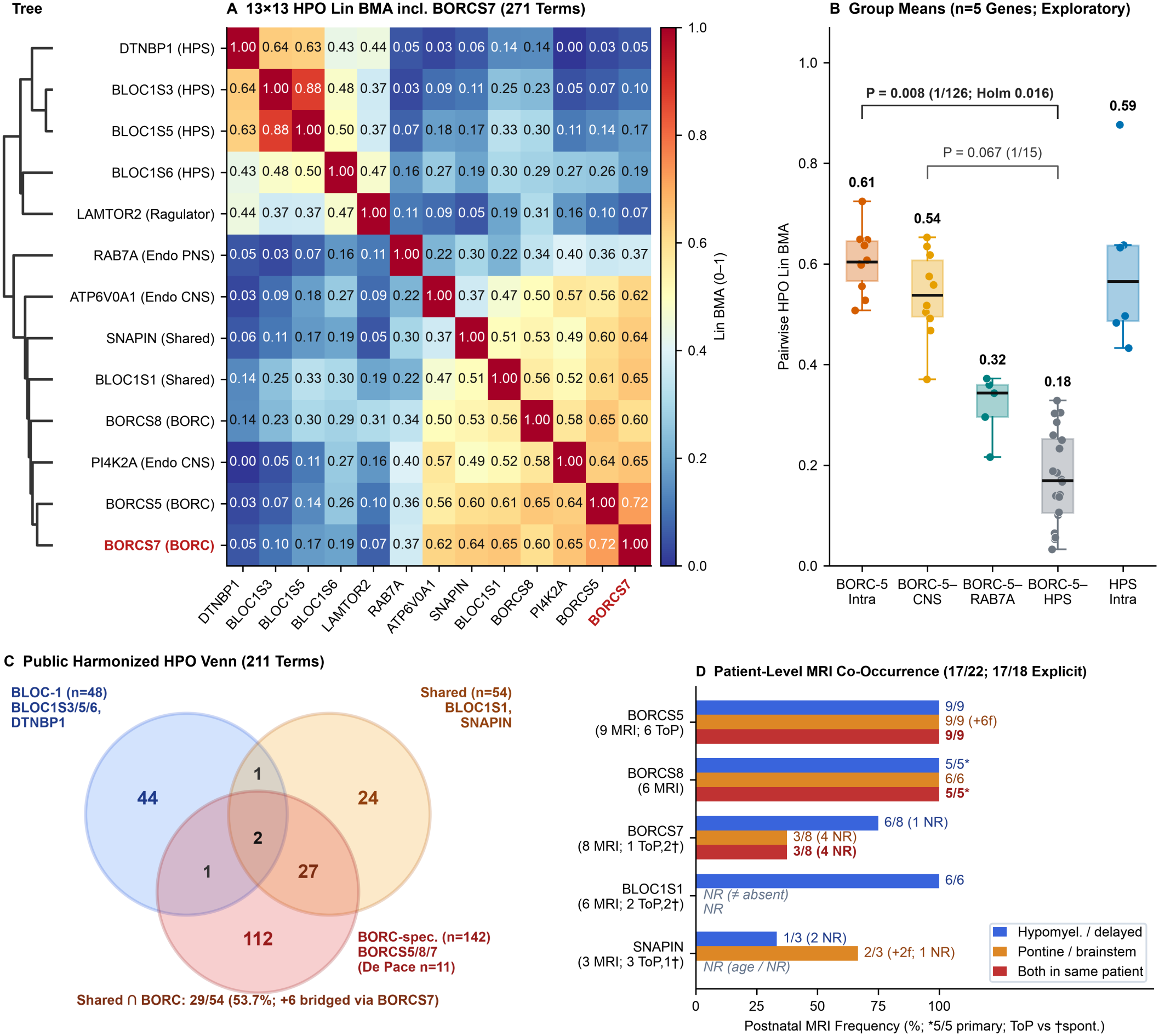
Expanded 13-gene Human Phenotype Ontology semantic clustering, harmonized Venn diagram, and patient-level BORC-5 neuroimaging co-occurrence. (A) Average-linkage dendrogram aligned row-for-row with the expanded 13 × 13 HPO Lin Best-Match-Average similarity matrix across 271 unique HP:0000118 terms incorporating public external *BORCS7* phenotypes (11 individuals, 57 terms; HPO release v2026-09-01; Table S9c). (B) Exploratory pairwise Lin similarity distributions and exact gene-label permutation contrasts across five BORC-5 neurodevelopmental genes versus four BLOC-1 HPS genes: BORC-5 intra-group versus BORC-5–HPS (1 of 126 assignments, one-sided exact P = 0.008; two-contrast Holm P = 0.016) and BORC-5–EndoMAP CNS (*ATP6V0A1*, *PI4K2A*) versus BORC-5–HPS (1 of 15 assignments, exact P = 0.067; Holm P = 0.067). (C) Three-set public harmonized HPO Venn diagram across 13 ontology roots (211 union terms; Table S19) comparing BLOC-1-specific (n = 48), Shared (n = 54), and BORC-specific subunits (n = 142), showing Shared-to-BORC overlap expanding to 29/54 (53.7%) via six newly bridged phenotypes. (D) Primary-source patient-level postnatal brain MRI frequencies across all five BORCopathy genes (32 postnatal MRIs among 53 individuals in 38 families; 12 terminated fetuses across 11 pregnancies [ToP] separated from 5 spontaneous fetal, neonatal, or early-infant deaths [†]; Tables S25–S25b). Bars depict hypomyelination or delayed myelination (blue), pontine or brainstem hypoplasia (amber; +6f and +2f denote additional fetal cases), and co-occurrence in the same individual (crimson; 17/22 [77.3%] across primary BORC-specific cohorts and 17/18 [94.4%] excluding four *BORCS7* scans with unreported pontine status). Asterisks mark the five primary De Pace et al. *BORCS8* scans;^5^ NR denotes unreported primary text fields distinct from confirmed absence, including co-occurrence status across all three *SNAPIN* scans. *Alt text:* Four-panel figure displaying a 13-by-13 HPO similarity heatmap with dendrogram at top left, exploratory group-mean boxplots at top right, a three-set harmonized HPO Venn diagram at bottom left, and grouped horizontal bars of patient-level BORC-5 postnatal MRI co-occurrence at bottom right.

Individual-level mappings in Table S25b clarify neuroimaging definitions, pregnancy terminations, and timing across genes (Figure 1D, Table S25). In *BORCS5*, all 9 neuroradiology-reviewed postnatal MRIs combined diffuse hypomyelination or markedly delayed myelination with a thin brainstem or small pons, while 6 protein-truncating variant pregnancies were terminated at 21–25 weeks with markedly thin brainstems.^6^ In *BORCS8*, all 5 primary De Pace et al. patients showed both supratentorial hypomyelination and mild pontine hypoplasia,^5^ whereas a sixth case lacked myelination reporting and fell outside the 22-scan primary denominator. In *BORCS7*, pregnancy FX:1 was terminated and two ended in spontaneous perinatal death, namely stillbirth FII:2 and day-3 death FII:1.^14^ Among 8 postnatal *BORCS7* MRIs, 6 showed hypomyelination or delayed myelination and 3 (FIV:1, FVI:1, and the Cirak index case) documented both myelination defects and pontine hypoplasia.^14,15^ Four *BORCS7* scans lacked explicit pontine statements and were coded unreported, whereas scan FI:1 was confirmed unremarkable, yielding 3/4 with both features explicitly documented.

Shared-subunit cohorts separate pregnancy terminations, spontaneous losses, and reporting gaps from confirmed absence (Tables S25–S25b). In *BLOC1S1*, two twin fetuses from one pregnancy carrying a contiguous 3.9-kb deletion were terminated at 20 weeks, and two infants died early without MRI.^8^ All 6 postnatal *BLOC1S1* MRIs showed profound hypomyelinating leukodystrophy with pontine dimensions unreported. In *SNAPIN*, three pregnancies were terminated at 18–23 weeks, two with brainstem dysgenesis, and one ended in spontaneous intrauterine demise at 26 weeks.^7^ Postnatal scans from live-born *SNAPIN* patients left co-occurrence unreported across all three cases: pontocerebellar hypoplasia at day 3 before cerebral myelination, delayed myelination at 8 years without pontine reporting, and bulbar hypoplasia with myelination unreported.

Against this patient-level baseline, exploratory HPO semantic clustering separated BORC-5 from four BLOC-1-specific HPS genes despite three shared subunits (Figure 1A–B, Tables S9 and S9c). In the expanded 13-gene matrix across 271 terms incorporating 57 author-mapped public *BORCS7* terms, *BORCS7* aligned closest to *BORCS5* at 0.725. Within-group BORC-5 similarity averaged 0.606 versus 0.175 against BLOC-1 HPS, with exploratory exact permutation P = 1/126 and Holm P = 0.016. Six-term equal-depth draws reached P ≤ 0.05 in 953/1,000 replicates, matching the frozen 12-gene baseline of 0.582 versus 0.191 (Table S9b). The 211-term harmonized Venn contrasted BLOC-1-specific, Shared, and BORC-specific sets of 48, 54, and 142 terms (Figure 1C, Table S19). Adding public *BORCS7* lifted Shared-to-BORC overlap from 23/54 to 29/54, or 53.7%, bridging six neurological phenotypes while exclusive BLOC-1-specific overlaps remained one term each.

Because small five-gene ontology comparisons are sensitive to curation provenance and annotation depth, we audited BORC-5 against 8,465 OMIM diseases spanning 4,973 genes and 3,460 neurological genes (Table S20). On the sole OMIM-indexed pair *BORCS8*–*SNAPIN*, manual curation shifted similarity from 0.377 raw OMIM to 0.512, a +0.135 curation offset; the uncurated three-gene mean was 0.417. Query term depth correlated with raw OMIM similarity at ρ = +0.751, shifting 20-term subsampled *BORCS7* to median rank 624.5. Controlling both provenance and depth within 45–75 terms, external *BORCS7* still ranked 4 of 578, or top 0.69%, against uncurated OMIM *BORCS8* and *SNAPIN* alone. It ranked 4/561 among depth-matched neurological genes, 1/578 adding Orphanet *BORCS5*, and 13 unstratified. In provenance-unadjusted five-fold retrieval, *BORCS7* (0.628, ahead of *PRUNE1* at 0.607) and *BORCS5* each ranked first among 4,972 genes (Supplemental Figure S1C).

Comparing BORC-5 against eight reference Mendelian complexes and physical interactors further positioned the disorder family clinically (Supplemental Figure S1A–B, Tables S20–S21). Curated BORC-5 cohesion averaged 0.587, ranking 6 of 9 complexes with zero exceedances in 3,000 depth-matched random draws. BORC-5 exceeded homotypic fusion and vacuole protein sorting (HOPS), vacuolar H⁺-ATPase (V-ATPase) CNS disorders, and axonal kinesins while trailing neuronal ceroid lipofuscinosis (NCL), HPS, and adaptor protein complex 4 (AP-4) deficiency. In the physical interactome, nine Order-1 HPS genes diverged immediately to 0.213, whereas 26 Order-1 non-HPS neurological interactors averaged 0.436, close to uncurated BORC at 0.417. External raw-OMIM similarity showed modest degree- and depth-adjusted decay across orders 1 to ≥4 for Spec-5 seeds at partial ρ = −0.079, P = 3.0 × 10⁻⁶. All-8 seeds showed weaker adjusted decay at ρ = −0.036, P = 0.036, with 4/6 graphs replicating in each seed set.

Exploratory full-universe Fisher tests across 19,095 HPO terms at IC ≥ 1.5 against 2,128 order 1–3 non-HPS neurological interactors and 3,458 OMIM neurological genes recovered the same two neuroimaging hallmarks (Supplemental Figure S1D, Table S22). Conservative BY-FDR retained cerebral hypomyelination at 4/5 versus 7/2,128 interactors and BY q = 0.0004, persisting in ≥35-term depth-matched controls at BY q = 0.0017 versus 830 interactors and 0.0028 versus 1,295 OMIM genes. Pontine hypoplasia survived full-universe BY-FDR at 4/5 versus 38/2,128 interactors (BY q = 0.047) and OMIM neurological genes (BY q = 0.046). At ≥35 terms, pontine hypoplasia stayed BH-FDR significant at q = 0.016 and 0.023, while BY q attenuated to 0.172 and 0.243. Curation granularity explains the child-term gap: 4/4 curated hypomyelinating BORC-5 genes map to HP:0006808 versus 13/78, or 16.7%, of raw OMIM HP:0003429 genes, and raw OMIM *BORCS8* carries HP:0003429 and HP:0012110 without HP:0006808. By contrast, T2 hypointense thalamus at 2/5 versus 1/2,128 (0.05%, BY q = 0.399), brain atrophy (BH q = 0.116), callosal agenesis (0.134), and cerebellar hypoplasia (0.541) did not survive correction.

### Human octamers match cryo-EM topology, six of seven crosslinks, and PTM partitioning

To link these neurological phenotypes to subunit mechanics, we modeled 15 wild-type human AlphaFold 3 octamers spanning 1,385 residues. The eight subunits formed two antiparallel four-helix bundles meeting at a central N-terminal junction (Figure 2A, Table 1).^20^ Bundle 1 paired BORCS5, BORCS7, SNAPIN, and BLOC1S2, whereas Bundle 2 paired BORCS6, BORCS8, BLOC1S1, and KXD1. Across 28 pairs, 4.5 Å contacts matched the 7.8 Å crosslink-informed AlphaFold-refined *C. elegans* PDB 9TQB model at Spearman ρ = 0.852 and exact 8! permutation P = 2.5 × 10⁻⁵ (Figure 2B, Table S1). Ordered-core Kirchhoff GNM cross-correlations matched PDB 9TQB at ρ = 0.737 and exact P = 0.014, confirming two-bundle subunit-pairing topology and coarse elastic coupling (Figure 2C, Supplemental Methods S2).

**Figure 2.**
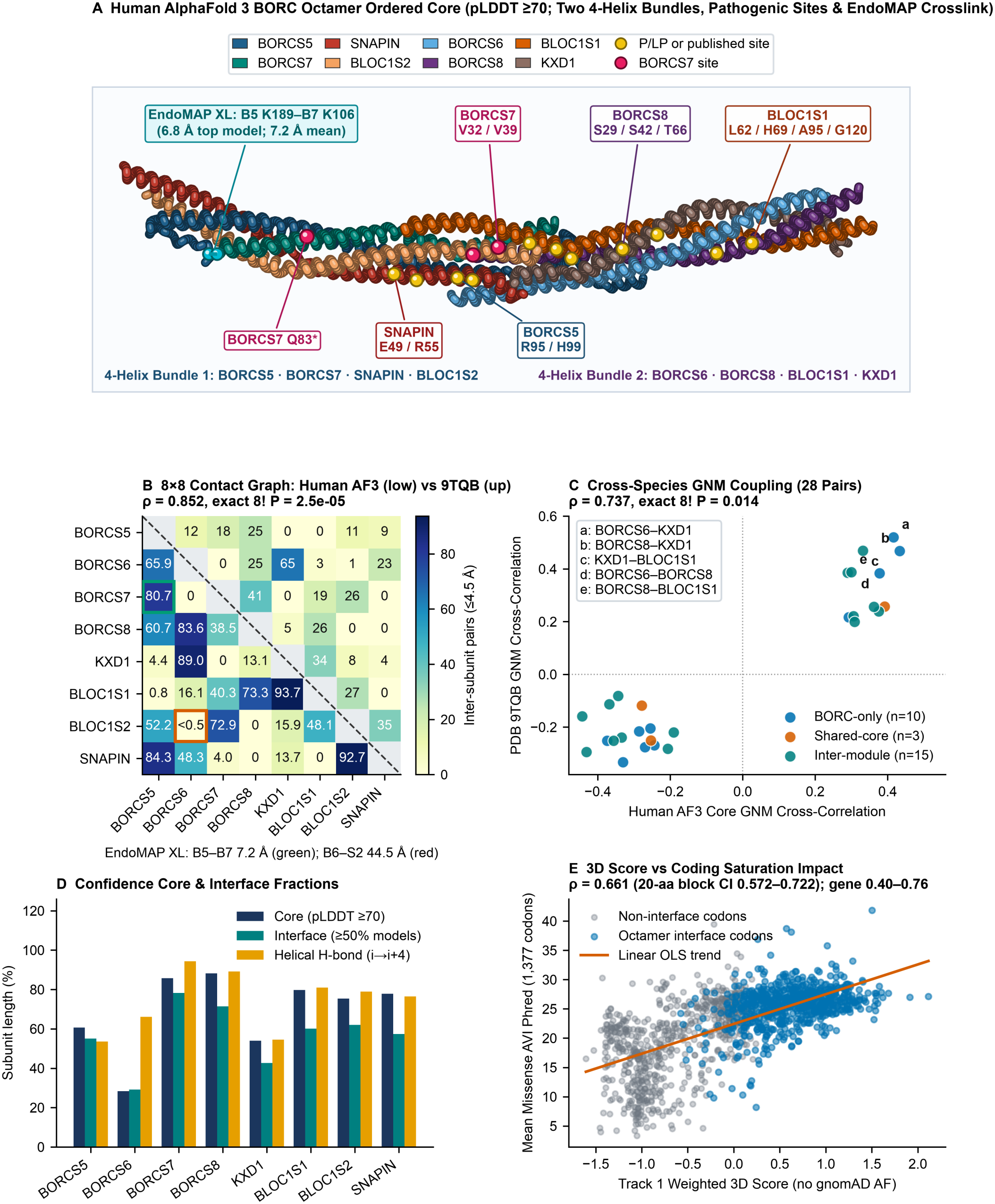
Human AlphaFold 3 BORC octamer 3D architecture, cryo-EM PDB 9TQB concordance, and coding saturation impact. (A) Depth-sorted 3D ribbon rendering of the top-ranked human AlphaFold 3 BORC octamer (pLDDT ≥ 70 ordered core plus BORCS5 Lys189), depicting the two antiparallel four-helix bundles (Bundle 1: BORCS5, BORCS7, SNAPIN, BLOC1S2; Bundle 2: BORCS6, BORCS8, BLOC1S1, KXD1), 11 gold published disease-associated missense spheres, magenta *BORCS7* variants (Val32, Val39, Gln83), and the cyan EndoMAP.v1 BORCS5 Lys189–BORCS7 Lys106 crosslink (6.8 Å in model 0; 7.2 Å 15-model mean). (B) Subunit-pair contact graph (8 × 8) comparing 4.5 Å inter-subunit residue pairs across 15 human AlphaFold 3 octamers (lower triangle, ensemble mean) against *C. elegans* PDB 9TQB (7.8 Å cryo-EM-fitted AlphaFold-refined model, upper triangle; Spearman ρ = 0.852, exact 8! permutation P = 2.5 × 10⁻⁵), framing concordant BORCS5 Lys189–BORCS7 Lys106 (7.2 Å, green) and discordant BORCS6 Lys224–BLOC1S2 Lys92 (44.5 Å, red; Table S14). (C) Cross-species Kirchhoff Gaussian Network Model (GNM) cross-correlations across 28 subunit pairs comparing human ordered cores (pLDDT ≥ 70) against PDB 9TQB (ρ = 0.737, exact 8! permutation P = 0.014). (D) High-confidence core (pLDDT ≥ 70), recurrent interface (≥ 50% of models), and helical hydrogen-bond fractions across the eight human BORC subunits. (E) Track 1 weighted 3D score (without gnomAD allele frequency) versus AlphaGenome mean in silico missense AVI Phred across 1,377 non-initiator sense codons (8,976 missense SNVs; pooled ρ = 0.661, 20-residue block-bootstrap 95% CI 0.572–0.722). *Alt text:* Five-panel figure displaying a 3D human BORC octamer ribbon model with two four-helix bundles and highlighted pathogenic variants, an 8-by-8 contact heatmap comparing human AlphaFold 3 and worm PDB 9TQB, an elastic-network correlation scatter plot, grouped bars of subunit confidence and interface fractions, and a scatter plot of Track 1 weighted 3D scores against missense AVI Phred across 1,377 codons.

Human crosslinking mass spectrometry corroborated this geometry across all 15 models (Table S14).^22^ Six of seven inter-subunit EndoMAP.v1 crosslinks fell below 30 Å Cα in every model, led by BORCS5 Lys189–BORCS7 Lys106 at 7.16 ± 0.53 Å (Figure 2A–B). The seventh link, BLOC1S2 Lys92–BORCS6 Lys224, averaged 44.5 Å in a flexible BORCS6 linker at pLDDT 63.0, alongside an extended intra-subunit BORCS6 Lys224–Lys119 link at 67.7 Å.

Confidence profiles separated compact helical cores from low-confidence segments across subunits (Figure 2D, Table 1). BORCS7 reached 78.3% interface occupancy and 94.3% helical hydrogen-bond occupancy, whereas intronless *BORCS6* placed 256 of 357 residues, or 71.7%, below pLDDT 70. Across 1,377 non-initiator sense codons, Track 1 weighted 3D score correlated with mean missense AVI Phred at pooled ρ = 0.661, block-bootstrap 95% confidence interval (CI) 0.572– 0.722 (Figure 2E, Table S10). Structural constraint correlated weakly with splicing attribution at ρ = 0.229.

Projecting 51 cataloged PTM sites onto the 15 octamers separated low-confidence phosphosites from core-localized ubiquitination-annotated lysines (Supplemental Figure S2, Table S12). Phosphosites occupied segments below pLDDT 70 at 22 of 28 sites, or 78.6%, versus 2 of 18 tryptic di-Gly lysines at 11.1% and Fisher P = 1.0 × 10⁻⁵. This enrichment persisted against unannotated Ser, Thr, and Tyr residues under subunit-by-residue stratification at exact P = 4.7 × 10⁻⁴, whereas ubiquitination-annotated lysines matched unannotated BORC lysines at 88.9% versus 81.2% (Fisher P = 0.713). Rigid assembly buried hydroxyl oxygen Oγ of SNAPIN Ser50 from 19.1 to 0.0 Å² in every model, adjacent to *SNAPIN* p.Glu49Asp and S50A/S50E assembly sites (Supplemental Note 1).^20^

### Developmental expression, protein stoichiometry, cross-species models, NMD geometry, and brain splicing

Mining 524 BrainSpan developmental human brain samples from 8 post-conception weeks to 40 years confirmed that all eight BORC subunits are expressed prenatally (Figure 3A, Table S23). *SNAPIN* peaked during late gestation at 18.7 reads per kilobase per million mapped reads (RPKM), with a prenatal-to-postnatal median ratio of 1.04, aligning with prenatal-lethal *SNAPIN* disease. By contrast, *BORCS5* increased 54% from prenatal to postnatal brain (2.7 to 4.2 RPKM), alongside postnatal rises in *BORCS7* (7.1 to 8.9 RPKM, infancy peak 12.5) and *BORCS8* (4.1 to 4.8 RPKM).

**Figure 3.**
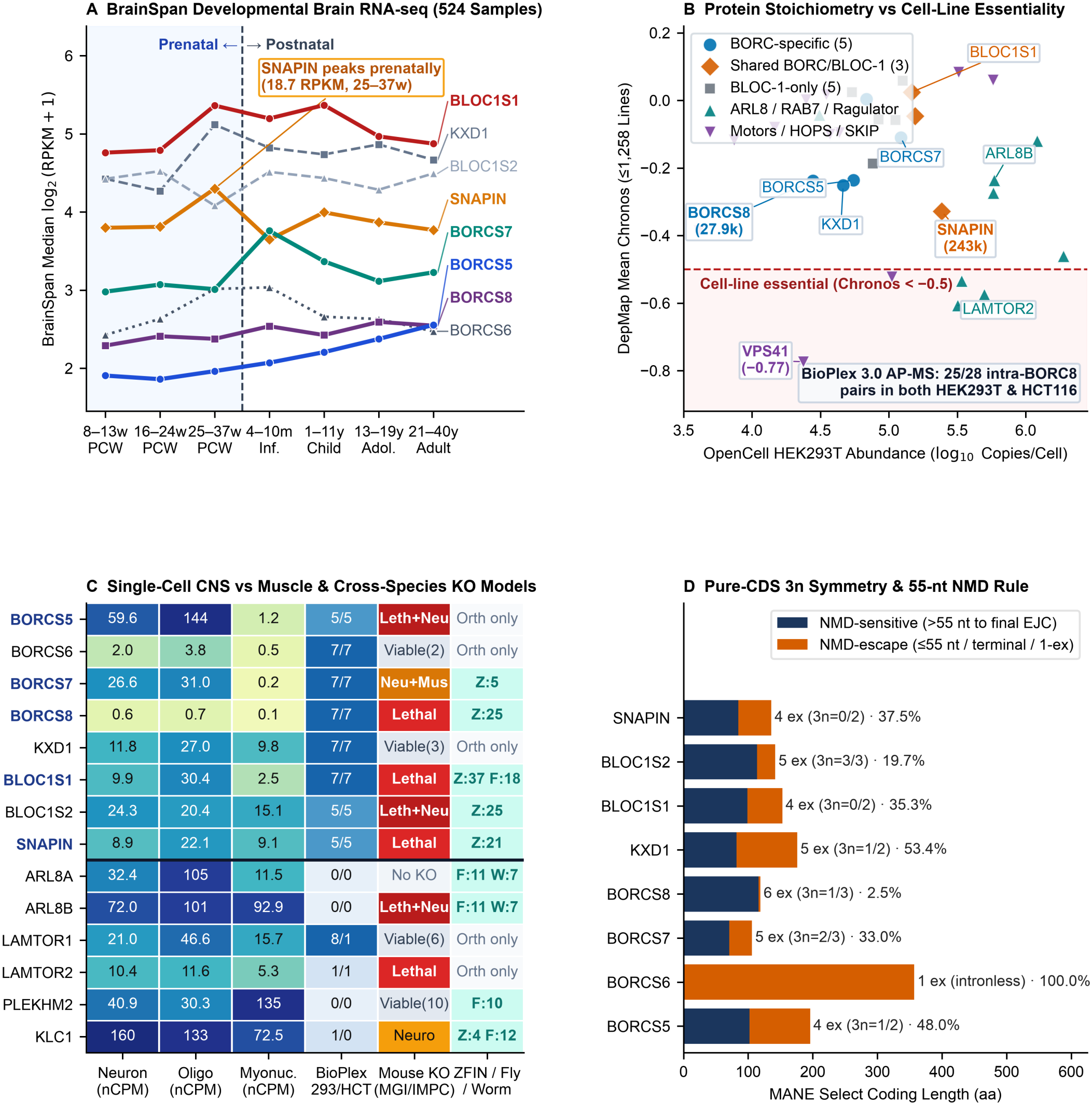
Developmental human brain expression, protein stoichiometry, cell-line versus organismal lethality, and NMD geometry. (A) BrainSpan developmental human brain RNA-seq stage medians (log2(RPKM + 1)) across 524 samples from 8 post-conception weeks (PCW) to 40 years for all eight BORC subunits (solid lines for BORC-5 disease genes, dashed/dotted for candidate subunits), marking prenatal *SNAPIN* peaking (18.7 RPKM at 25–37 PCW) versus postnatal rises in *BORCS5*, *BORCS7*, and *BORCS8* (Table S23). (B) OpenCell HEK293T absolute protein copy number (log10 molecules per cell) versus DepMap mean CRISPR Chronos gene effect across up to 1,258 cancer cell lines (1,257 for *BORCS8*) across the BORC network, contrasting stoichiometry-limiting BORCS8 (27,936 copies) against SNAPIN (243,189) and showing mild cancer-cell depletion across all eight BORC subunits relative to essential *VPS41* (−0.77) and *LAMTOR2* (−0.61), alongside BioPlex 3.0 AP-MS recovery of 25/28 intra-BORC pairs (including all seven BORCS8 interactions via UniProt Q96FH0) in both HEK293T and HCT116 cells. (C) Multi-omics matrix across the eight BORC subunits and six direct effectors (*ARL8A*, *ARL8B*, *LAMTOR1*, *LAMTOR2*, *PLEKHM2*, *KLC1*) uniting HPA v25.1 single-nuclei excitatory neuron, oligodendrocyte, and skeletal myonuclei counts (nCPM), BioPlex 3.0 HEK293T/HCT116 intra-BORC partner counts, Mouse Genome Informatics (MGI) and International Mouse Phenotyping Consortium (IMPC) mouse phenotypes (860 allele-level records across 183 genotypes), and Alliance of Genome Resources zebrafish (Z), fly (F), and worm (W) total phenotype annotation counts (Tables S23–S24). (D) Canonical MANE Select coding length partitioned by the 55-nt final exon-junction NMD rule alongside internal pure coding-sequence (CDS) 3n exon fractions (intronless *BORCS6* lacks a downstream exon-junction complex). *Alt text:* Four-panel multi-omics figure displaying BrainSpan developmental brain trajectories from prenatal to adult stages at top left, a scatter plot of OpenCell protein copy number versus DepMap CRISPR Chronos at top right, a 14-gene single-cell and cross-species animal-model matrix at bottom left, and horizontal stacked bars of NMD-sensitive and NMD-escape coding lengths at bottom right.

Mass-spectrometry proteomics and CRISPR screens revealed subunit stoichiometry bottlenecks and an organismal essentiality contrast (Figure 3B–C, Tables S23–S24). In OpenCell HEK293T data, BORCS8 was stoichiometry-limiting at 27,936 copies per cell, 8.7-fold below SNAPIN (243,189) and 4.4-fold below BORCS7 (122,538). BioPlex 3.0 AP-MS recovered 25 of 28 intra-BORC subunit pairs identically in both HEK293T and HCT116 cells (502 network edges), including all seven partners of BORCS8 (UniProt Q96FH0, legacy symbol *LOC729991*). Across 1,257–1,258 DepMap cancer cell lines, all eight BORC subunits showed mild Chronos depletion (−0.33 to +0.02), contrasting sharply with essential *VPS41* (−0.77) and *LAMTOR2* (−0.61). In 860 allele-level mouse phenotype records across 183 genotypes, however, five BORC subunits caused prenatal, perinatal, or preweaning lethality (*Borcs5*, *Borcs8*, *Bloc1s1*, *Bloc1s2*, *Snapin*) and *Borcs7* caused motor axonopathy. Alliance orthologs spanned all eight subunits across mouse, zebrafish, worm, and fly, with zebrafish brain defects in *borcs8* (25 total annotations), cerebellar hypoplasia in *snapin* (21), and pigmentation defects in *bloc1s1* (37; Table S24).

Single-cell CNS specialization, adult GTEx abundance, and exon geometry further differentiated the eight subunits (Figure 3C–D, Tables 1, S2–S3, and S23). In HPA v25.1 single-nuclei atlases, *BORCS5* reached 59.6 normalized counts per million (nCPM) in excitatory neurons and 144.1 in oligodendrocytes versus 1.2 in skeletal myonuclei. Likewise, *BORCS7* reached 26.6 and 31.0 nCPM in CNS lineages versus 0.2 in myonuclei. Adult GTEx v10 CNS expression spanned 15-fold in transcripts per million (TPM), from 59.8 in *BLOC1S1* to 4.0 in *BORCS5*, and gnomAD LOEUF spanned 0.87 in *KXD1* to 1.66 in *BORCS7* (Table 1). Exon geometry separated subunits: *BLOC1S2* carried only 3n internal exons, *BORCS8* placed 97.5% of coding bases in the NMD-sensitive zone, and intronless *BORCS6* lacked exon-junction complexes. Direct translation placed *BORCS8* c.71_75dup in the NMD-sensitive zone at codon 76, 182 nt upstream of Exon 5/6, whereas all three *BORCS5* indels fell in the NMD-escape zone (Table S4).

SpliceAI-2 scored 322 SNVs, flagging 19 in 1D and 19 in 2D at cutoff 0.20 with 17 shared (Figure 4A, Table S7). Direct 1-Mb AlphaGenome 2 splice-site deltas separated all three germline canonical splice alleles at 0.87–0.95 from nonsense and missense alleles at or below 0.07 (Figure 4B, Table S6). Exact MANE brain junction matching across 15 candidates captured canonical drops of 99.1% for *BORCS5* c.202+1G>A, 97.1% for *BORCS8* c.150+1G>T, and 99.9% for *SNAPIN* c.144-1G>A (Figure 4C, Table S6b). In *BORCS8* c.150+1G>T, exact matching separated canonical loss from a 1-bp shifted cryptic donor rising from 0.041 to 0.854. *SNAPIN* c.144-1G>A matched fibroblast exon-2 skipping,^7^ p.Glu49Asp preserved splicing at −2.4%, and p.Arg55Trp predicted altered junction usage (−15.4% canonical with +1,362% relative skipping over low baseline), motivating RNA testing (Table S6b).^7^

**Figure 4.**
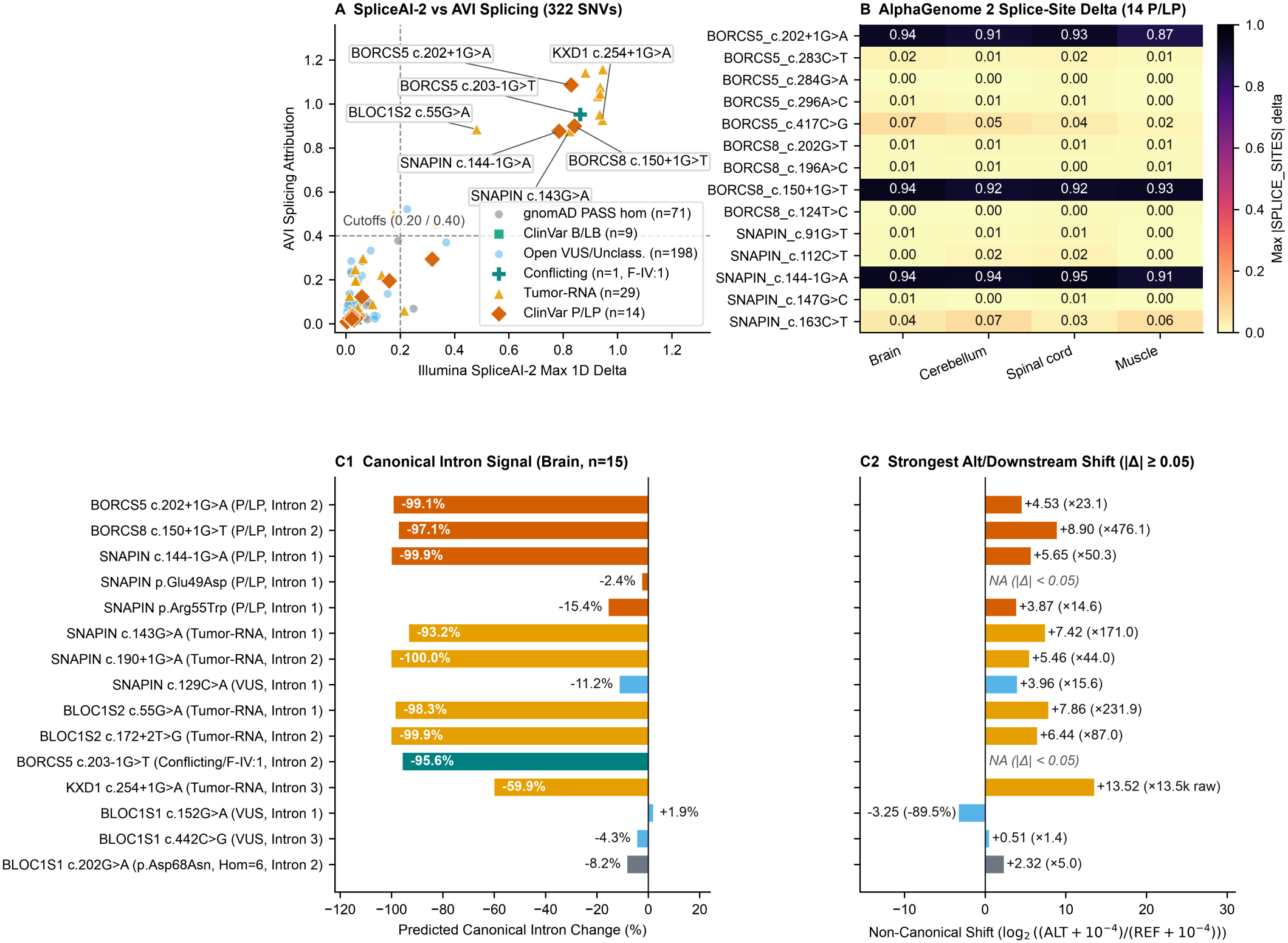
Illumina SpliceAI-2 and direct 1-Mb AlphaGenome 2 splicing predictions across 322 public SNVs. (A) Unconditional Illumina SpliceAI-2 maximum 1D delta versus AVI splicing attribution across all 322 public SNVs, labeling canonical, conflicting (individual F-IV:1 from the *BORCS5* clinical cohort), and exonic splice candidates. (B) Four-tissue AlphaGenome 2 v2.0.0 splice-site delta across all 14 germline ClinVar P/LP SNVs in brain, cerebellum, spinal cord, and skeletal muscle. (C1–C2) Exact MANE intron-coordinate brain junction predictions showing canonical intron percent changes (C1) and signed log2((ALT + 10⁻⁴)/(REF + 10⁻⁴)) strongest alternative or downstream junction shifts (C2) across 15 selected germline, unresolved (including *BLOC1S1* c.442C>G), and tumor-RNA splice candidates, with NA where no non-canonical junction exceeded |Δ| ≥ 0.05 (Tables S6b and S13, Supplemental Methods S3). *Alt text:* Multi-panel figure displaying a scatter plot of SpliceAI-2 1D versus AVI splicing attribution for 322 SNVs, a four-tissue heatmap of AlphaGenome 2 splice-site scores for 14 P/LP variants, and paired horizontal bar plots of predicted canonical intron decreases and alternative or downstream junction shifts across 15 selected splice candidates.

Among unresolved alleles, conflicting *BORCS5* c.203-1G>T, homozygous in individual F-IV:1,^6^ lowered canonical intron 2 by 95.6% (Tables S6b and S13). Missense and splice-flagged VUS *SNAPIN* c.129C>A (p.His43Gln) reduced intron 1 by 11.2% with cryptic donor activation (Table S6b). Although VUS *BLOC1S1* c.152G>A (p.Arg51Lys) crossed unsigned SpliceAI-2 2D at 0.278, brain modeling predicted lower exon-2 skipping at −89.5% with intact canonical introns. Terminal-exon VUS *BLOC1S1* c.442C>G (p.Leu148Val) predicted a −4.3% intron-3 drop plus gains of +30.3% to +42.1% at three downstream *RDH5* junctions, two shared with *BLOC1S1-RDH5* (Tables S6b and S13). Because top-ten AlphaGenome 2 brain junctions omitted both the SpliceAI-2 2D pair (chr12:55719589–55721688) and bridging junction chr12:55719223–55721688, reverse-transcription PCR (RT-PCR) across all three transcripts is warranted.

Tumor-RNA records showed matching canonical losses and cryptic donors in *SNAPIN* c.143G>A at −93.2% and *BLOC1S2* c.55G>A at −98.3% (Tables S6b and S13). Canonical donor losses aligned with *BLOC1S2* c.172+2T>G at −99.9% and *KXD1* c.254+1G>A at −59.9% (Figure 4C, Table S6b).

### Neighbor-masked predicted CNS chromatin and saturation compress non-coding loci

Within ±50 kb of BORC loci, UCSC ENCODE listed 660 cCREs with populated Z-scores (Table S16). Seven AlphaGenome 2 predicted CNS tracks classified 563/660, or 85.3%, as open at the 95th percentile versus 48.0% in width-matched nulls, a 1.78-fold enrichment (Supplemental Figure S3A–B). Active H3K27ac or H3K4me3 marks captured 326 elements at 49.4% versus 6.8% null, 7.31-fold, while 96 cCREs overlapped GTEx brain *cis*-expression quantitative trait loci (*cis*-eQTLs; Table S16).

AlphaGenome Atlas saturation scanned 364,031 bp, or 1,092,093 substitutions, spanning 173,647 bp of gene bodies, 16,000 bp of promoters, flanks, and 660 cCREs (Supplemental Figure S3C). Masking 55,340 bp of neighboring GENCODE v46 exons ±10 bp and extragenic splicing removed adjacent-gene spillover (Table S17). None of the 32 distal or promoter hotspots is splicing-led or exceeds the 0.30 extragenic splicing filter, whereas 23 of 32 retain sub-threshold residual splicing attributions up to 0.292. Excluding 98 elements with zero qualifying non-coding bases, 92 open and 6 closed, left 471 open and 91 closed cCREs. Internal AlphaGenome model-to-model concordance placed open above closed cCREs, with median 9.96% versus 6.45% qualifying non-coding bases per cCRE at AVI Phred ≥ 15.0 (Mann-Whitney P = 2.44 × 10⁻³). All-scanned-bases sensitivity agreed at 15.58% versus 7.85%, P = 2.58 × 10⁻⁴, base odds ratio 3.57.

Inside deep introns, cCRE bases reached 16.7% high-impact density versus 2.8% outside cCREs. Deep-intronic scanning separated 1,498 cryptic-splicing from 13,328 regulatory substitutions, led by *BLOC1S1* chr12:55717895:G>T at AVI 34.3, *BORCS5* chr12:12398578:G>T at 31.8, and *BORCS7* chr10:102856842:C>T at 30.9 (Table S17). Intersecting predicted CNS-open chromatin with masked AVI compressed the 973,730-bp territory to 13,334 bp, or 1.37%, at Phred ≥ 15 and 4,439 bp, 0.46%, at Phred ≥ 20 (Supplemental Figure S3D). All wild-type layers, BED12 split-codon PTM exons including 3-nt *BORCS8* Ser109 across Exons 4 and 5, and 54,598 retained non-coding AVI ≥ 15 SNVs reside in an 18-track UCSC Track Hub.

### Benchmarking separates ordered-core localization from allele-specific missense ranking

Across 53 disjoint clusters with 14 P/LP alleles, including seven zero-star entries, and 80 controls at prevalence 0.149, three consequence indicators reached ROC-AUC 0.874 and AP 0.704 (Table 2). Controls comprised only missense, synonymous, and non-coding alleles, explaining this baseline. Adding four structural descriptors to genomic-only M0 shifted 5-fold ROC-AUC from 0.930 to 0.961, Δ +0.030 with 95% CI −0.024 to +0.093 (Figure 5A–B1, Table 2). Average precision moved from 0.796 to 0.778, whereas unfitted AVI Phred reached 0.979 and 0.907 (Figure 5B1–C). Pooled LOGO at 0.955, disjoint-chromosome CV at 0.954, and benchmark-excluded LOCO at 0.962 confirmed stable full-cohort performance (Table 2, Supplemental Methods S4).

**Figure 5.**
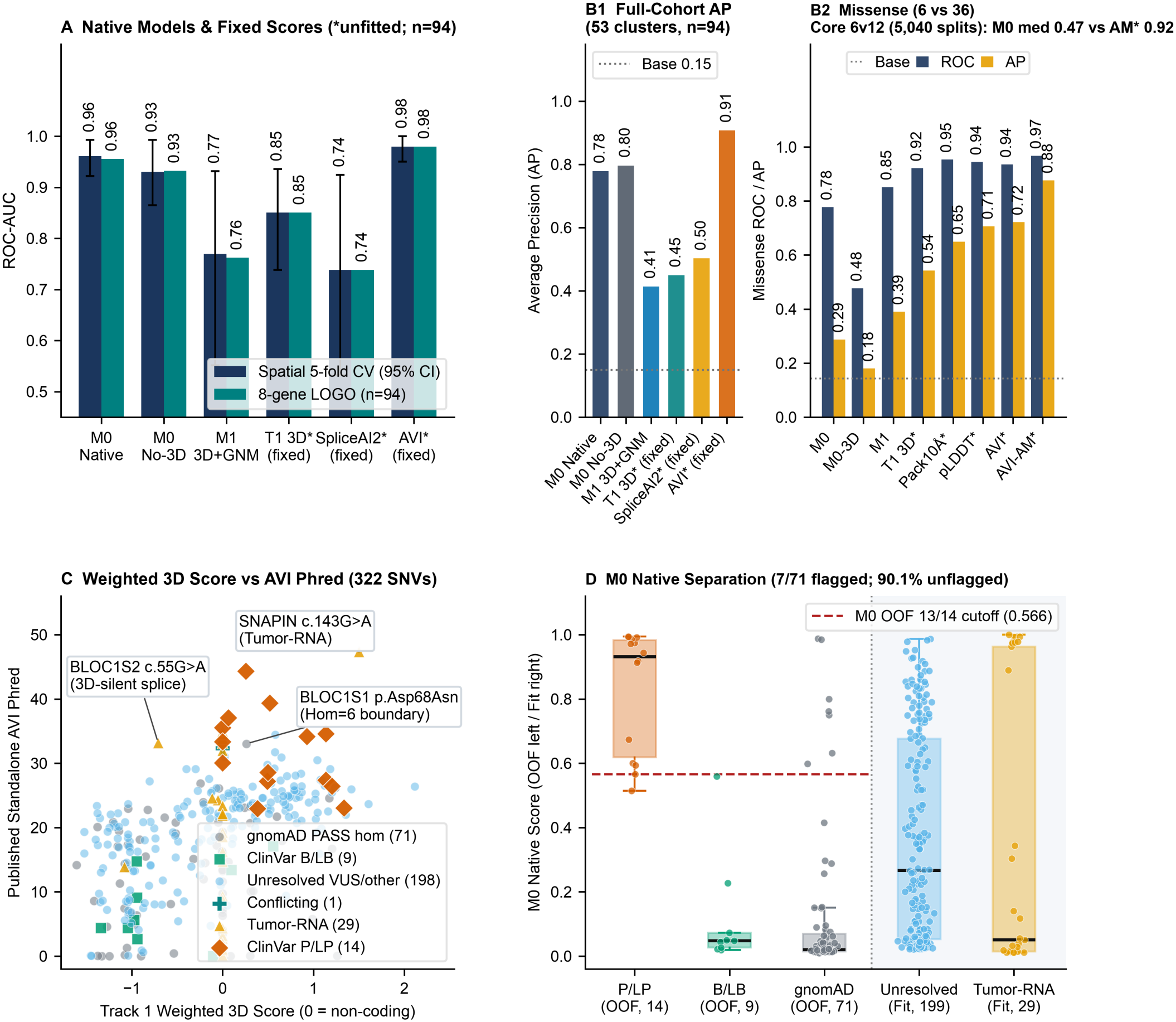
Native-model ablation benchmark, ordered-core sensitivity, unfitted missense baselines, and operating-point specificity. (A) Spatially disjoint 5-fold cross-validation (53 variant clusters, 8 positive clusters, component-clustered 95% bootstrap CIs on fixed out-of-fold scores) and pooled 8-gene Leave-One-Gene-Out ROC-AUC (n = 94) across three supervised native models and three unfitted fixed scores marked by asterisks (including standalone AVI Phred at 0.979). (B1–B2) Full-cohort average precision (B1, baseline 0.149) and MANE Select coding missense ROC-AUC and average precision across eight genes (B2, 6 P/LP vs 36 controls; baseline 0.143), contrasting refitted native models (M0 0.778 / 0.288; ordered-core pLDDT ≥ 70 M0 0.375 / 0.300 and median 0.472 across all 5,040 balanced 5-fold control assignments) with unfitted fixed comparators led by AVI AlphaMissense attribution (0.968 / 0.877; ordered core 0.917 / 0.886) and 10 Å packing (0.954 / 0.650). (C) Track 1 weighted 3D score versus standalone AVI Phred across all 322 public SNVs labeling low-3D splice candidate *BLOC1S2* c.55G>A, *SNAPIN* c.143G>A, and flagged control *BLOC1S1* p.Asp68Asn (6 homozygotes). (D) Native M0 out-of-fold score distributions on benchmark cohorts (left, showing the pooled 13/14 threshold 0.566: 7/71 [9.9%] flagged, zero synonymous, 64/71 [90.1%] unflagged) alongside full-fit native M0 scores on unresolved clinical SNVs (n = 199) and tumor-RNA records (n = 29; right). *Alt text:* Four-panel benchmark figure comparing spatially disjoint CV and LOGO ROC-AUC across three native models and three unfitted fixed scores, full-cohort average precision and coding-missense ROC and average precision bar charts noting the 5,040-split ordered-core median, a scatter plot of weighted 3D scores versus AVI Phred across 322 SNVs, and cohort boxplots of native M0 scores.

Restricting evaluation to MANE coding missense variants across 6 P/LP alleles in 4 independent clusters and 36 controls separated unfitted single features from refitted models (Figure 5B2, Table 2). Across eight genes, unfitted AVI AlphaMissense attribution ranked first at ROC-AUC 0.968 and AP 0.877. It outperformed 10 Å packing at 0.954 / 0.650, pLDDT at 0.944 / 0.706, and overall AVI at 0.935 / 0.722. Refitted seven-feature M0 trailed at 0.778 / 0.288.

Because 24 of 36 missense controls lie below pLDDT 70 while all six positives reach at least 91.3, ordered-core testing across 6 positives (4 clusters) and 12 controls exposed overfitting. Inside ordered cores, refitted seven-feature M0 collapsed to ROC-AUC 0.375 and AP 0.300, while genomic-only M0 fell to 0.167 / 0.242. Across all 5,040 balanced 5-fold control-cluster assignments, refitted M0 achieved median ROC-AUC 0.472, range 0.236–0.597, with 62.8% below 0.50 (2,520 four-fold splits median 0.472; Supplemental Methods S9). Unfitted AVI AlphaMissense attribution reached 0.917 / 0.886 versus 10 Å packing at 0.861 / 0.650 (paired cluster-bootstrap ΔROC +0.056, 95% CI −0.062 to +0.228). It also led the three-positive-gene subset of 6 positives and 14 controls at 0.952 / 0.911 (Table 2). Germline prioritization therefore applies class-matched unfitted predictors in place of full-fit M0.

Allele-exact gnomAD v4.1 PASS joins observed 271 of 322 SNVs and found 13 ClinVar alleles with PASS homozygotes: 10 coding or splice-region overlaps plus 3 untranslated-region (UTR) or intronic tumor-RNA alleles (Table S7). Likely pathogenic *SNAPIN* p.Glu49Asp carries one PASS homozygote at allele frequency (AF) 0.000105,^7^ matching 36 of 71 single-homozygote controls and Class I VUS *BLOC1S1* p.Ile136Thr. Tumor-RNA *BORCS5* c.-289C>T carries 211,360 homozygotes. At pooled 13/14 cutoff 0.566, native M0 flagged 7 of 71 controls, 9.9%, with zero synonymous or B/LB hits (Figure 5D, Table 2). Genomic-only M0 flagged 19/71 and AVI flagged 8/71 at McNemar P = 1.000; nested cutoffs caught 13/14 positives at 7/71 for M0 versus 12/14 at 6/71 for AVI. Flagged control *BLOC1S1* c.202G>A (p.Asp68Asn, 6 homozygotes, AVI 33.0) predicted a −8.2% intron-2 shift and +397.8% exon-2 skipping over low baseline skipping (Figure 5C, Tables S6b and S13).

### Bidirectional functional endpoint discordance, assay routing, and germline nominations

Auditing 17 of 19 cataloged published BORC-5 alleles tested across both subunit assembly and cellular or in vivo rescue established the primary biological finding guiding laboratory testing (Figure 6A, Table S15). Restricting analysis to 10 directly comparable pathogenic missense alleles tested by mammalian cellular co-immunoprecipitation and lysosome-dispersal rescue yielded bidirectional discordance in five of 10 alleles, or 50.0%. Four alleles (*BLOC1S1* p.His69Pro, p.Ala95Asp, and p.Gly120Glu; *BORCS5* p.Arg95Gln) preserved wild-type HEK293T co-immunoprecipitation while abolishing or partially impairing HeLa lysosome dispersal.^6,8^ Conversely, *BLOC1S1* p.Leu62Pro impaired HEK293T subunit co-immunoprecipitation while preserving HeLa peripheral lysosome dispersal.^8^ Including *SNAPIN* p.Arg55Trp, which preserved recombinant octamer assembly while showing partial loss of function in zebrafish rescue, yielded bidirectional discordance in six of 11 alleles, or 54.5%.^7,20^

**Figure 6.**
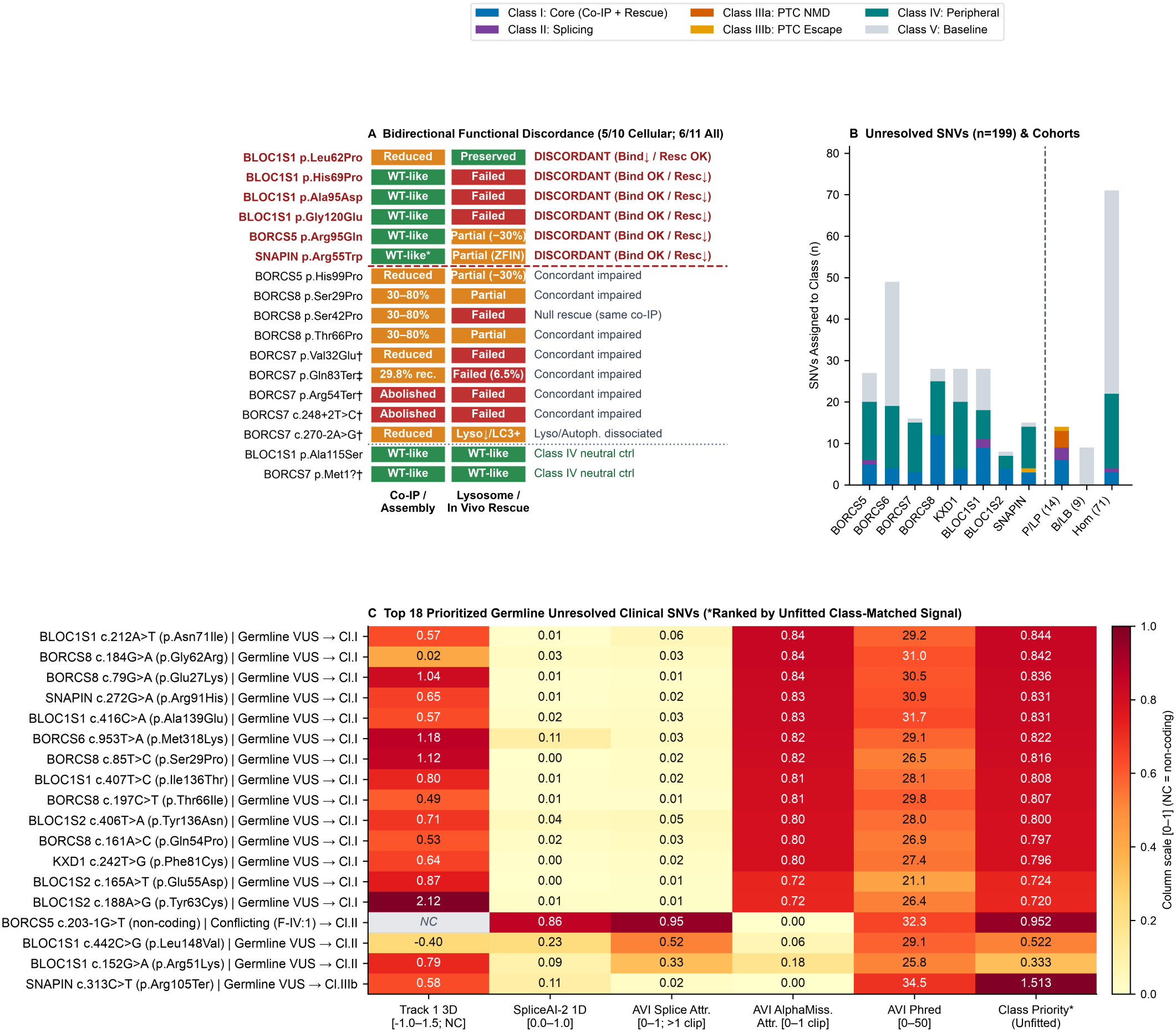
Bidirectional functional endpoint discordance across published BORC alleles, five-class assay nominations, and top 18 prioritized germline SNVs. (A) Endpoint-by-endpoint functional matrix across all 17 published BORC-5 alleles assayed for both subunit co-immunoprecipitation (co-IP) or octamer assembly (left column) and cellular lysosome-dispersal or in vivo zebrafish rescue (right column; Table S15). Green, amber, and crimson tiles denote preserved wild-type, partial or reduced, and failed or abolished activity. All six bidirectionally discordant pathogenic missense alleles sit above the dashed red divider: 5 of 10 (50.0%) directly comparable pathogenic missense alleles assayed in mammalian cells (four preserving HEK293T co-IP despite impaired HeLa dispersal; *BLOC1S1* p.Leu62Pro impairing HEK293T co-IP despite preserved HeLa dispersal), plus *SNAPIN* p.Arg55Trp (asterisk: recombinant octamer assembly in de Araujo et al.^20^ with partial zebrafish rescue in Yousaf et al.;^7^ combined 6 of 11, 54.5%). Five concordantly impaired pathogenic missense alleles, four truncating or splice alleles, and two Class IV assay-neutral alleles sit below the red divider. Symbols: dagger denotes out-of-sample De Pace et al. *BORCS7* alleles;^14^ double dagger denotes index-family *BORCS7* p.Gln83Ter.^15^ (B) Gene-stratified five-class mechanistic assay nominations across all 199 unresolved clinical SNVs (44 Class I, 3 Class II, 1 Class IIIb, 90 Class IV, 61 Class V) paired with germline P/LP (n = 14), B/LB (n = 9; 0% Class I), and gnomAD PASS homozygote (n = 71) reference cohorts to the right of the dashed divider. (C) Multi-metric profile of the top 18 unresolved germline clinical SNVs (14 Class I, 3 Class II, 1 Class IIIb; zero tumor-RNA mixing) ranked within classes by unfitted class-matched predictors (AVI AlphaMissense attribution for Class I, maximum SpliceAI-2 or AVI splicing for Class II, AVI termination for Class IIIb), with non-coding (NC) variants masked in neutral gray for Track 1 weighted 3D score (Table S13). *Alt text:* Three-panel figure showing a 17-allele color-coded functional discordance matrix contrasting co-immunoprecipitation against lysosome dispersal at top left, stacked five-class assay counts across eight genes and benchmark cohorts at top right, and an 18-by-6 table of top germline clinical alleles ranked by unfitted class-matched predictors at bottom.

In addition, *BORCS8* p.Ser42Pro abolished HeLa dispersal rescue despite sharing the 30–80% residual wild-type HEK293T binding of hypomorphic p.Ser29Pro and p.Thr66Pro.^5^ By contrast, assay-neutral alleles *BLOC1S1* p.Ala115Ser and *BORCS7* p.Met1? matched wild type on both endpoints.^14,56^ Relying on subunit co-immunoprecipitation alone would therefore miss four of 10 pathogenic missense variants assayed in mammalian cells (five of 11 across all models).

To translate this paired-endpoint principle into wet-lab selection, every variant follows five deterministic mechanistic classes (Supplemental Methods S4).

- **Class I (Assembly and rescue):** MANE missense alleles with pLDDT ≥ 70, contacts ≥ 1.5 or packing ≥ 125, and in-sample-calibrated AVI AlphaMissense attribution ≥ 0.35; routed to abundance, co-immunoprecipitation, and lysosome rescue.
- **Class II (Pre-mRNA splicing):** SpliceAI-2 1D or 2D ≥ 0.20 or AVI splicing attribution ≥ 0.40, overriding Class I at ≥ 0.65; nominated for minigene or patient RT-PCR and junction RNA-seq.
- **Class IIIa and IIIb (Premature termination):** Nonsense or termination attribution ≥ 0.50 split by the 55-nt NMD rule; routed to NMD depletion in IIIa or proteasome-inhibitor MG132 turnover, assembly, and rescue in IIIb.
- **Class IV (Peripheral expression or stability):** Remaining alleles with AVI Phred ≥ 18.0, regulatory attribution ≥ 0.15, or ordered missense hinge gradient Z ≥ 1.0; nominated for steady-state abundance or localization screens.
- **Class V (Low-signal baseline):** Remaining alleles below all thresholds; deprioritized for first-line assays.

Calibrating the Class I attribution cutoff at 0.35, immediately below the lowest benchmark missense positive (*SNAPIN* p.Glu49Asp at 0.355), tightened eight-subunit BORC coding missense breadth from 42.7% to 37.2%, or 3,336 of 8,976 substitutions. In *BLOC1S1*, Class I covered 504 of 998 substitutions, or 50.5%, giving a 6.5% random four-of-four draw rate. In-sample, this threshold excluded all 9 of 9 ClinVar B/LB controls from Class I, moving *BORCS7* p.Thr26Asn to Class V, removed 18 conservative VUS, and retained all six missense positives.

Across 199 unresolved clinical SNVs, substitution-aware rules nominated 44 SNVs, or 22.1%, for Class I paired assays (Figure 6B, Table S8). These comprised 43 VUS plus one unclassified entry: 32 in BORC-5, spanning 29 in four earlier BORC-5 genes plus 3 in *BORCS7*, and 12 in candidate subunits *BORCS6*, *KXD1*, and *BLOC1S2*. All 44 meet packing ≥ 125, while 9 carry fewer than 1.5 inter-chain contacts. Class II nominated 3 alleles, namely *BORCS5* c.203-1G>T, *BLOC1S1* c.442C>G, and *BLOC1S1* c.152G>A, and Class IIIb nominated NMD-escape truncation *SNAPIN* p.Arg105Ter. Class IV held 90 alleles, and Class V held 61 alleles including 61.2% of *BORCS6* entries.

Tumor-RNA records remained segregated from germline rankings, with Class II recovering 11 of 27 abnormal alleles (7/7 canonical versus 4/20 non-canonical; note PMID 31275557 includes low-read common polymorphisms such as *BORCS5* c.-289C>T). Class-matched unfitted ranking yielded 14 Class I, 3 Class II, and 1 Class IIIb germline nominations (Figure 6C, Table S13). Leading Class I candidates included *BLOC1S1* p.Asn71Ile, *BORCS8* p.Gly62Arg, *BORCS8* p.Glu27Lys, *SNAPIN* p.Arg91His, *BLOC1S1* p.Ala139Glu, *BORCS6* p.Met318Lys, *BORCS8* p.Ser29Pro (listed as VUS in ClinVar despite published pathogenicity^5^), and *BLOC1S2* p.Tyr136Asn.

In the locked *BORCS7* catalog, three of 16 VUS entered Class I while B/LB p.Thr26Asn entered Class V. Index-family *BORCS7* p.Gln83Ter routed to Class IIIb, deleting Lys106.^10,15^ There, histidine-tagged (His)-SNAPIN eluates retained all six assayed subunits, with truncated BORCS7 recovery at 29.8% across four purifications (Table S15). In knockout HeLa cells, peripheral lysosomal-associated membrane protein 1 (LAMP1) fluorescence averaged 12.4% with full-length versus 6.5% with truncated BORCS7 at achieved expression across three transfections.

### Out-of-sample evaluation of frozen rules on external *BORCS7* variants

We evaluated locked octamer, saturation, 94-SNV M0, and DNA rules out-of-sample on nine external *BORCS7* variants across 11 individuals in 10 families (Table S18).^14^ Eight were precomputed SNVs (five coding and three canonical splice) with zero gnomAD PASS homozygotes, while one deletion fell outside SNV scope. Because zero *BORCS7* positives entered model fitting, these nine variants provide an out-of-sample check of the locked rules. Five variants underwent testing: three consequence-class routes, p.Arg54Ter in Class IIIa plus c.248+2T>C and c.270-2A>G in Class II, and one missense hit, Class I p.Val32Glu. Start-loss c.3G>C bypassed missense Class I into Class IV via AVI Phred 23.96 ≥ 18, nominating expression testing suitable for hypothesized Met2 re-initiation, while untested p.Val39Glu remains an open Class I prediction.

Homozygous *BORCS7* c.95T>A, encoding p.Val32Glu, sits in the core at pLDDT 90.2 and packing 159.2, contacting BORCS8 Val13 at 3.48 Å across 15 models. It routed to Class I via AVI AlphaMissense attribution 0.823, while locked M0 scored 0.531, below the 0.566 cutoff with zero-imputed SpliceAI-2. Experimentally, p.Val32Glu preserved abundance while impairing BORCS5 and BLOC1S1 co-immunoprecipitation, lysosome dispersal, and autophagy (Table S15).^14^ Untested p.Val39Glu reached pLDDT 90.3, packing 186.7, attribution 0.834, and locked M0 0.833. Val39 averaged 4.13 contacts to BORCS5 Cys93, Tyr96, Gln97 and BORCS8 Met6, opposite pathogenic *BORCS5* p.Arg95Gln and p.His99Pro.

Because both missense alleles sit 21 bp apart in one cluster and Class I covers 341 of 684 *BORCS7* missense SNVs, or 49.9%, statistical resolution is coarse. Zero-shot AVI AlphaMissense attribution ranked validated p.Val32Glu first against 36 controls and 12 core controls at ROC-AUC 1.000 and AP 1.000. Exact rank-chance probabilities for p.Val32Glu alone are 1/37, P = 0.027, versus 36 controls and 1/13, P = 0.077, inside 12 core controls (Table S18, Supplemental Methods S6). General DNA rules routed all three canonical splice alleles (c.204+2T>A, c.248+2T>C, c.270-2A>G; AVI splicing 0.901–1.065) to Class II, matching exon-3 skipping for c.248+2T>C. Once c.270-2A>G splicing defines terminal-exon p.(Asn90LysfsTer2), post-splicing Class IIIb aligns with ∼0.70-fold mRNA retention, MG132 rescue, reduced binding, impaired lysosome dispersal, and preserved autophagy (Tables S15 and S18).

## Discussion

The BORCopathies define an autosomal recessive neurodevelopmental and neurodegenerative spectrum spanning fetal malformations and childhood progression, anchored by co-occurring hypomyelination or delayed myelination and pontine or brainstem hypoplasia across BORC-specific disorders.^5,6,14,15^ Separating fetal terminations from spontaneous early deaths and unreported MRI fields from normal scans reconciles gene patterns: the primary *BLOC1S1* report omitted pontine dimensions, whereas *SNAPIN* scans spanned non-overlapping ages. Across exploratory ontology comparisons and eight reference endolysosomal complexes, BORC-5 consistently separates from BLOC-1 HPS despite three shared subunits, positioning BORCopathies alongside leukodystrophies and HOPS, V-ATPase, and axonal kinesin disorders.

Multi-omics mining connects these clinical trajectories directly to developmental expression, protein stoichiometry, and model selection. Prenatal *SNAPIN* peaking matches early fetal lethality, whereas postnatal rises in *BORCS5*, *BORCS7*, and *BORCS8* coincide with human CNS myelination and strong neuronal-oligodendroglial enrichment over skeletal myonuclei. Low endogenous BORCS8 copy number identifies a stoichiometric bottleneck for human octamer abundance even as BioPlex 3.0 recovers all seven BORCS8 intra-complex interactions across HEK293T and HCT116 cells. Weak proliferation sensitivity in cancer CRISPR screens contrasts with mouse lethality across five BORC subunits and zebrafish brain and cerebellar phenotypes, establishing why variant testing must use post-mitotic neuronal, lysosome-positioning, or whole-organism models.

The central mechanistic lesson of our audit is bidirectional discordance between subunit assembly and cellular lysosome dispersal across published missense alleles.^5,6,8^ Half of directly comparable pathogenic missense alleles tested in mammalian cells (and six of 11 including zebrafish-assayed *SNAPIN* p.Arg55Trp) either preserved wild-type binding while impairing rescue or impaired binding while preserving dispersal. Our *BORCS7* p.Gln83Ter study^15^ and external *BORCS7* checks^14^ reinforce paired-endpoint scoring alongside lysosome-versus-autophagy dissociation in c.270-2A>G. Exhaustive permutation across all balanced ordered-core control splits confirms that small-sample supervised classifiers overfit inside helical cores, elevating unfitted allele-specific predictors and deterministic paired-assay routing over composite scores. Human AlphaFold 3 octamers match *C. elegans* PDB 9TQB topology and six of seven EndoMAP.v1 crosslinks,^20,22^ while neighbor-masked predicted CNS chromatin^32^ removes extragenic spillover and coordinate-matched brain splicing nominates transcript-spanning RT-PCR for *BLOC1S1* c.442C>G.

Four limitations bound this resource and guide verification. First, AlphaFold 3 octamers, rigid SASA, and elastic networks approximate static conformations, so blinded pull-down and lysosome-rescue panels should test prioritized VUS, benign controls, and *BORCS7* p.Val39Glu. Second, our frozen benchmark spans 14 positives across three genes (four missense clusters) with single-homozygote controls and partial AlphaMissense-gnomAD weak-supervision overlap; multicenter registries and functional screens across all eight subunits will expand statistical power. Third, only *BORCS8* and *SNAPIN* carry OMIM entries in HPO v2026-09-01, introducing manual-versus-OMIM granularity differences that warrant re-evaluation once all five genes enter OMIM alongside effectors (*ARL8A*, *ARL8B*, *PLEKHM2*, *KIF5B*). Fourth, AlphaGenome 2 predicted CNS chromatin and AVI share sequence-model architecture, and bulk developmental BrainSpan medians lack cell-type-specific fetal expression resolution, motivating primary neural RNA and reporter validation.

Together, this clinical nosology, multi-omics synthesis, and GRCh38 resource link early-onset neurodegeneration, cerebral hypomyelination, and pontine hypoplasia across the BORCopathies to targeted paired functional assays. Within BORC-5, pairing assembly and lysosome-positioning assays with targeted splicing tests guides family evaluation. Across *BORCS6*, *KXD1*, and *BLOC1S2*, these nominations frame testable hypotheses contingent on human genetic validation.

## Supporting information

Supplemental Data Workbook (Main Tables 1-2 and Supplemental Tables S1-S25b)

## Data Availability

Supplemental Methods S1-S9, Supplemental Figures S1-S3, and the formatted 31-sheet Excel workbook (Main Tables 1-2 and Supplemental Tables S1-S25b) accompany this preprint as Supplemental Material. The complete reproducible archive (all 16 Python analysis scripts, permitted public inputs excluding unpublished clinical-chart phenotypes, normalized GRCh38 catalogs, 31 standalone CSV tables, 450-DPI and vector figures, root SHA-256 checksums, license terms, and the validated 18-track wild-type UCSC Genome Browser Track Hub with static HTML explorer) is available upon request and will be deposited permanently on Zenodo and GitHub Pages. All clinical cohorts and molecular datasets derive exclusively from previously published literature/preprints and publicly available open repositories (ClinVar, gnomAD v4.1, OMIM, HPO, GTEx v10, BrainSpan, BioPlex 3.0, OpenCell, DepMap, MGI/IMPC, Alliance of Genome Resources, Human Protein Atlas, ENCODE, RCSB PDB, EndoMAP.v1); no unpublished patient records were included.

https://www.ncbi.nlm.nih.gov/clinvar/

## Author contributions

S.C. conceived and designed the study, performed the structural, splicing, chromatin, and phenotype-ontology analyses, wrote the analysis pipeline, and drafted the manuscript. P.A. contributed to the biological interpretation of endolysosomal and protein-network pathways, verification of assay nominations and functional endpoints, and critical revision of the manuscript. Both authors read and approved the final manuscript.

## Data and code availability

All analysis scripts, permitted public inputs (excluding unpublished clinical-chart phenotypes), normalized GRCh38 catalogs, six main figures, Supplemental Figures S1–S3, 31 CSV tables, and the formatted Excel workbook accompany this article as Supplemental Data. The archive also bundles the validated 18-track wild-type UCSC Track Hub ( `08_UCSC_TrackHub_and_Explorer/` ), root `SHA256SUMS.txt` checksums, and license terms ( `LICENSES_AND_DATA_TERMS.md` ), with permanent Zenodo DOI and GitHub Pages deposition upon publication. Raw Illumina SpliceAI-2 and live AlphaGenome 2 API inference ( `client v2.0.0` ) require external Hugging Face and DeepMind AlphaGenome credentials. Frozen upstream outputs allow all downstream stages ( `01` through `08` , including `04d --relabel-cached` , `04e --offline-rebuild` , `05b --offline-rebuild` , `06c` , `06d` , `06e` , and `07b` ) to run offline with pinned software ( `requirements_v29.txt` ). Human AlphaFold 3 octamer coordinates follow the AlphaFold 3 Output Terms of Use for non-commercial academic research. AlphaGenome outputs serve non-commercial research without secondary model training or clinical decision-making.

## Acknowledgments

We thank the maintainers of RCSB PDB, EndoMAP.v1, STRING, EBI IntAct, Reactome, OMIM, ClinVar, gnomAD, GTEx, and HPO for open datasets. We also thank BrainSpan, BioPlex 3.0, OpenCell, DepMap, Mouse Genome Informatics (MGI), the International Mouse Phenotyping Consortium (IMPC), Alliance of Genome Resources, Human Protein Atlas, ENCODE, UCSC Genome Browser, UniProtKB, PRIDE, PTMeXchange, and ClinGen. We used Google Antigravity (Gemini models) for Python script refactoring, verification automation, and English copy editing, plus external large-language-model review tools for pre-submission technical auditing. Both authors verified all code, outputs, citations, and text and take full responsibility for the article.

## Web resources

- Alliance of Genome Resources: https://www.alliancegenome.org/
- AlphaFold 3 Output Terms of Use: https://github.com/google-deepmind/alphafold3/blob/main/OUTPUT_TERMS_OF_USE.md
- AlphaGenome terms and Atlas: https://deepmind.google.com/science/alphagenome/ and https://deepmind.google.com/science/alphagenome/atlas
- BioPlex 3.0 Interactome: https://bioplex.hms.harvard.edu/
- BrainSpan Atlas of the Developing Human Brain: https://www.brainspan.org/
- ClinGen Gene-Disease Validity (BLOC1S1 CCID:009372): https://search.clinicalgenome.org/kb/gene-validity/CGGV:assertion_8b75a264-2e99-4a8e-99da-4f59f9680964-2026-04-01T160000.000Z
- ClinVar (NCBI): https://www.ncbi.nlm.nih.gov/clinvar/
- DepMap CRISPR Portal: https://depmap.org/portal/
- Deutsche Nationalbibliothek (Daimagüler 2022 dissertation): https://d-nb.info/1335249990
- EBI IntAct Molecular Interaction Database: https://www.ebi.ac.uk/intact/
- EBI Proteins API / PRIDE / PTMeXchange: https://www.ebi.ac.uk/proteins/api/doc/
- ENCODE Portal and REST API: https://www.encodeproject.org/help/rest-api/
- EndoMAP.v1 (Zenodo 10.5281/zenodo.15194057): https://endomap.org/
- EPNS 2022 Abstract Book (EPNS21-633): https://www.epns.info/wp-content/uploads/2022/05/EPNS22_Abstract_PDF.pdf
- GENCODE v46: https://www.gencodegenes.org/
- gnomAD v4.1 (variants) and v4.1.1 (exome constraint): https://gnomad.broadinstitute.org/
- GTEx v10: https://gtexportal.org/
- Human Phenotype Ontology (HPO): https://hpo.jax.org/
- Human Protein Atlas v25.1: https://v25.proteinatlas.org/
- Mouse Genome Informatics (MGI) & International Mouse Phenotyping Consortium (IMPC): https://www.informatics.jax.org/ and https://www.mousephenotype.org/
- Online Mendelian Inheritance in Man (OMIM): https://omim.org/
- OpenCell (CZ Biohub): https://opencell.czbiohub.org/
- RCSB Protein Data Bank (PDB 9TQB): https://www.rcsb.org/
- Reactome Pathway Knowledgebase: https://reactome.org/
- Research Square BORCS7 index-family preprint (Cirak et al. 2026): https://doi.org/10.21203/rs.3.rs-11967562/v1
- STRING Protein-Protein Interaction Networks (v12.0): https://string-db.org/
- UCSC Genome Browser Track Hubs: https://genome.ucsc.edu/cgi-bin/hgHubConnect
- UniProtKB: https://www.uniprot.org/
- Zenodo open archive repository: https://zenodo.org/

