## Supplemental Material (Supplemental Methods S1-S9 and Supplemental Figures S1-S3) for "The BORCopathies are distinguished by early-onset neurodegeneration, cerebral hypomyelination, and pontine hypoplasia"

##### S1. Gene Anchors, Genomic-Position Exon Assignment, Frameshift PTC Translation, ClinVar Normalization, and Allele-Exact gnomAD v4.1 PASS Annotation

**Transcript Anchors and Exon Assignment.** All genomic coordinates were anchored to GENCODE v46 MANE Select transcripts on GRCh38 (*BORCS5* ENST00000314565.9, *BORCS6* ENST00000389017.6, *BORCS7* ENST00000339834.10, *BORCS8* ENST00000462790.8, *KXD1* ENST00000222307.9, *BLOC1S1* ENST00000548925.6, *BLOC1S2* ENST00000370372.7, and *SNAPIN* ENST00000368685.6). Variant exon numbers were assigned directly from the genomic coordinate of the altered nucleotide while recording the exon of the 5'-most coding base of the altered codon separately; on minus-strand *BORCS8*, split-codon synonymous allele chr19:19182683:G>A (c.216C>T, p.Ser72=, VCV005038931.1) therefore maps to Exon 4 (codon-start Exon 3). Authoritative NCBI ClinVar VCV XML records yielded 440 raw summary hits across all eight loci. Excluding multi-gene structural variants, duplicates, and non-MANE locus overlaps retained 255 localized MANE Select entries (251 SNVs and 4 left-normalized P/LP small frameshift indels; Table S4). Every allele matched UCSC GRCh38 reference DNA at 100% identity, placing three *KXD1* 5'-UTR entries at chr19:18557891:C>T, chr19:18557895:C>T, and chr19:18560807:A>G. All 322 scored SNVs carry populated MANE Select transcript HGVS c. strings and MANE coding consequence classifications (zero blank fields, including the five recovered intronic SNVs *KXD1* c.254+126C>G, c.254+131G>C, c.254+170G>A, c.301+60C>T, and *BLOC1S1* c.351+31A>G).

**Direct Frameshift Translation and NMD Geometry.** For all four P/LP frameshift indels in Table S4, the mutated MANE Select coding sequence plus downstream 3'-UTR exon sequence was translated directly in silico to record four separate fields: indel anchor amino acid, first altered amino acid, translated premature termination codon, and distance in nucleotides to the final exon-exon junction. Specifically: *BORCS8* c.71_75dup (p.Asn26fs) carries anchor residue 24, first altered residue Asn26, translated premature termination at codon 76, and distance +182 nt upstream of the final Exon 5/6 junction (NMD-sensitive); *BORCS5* c.316del (p.Ala106fs) carries anchor 106, first altered residue 106, translated PTC 125 (−13 nt, terminal Exon 4, NMD-escape); *BORCS5* c.382_383del (p.Leu128fs) carries anchor 128, first altered residue 128, translated stop at codon 213 extending beyond the canonical 196-aa stop into the 3' UTR (−276 nt, NMD-escape); and *BORCS5* c.420del (p.Lys141fs) carries anchor 140, first altered residue 141, translated PTC 149 (−84 nt, NMD-escape).

**ClinVar Cohort Partitioning and Tumor-RNA Provenance.** The 251 ClinVar SNVs partitioned into 14 germline Pathogenic/Likely Pathogenic (P/LP) SNVs (7 zero-star, 6 one-star, 1 two-star; 5 nonsense, 3 canonical splice, 6 missense across *BORCS5*, *BORCS8*, and *SNAPIN*) and 9 Benign/Likely Benign (B/LB) SNVs. An additional 199 unresolved clinical submissions comprised 196 missense VUS, 1 nonsense VUS (*SNAPIN* c.313C>T, p.Arg105Ter), 1 conflicting canonical splice variant (*BORCS5* c.203-1G>T, homozygous in individual F-IV:1 [Main Ref. 6]), and 1 unclassified missense entry (*KXD1* c.69T>A; total 197 coding missense variants among the 199 unresolved SNVs; *BORCS6* c.326G>C records origin unknown). Twenty-nine ClinVar entries citing PMID 31275557 (Main Ref. 31) formed a separate tumor-RNA evidence-only cohort (42 SCVs with origin recorded as not applicable: 27 functionally abnormal, 2 function uncertain, 0 functionally normal controls). Tables S4 and S7 separate tumor-RNA event type, supporting junction read count, origin status, and gnomAD allele frequency to distinguish high-support tumor-RNA splicing variants (documenting tumor tissue provenance with unverified germline-versus-somatic status) from common polymorphisms such as *BORCS5* c.-289C>T (rs10772552, 1 junction read in ClinVar XML, $P = 0.0497$, 211,360 gnomAD PASS homozygotes). Germline functional SCVs on *SNAPIN* entries (patient fibroblast RNA-seq exon-2 skipping for c.144-1G>A and zebrafish morpholino rescue using intron-free human mRNA for c.147G>C and c.163C>T; Main Ref. 7) were stored in a separate germline functional column.

**Allele-Exact gnomAD v4.1 PASS Joins.** Across 9,753 raw gnomAD v4.1 records across the eight genes, 7,154 passed exome or genome quality filters. Eighty-five coding or splice-region variants carried reported homozygotes; excluding two exome AS_VQSR-filtered records (chr17:8189566:C>T and chr19:18568541:C>G) left 83 PASS variants, and excluding 10 coding or splice-region ClinVar overlaps yielded 73 disjoint PASS variants with reported homozygotes (71 SNVs and 2 small indels; Table S5; 36/71 disjoint SNV controls carry exactly 1 reported homozygote). Both coding indels in Table S5 carry corrected MANE Select coding consequences (*BORCS6* chr17:8189388:C>CGGTGTG, in-frame insertion at residue 251; *BLOC1S1* chr12:55716111:A>ACCCAGCC, frameshift variant at residue 20). Independently of benchmark cohort membership, all 322 SNVs were joined directly against the eight archived gene-level gnomAD v4.1 PASS JSON files, populating observation status, exome and genome PASS homozygote counts, combined homozygote count, PASS allele frequency, and a separate disjoint benchmark control flag (set exclusively for the 71 disjoint controls). Across all 322 SNVs, 271 are observed in gnomAD v4.1 PASS (195 in both exomes and genomes, 68 exome-only, 8 genome-only) and 51 are unobserved, with absent dataset cells coded explicitly as NA separately from observed 0. Programmatic assertions verify zero mismatches across all 322 SNVs and recover all 13 ClinVar alleles carrying PASS homozygotes: the 10 coding or splice-region overlaps listed above plus 3 UTR or intronic tumor-RNA entries outside the coding/splice-region filter (*BORCS5* c.-289C>T [211,360], *BORCS5* c.361-11C>G [2], and *KXD1* c.101+46C>T [3]), alongside *SNAPIN* p.Glu49Asp (1, P/LP, AF 0.000105; Main Ref. 7), *BLOC1S1* p.Ile136Thr (1, Class I VUS), and *BORCS6* p.Arg274Gln (1, Class IV VUS). Individual carrier ages, phenotypes, and penetrance are unobservable from aggregated gnomAD counts.

#### S2. Track 1: Human AlphaFold 3 Octamers, Cryo-EM Comparison, All EndoMAP.v1 Crosslinks, Kirchhoff GNM, and PTM SASA

**AlphaFold 3 Ensemble and Cryo-EM Reference.** Fifteen wild-type human BORC octamer structures (3 random seeds, 5 ranked models per seed; 1,385 residues total, 846 core residues at pLDDT $\geq 70$) were generated with AlphaFold 3 (Main Ref. 23). Input sequences matched GRCh38 translations except for common polymorphism *KXD1* p.Pro157Ala (rs7648, chr19:18568569:C>G, gnomAD v4.1 AF 0.5467, 247,839 homozygotes), located in a low-confidence C-terminal segment (mean pLDDT 35.1, zero inter-subunit contacts) outside the segment modeled in PDB 9TQB (residues 32–80). In the human octamer, the eight subunits organize into two antiparallel four-helix bundles meeting at a central N-terminal junction: Bundle 1 (BORCS5, BORCS7, SNAPIN, BLOC1S2) and Bundle 2 (BORCS6, BORCS8, BLOC1S1, KXD1). Cryo-EM-fitted *C. elegans* coordinates (PDB 9TQB, 7.8 Å, 749 modeled Cα atoms, 5,896 heavy atoms; crosslink-informed AlphaFold flexible refinement into EMDB EMD-56129; Main Ref. 20) were retrieved from RCSB PDB, while map EMD-62312 (8.8 Å; Main Ref. 21) served as a qualitative literature comparator without coordinate retrieval. Because 7.8 Å cryo-EM density does not resolve experimental side-chain heavy atoms, cross-species comparisons corroborate two-bundle subunit-pairing topology and coarse-grained Cα elastic coupling while human side-chain contacts remain predicted.

**Contacts, Packing, Elastic Networks, and Sensitivity Checks.** Across all 28 subunit pairs (Table S1), inter-subunit contacts counted unique residue pairs with at least one heavy-atom distance $\leq 4.5$ Å (15-model ensemble mean and SD; individual-model $\rho = 0.842–0.871$ against PDB 9TQB integer counts). We also computed 10 Å heavy-atom packing density, helical $i \rightarrow i+4$ backbone hydrogen-bond occupancy ($\leq 3.5$ Å), and recurrent interface presence ($\geq 50\%$ of models). Unweighted Kirchhoff Gaussian Network Models (10 Å Cα cutoff, slowest 10 nonzero modes; Main Ref. 24) were evaluated on species-specific ordered cores without residue-by-residue alignment (ensemble mean and SD in Table S1). Because global slow-mode cross-correlations sum signed opposing dipole displacements across the two four-helix bundle halves, raw intra-module averages remain near zero (BORC-specific intra mean $-0.0241$, Shared intra mean $-0.0468$, inter-module mean $-0.0267$), whereas pairwise subunit rankings conserve the worm elastic topology. The composite Track 1 weighted 3D score combined five standardized structural features across all 1,385 residues (score SD = 0.786, without gnomAD allele frequency): $0.30 \times z(\text{inter-subunit contacts}) + 0.25 \times z(\text{10 Å packing}) + 0.20 \times z(\text{pLDDT}) + 0.15 \times z(\text{GNM rigidity}) + 0.10 \times z(\text{helical occupancy})$. Sensitivity analyses spanned rank-0 models of the three seeds ($\rho = 0.737–0.742$), nine cutoff and mode-count combinations (8 / 10 / 12 Å × 5 / 10 / 20 modes; $\rho = 0.729–0.769$), and exact 8! (40,320) subunit-node permutations (contacts: 1/40,320; GNM: 573/40,320). Steep slow-mode transition segments used the sequence-contiguous slow-mode displacement gradient Z-score across the five slowest modes (adjacent residues separated by 1 position; Z ≥ +1.5, n = 60; Z ≥ +1.0, n = 118; Main Ref. 25), with local mean-square fluctuation minima (n = 98) tabulated separately in Table S10.

**EndoMAP.v1 Crosslink Audit and PTM Solvent Accessibility.** All seven inter-subunit within-BORC crosslinks and one intra-subunit crosslink from EndoMAP.v1 Supplementary Table 2 rev. 2, Sheet 2c (Zenodo DOI 10.5281/zenodo.15194057; inter-subunit rows 663, 664, 697, 698, 752, 921, and 941; intra-subunit BORCS6 row 11316; Main Ref. 22) were evaluated across all 15 AlphaFold 3 models for Cα–Cα and Nζ–Nζ distances against a 30 Å Cα DSSO reference (Table S14). Six of seven inter-subunit links satisfied ≤ 30 Å Cα in 15/15 models (BORCS5 Lys141–SNAPIN Lys83: 11.91 ± 0.16 Å; BORCS5 Lys148–SNAPIN Lys83: 12.12 ± 0.22 Å; BORCS5 Lys189–BORCS7 Lys106: Cα 7.16 ± 0.53 Å and Nζ 10.07 ± 0.75 Å; KXD1 Lys32–BLOC1S1 Lys83: 9.89 ± 0.05 Å; SNAPIN Lys73–BLOC1S2 Lys92: 11.14 ± 0.11 Å; BLOC1S2 Lys71–BLOC1S1 Lys40: 19.70 ± 0.12 Å). One inter-subunit link, BORCS6 Lys224–BLOC1S2 Lys92 (row 697, XlinkX 78.17), exceeded 30 Å in 15/15 models (mean Cα 44.54 ± 5.97 Å, range 31.37–53.52 Å; BORCS6 Lys224 mean pLDDT 62.98 vs BLOC1S2 Lys92 90.80). The sole intra-subunit link, BORCS6 Lys224–Lys119 (row 11316, XlinkX 75.11), spanned mean Cα 67.66 ± 29.49 Å (range 25.19–117.28 Å; 1/15 models ≤ 30 Å), reflecting low structural confidence inside the flexible central BORCS6 linker (residues 119–224 of 357; Lys119 mean pLDDT 32.58, Lys224 mean pLDDT 62.98). Post-translational modification context mapped reviewed UniProtKB entries and EBI Proteins Proteomics PTM records (retrieved 2026-11-21) onto all 15 human octamers using Shrake-Rupley atomic SASA (BioPython v1.88, 1.40 Å probe, 100 sphere points; relative SASA normalized to theoretical MaxASA, Tien et al., PLoS One 2013;8(11):e80635, PMID: 24278298) on rigid isolated monomers versus intact octamers without monomer relaxation, alongside unannotated BORC residue background controls (Supplemental Note 1, Table S12).

#### S3. Track 2: Exon 3n Symmetry, MANE-Translated Focal-Free PASS LOCO, GTEx v10, HPA v25.1, SpliceAI-2, and Exact-Endpoint AlphaGenome 2

**Exon Geometry, NMD Zones, and MANE-Translated LOCO.** Internal pure-CDS symmetry counted exons flanked on both ends by coding sequence whose width was divisible by three. Premature termination susceptibility mapped the 5'-most nucleotide of each codon > 55 nt upstream of the final exon-exon junction (NMD-sensitive) versus ≤ 55 nt upstream, terminal, or intronless (NMD-escape; an alternative 3'-base convention shifts 6/1,385 codons and 0/322 SNVs; intronless *BORCS6* carries NA in final exon-exon junction distance fields). For leave-one-codon-out (LOCO) missense depletion, every gnomAD v4.1 PASS SNV within the MANE Select CDS was translated directly on GRCh38 MANE Select before classifying missense versus synonymous counts (reclassifying 21 VEP-missense calls that translate synonymously on MANE Select: 15 in *BORCS8* and 6 in *KXD1*, moving *BORCS8* residue 113 from −5.2240 to +0.0302 while preserving original VEP consequence annotations). Centered 21-codon windows and gene-wide background rates excluded the focal codon; LOCO serves as an empirical local observed-to-expected depletion proxy without trinucleotide mutability adjustment, and a parallel sensitivity track omitted all 94 benchmark alleles from the population catalog.

**Expression and Single-Nuclei Reference Atlases.** GTEx v10 gene summaries (54 tissues, un-clumped single-tissue *cis*-eQTL variant-tissue pairs across 50 tissues; *BORCS7* carries 42,755 pairs across 1,969 variants in 49 tissues reflecting linkage disequilibrium and multi-tissue sharing at 10q24.32) and gnomAD v4.1.1 exome constraint metrics (LOEUF, missense O/E) are tabulated in Table S2 (13 genes × 22 columns); the 13 × 13 adult CNS median TPM matrix is tabulated in Table S3 (using GTEx v10 portal downloads alongside foundational GTEx methodology, Main Ref. 35). Human Protein Atlas v25.1 bulk cerebral cortex consensus (nTPM), cross-region brain single-nuclei (nCPM), and skeletal-myonuclei counts across 39 loci (37 network genes plus *BORCS8-MEF2B* ENSG00000064489 / ENST00000514819.7 and *MEF2B* ENSG00000213999 / ENST00000424583.7) reside in the bundled public single-cell atlas.

**Unconditional SpliceAI-2 and Exact-Endpoint AlphaGenome 2.** All 322 public SNVs were scored unconditionally in 1D and exact top-1,024 2D junction-attention modes using the two-checkpoint Illumina SpliceAI-2 ensemble under single-pass float16 autocast on Apple Silicon MPS (139,264 bp context yielding 8,192 central 1D positions; 109 warm-cached exact-2D records verified against direct inference within $\leq 10^{-5}$ across 8 float fields on chr12:12361350:G>A and chr1:153658886:G>A, plus 213 newly scored SNVs). Because 2D attention spans 8,192 central bp, both ends of the 74,278 bp canonical *BORCS5* intron 2 cannot co-occur in a single 2D matrix, motivating complementary 1-Mb AlphaGenome 2 modeling. Direct 1-Mb AlphaGenome 2 inference (client v2.0.0) scored all 14 germline P/LP SNVs across brain (UBERON:0000955), cerebellum (UBERON:0002037), spinal cord (UBERON:0002240), and skeletal muscle (UBERON:0001134) using gene-level RNA-seq log-fold-change and polyadenylation scorers (target transcript IDs are blank for gene-level scorers in Table S6; all 56 runs returned RNA-seq and splicing scores, whereas 40/56 returned polyadenylation scores because all 16 *BORCS8* runs returned no *BORCS8*-matched polyadenylation row, consistent with readthrough locus annotation at *BORCS8-MEF2B*).

**Exact MANE Intron Matching and Saturation Archive.** Across all 15 selected brain splice candidates (tabulated completely with raw REF/ALT signals, percent changes, and ratio estimates in Table S6b, including unresolved VUS *BLOC1S1* c.442C>G, p.Leu148Val, chr12:55719589:C>G, VCV002613519.2), canonical MANE introns were matched by exact normalized chromosome, strand, start, and end 0-based half-open GTF boundaries; nearby shifted junctions (such as *BORCS8* c.150+1G>T cryptic donor chr19:19186098-19186893(−), rising from 0.041 to 0.854 and shifted 1 bp from canonical MANE Intron 2 chr19:19186098-19186892(−)) are labeled non-canonical with a 1-bp offset proximity note. Alternative junctions required unrounded $|\Delta| \geq 0.05$ with full-precision ratio computation before half-away-from-zero rounding, and all 15 variants appear in Table S6b (*KXD1* c.254+1G>A intron 3 shifted donor 0.001 → 9.145, pseudocount $+10^{-4}$ ratio ~11,755× vs raw ratio ~13,488×). For *BLOC1S1* c.442C>G in terminal Exon 4, brain AlphaGenome 2 scores were splice sites 0.028, splice-site usage 0.152, splice junctions 0.717, and RNA-seq −0.123; canonical *BLOC1S1* (NM_001487.4) Intron 3 (chr12:55719223-55719498(+)) moved from 39.22 to 37.53 (−4.3%), whereas three downstream *RDH5*-locus junctions increased: chr12:55721947-55723885(+) (1.89 → 2.68, +42.1%) and chr12:55724049-55724321(+) (2.08 → 2.76, +32.7%), both annotated in *RDH5* (NM_002905.5, NM_001199771.3) and *BLOC1S1-RDH5* (NR_037658.1), plus chr12:55721494-55721688(+) (1.45 → 1.89, +30.3%), a canonical *RDH5* intron sharing only its acceptor (chr12:55721688) with *BLOC1S1-RDH5*. Neither the annotated chimeric *BLOC1S1*-to-*RDH5* bridging junction (chr12:55719223-55721688(+) in NR_037658.1) nor the SpliceAI-2 2D pair (chr12:55719589 to chr12:55721688) appeared among the ten archived brain predictions. AlphaGenome Atlas supplied published AVI Phred scores and 18 modality attributions across the 324-row variant catalog (including two excluded AS_VQSR homozygotes at rows 152 and 236), and Table S7 compiles six derived attribution fields for the 322 scored SNVs. In the bundled 25,056-SNV locus saturation archive (12,465 sense-codon SNVs, 8,976 missense SNVs, 72 terminal stop-codon SNVs carrying sense-atlas sentinel 0 with accurate protein HGVS, and 12,519 non-coding/flanking SNVs; Table S10), the eight initiator Met1 codons form a separate group leaving 1,377 non-initiator sense codons.

#### S4. Downstream Integration: AlphaGenome-Compliant Native Ablations, Ordered-Core Overfitting Audit, Substitution-Aware Assay Routing, and HPO Clustering

**AlphaGenome-Compliant Models and Feature Gating.** To maintain full compliance with DeepMind AlphaGenome terms (license documentation in the archive root), zero supervised models fit parameters on AlphaGenome or AlphaGenome Atlas outputs; published standalone AVI Phred and AVI AlphaMissense attribution are evaluated without fitting to BORC class labels. Supervised native logistic regressions (regularization $C = 0.5$, balanced class weights, foldwise standardization) applied biological feature gating: (i) the six Track 1 structural descriptors (mean pLDDT, inter-subunit contacts, 10 Å heavy-atom packing, helical occupancy, Kirchhoff GNM rigidity, and slow-mode hinge gradient Z-score) were non-zero only for amino-acid-altering SNVs (missense, nonsense, and start-loss) and zero for synonymous and non-coding SNVs (retaining raw codon 3D columns in Table S7); (ii) the NMD-sensitive premature termination indicator equaled 1 exclusively for nonsense variants in the NMD-sensitive zone. Specifically, native dual-track M0 combined exactly four amino-acid-gated Track 1 descriptors (mean pLDDT, inter-subunit contacts, 10 Å heavy-atom packing, and Kirchhoff GNM rigidity, omitting helical occupancy and slow-mode hinge gradient) with six native sequence features (SpliceAI-2 1D max, SpliceAI-2 2D max, MANE-translated LOCO depletion, nonsense indicator, PTC-gated NMD sensitivity, and missense indicator). Genomic-only M0 omitted the four structural descriptors, pure-3D M1 used all six structural descriptors alone, and the three-consequence-indicator baseline fitted only missense, nonsense, and canonical splice indicators on identical folds. Cross-track correlations across 322 SNVs spanned $\rho = 0.232$ to $0.522$ (SpliceAI-2 1D vs AVI splicing $\rho = 0.806$).

**Cross-Validation Splits, Ordered-Core Audit, and Rank Stability.** Within each gene, benchmark alleles (14 P/LP across 8 positive components [7 zero-star], 9 B/LB, 71 gnomAD PASS homozygotes) within $\leq 25$ bp or $\leq 5$ linear amino acids merged transitively into 53 spatial components (6 cross-fold pairs remained within $\leq 10$ residues; a $\leq 50$ bp / $\leq 5$ aa split formed 42 components). Evaluation comprised spatially disjoint 5-fold CV, pooled 8-gene LOGO (n = 94), positive-bearing 3-gene LOGO (n = 43: 14 vs 29), disjoint-chromosome retrained CV across five chromosomes, benchmark-excluded LOCO sensitivity, and three MANE coding missense views (omitting constant consequence/NMD indicators and MANE-synonymous *KXD1* p.Glu110=): (i) all 8 genes (6 P/LP across 4 independent positive clusters vs 36 controls: AVI AlphaMissense attribution 0.9676 / 0.8766, 10 Å packing 0.9537 / 0.6496, refitted M0 0.7778 / 0.2876); (ii) ordered core at pLDDT ≥ 70 (all 6 positives lie at pLDDT 91.29–93.97, whereas 24/36 controls lie below 70, leaving 6 P/LP across 4 clusters vs 12 ordered-core controls: AVI AlphaMissense attribution 0.9167 / 0.8857, 10 Å packing 0.8611 / 0.6496, pLDDT 0.8333 / 0.7065, standalone AVI Phred 0.8333 / 0.7321, while refitted seven-feature M0 collapsed to 0.3750 / 0.2997 and genomic-only M0 to 0.1667 / 0.2419; paired cluster-bootstrap AVI AlphaMissense attribution minus 10 Å packing ΔROC +0.0556, 95% CI −0.0619 to +0.2278); and (iii) positive-bearing 3-gene missense subset (*BORCS5*, *BORCS8*, *SNAPIN*, 6 P/LP vs 14 controls: AVI AlphaMissense attribution 0.9524 / 0.9107, 10 Å packing 0.9286 / 0.7345, standalone AVI Phred 0.9286 / 0.8965; Table 2). Because AlphaMissense uses weak supervision from human and primate population allele frequencies (Main Ref. 36), comparisons involving AVI or AlphaMissense against gnomAD homozygote controls carry partial population-frequency proxy overlap. Component-clustered bootstrapping (2,000 resamples of 53 components at fixed OOF scores) estimated 95% CIs and paired deltas. Leave-one-positive-cluster-out stability kept full-cohort native M0 within ROC-AUC 0.957–0.969 (AP 0.745–0.789), 8-gene 10 Å packing within 0.950–0.979 (AP 0.567–0.804), and leave-one-positive-gene-series-out 10 Å packing within 0.938–0.976 (pLDDT 0.944–0.955). Three operating points were audited per comparator: pooled OOF 13/14 threshold (exploratory exact two-sided McNemar P = 1.000 for M0 Native vs unfitted AVI), fold-transferred training threshold (detecting 10/14 positives [71.4%, missing 4 of 6 missense positives] at 5/71 controls), and nested inner 4-fold OOF threshold.

**Substitution-Aware Assay Routing and Unfitted Germline Ranking.** Deterministic five-class routing assigned all 322 SNVs: Classes IIIa and IIIb captured premature termination (AVI termination attribution ≥ 0.50 or nonsense), split by the 55-nt NMD rule; Class II captured SpliceAI-2 1D ≥ 0.20, 2D ≥ 0.20, or AVI splicing ≥ 0.40 (7/7 canonical vs 4/20 non-canonical abnormal tumor-RNA alleles); Class I required a substitution-aware AND gate combining MANE coding missense consequence, pLDDT ≥ 70, inter-subunit contacts ≥ 1.5 or 10 Å packing ≥ 125, and in-sample-calibrated AVI AlphaMissense attribution ≥ 0.35 (set immediately below the lowest benchmark missense positive, *SNAPIN* p.Glu49Asp at 0.35507, while removing the substitution-blind Track 1 Z ≥ 0.50 bypass). In-sample, this threshold excluded 9/9 ClinVar B/LB controls from Class I (*BORCS7* p.Thr26Asn routed to Class V), removed 18 conservative VUS to yield 44 germline Class I SNVs (all 44 meet packing ≥ 125, 9 have < 1.5 contacts), and reduced eight-subunit BORC coding missense saturation breadth from 42.7% (3,831/8,976) to 37.2% (3,336/8,976; 3,359 raw; 504/998 [50.5%] in *BLOC1S1*, 4-of-4 random draw rate 6.47%). Among the six positive missense alleles, minimum pLDDT is 91.29 and minimum packing is 156.1. Dual-hit Class I+II alleles routed to Class II when AVI splicing ≥ 0.65. Class IV captured remaining alleles with AVI Phred ≥ 18.0, regulatory attribution ≥ 0.15 (computed in the main catalog across six regulatory channels: CAGE, DNase, ATAC, ChIP-histone, ChIP-TF, and PRO-cap, excluding RNA-seq), or ordered missense slow-mode gradient Z ≥ 1.0; Class V held the remainder. Because full-fit M0 overfits ordered-core missense variants, Tables S8 and S13 segregate the 199 germline unresolved clinical SNVs from the 29 tumor-RNA SNVs and rank germline variants within each assay class by unfitted class-matched predictors (AVI AlphaMissense attribution for Class I, maximum SpliceAI-2 or AVI splicing for Class II, AVI termination attribution for Class III, and AVI Phred for Classes IV–V), retaining full-fit M0 for reference only. Nineteen published alleles spanning *BLOC1S1*, *BORCS5*, *BORCS8*, *SNAPIN*, and *BORCS7* (12 baseline alleles, 1 index-family *BORCS7* p.Gln83Ter allele, and 6 external *BORCS7* alleles: 5 functionally tested plus untested p.Val39Glu) were audited in Table S15.

**12-Gene Baseline HPO Clustering and Sensitivity.** Primary 12-gene HPO comparisons spanned four BORC disease genes, four BLOC-1 HPS genes, three EndoMAP.v1 partners (*ATP6V0A1*, *PI4K2A*, *RAB7A*), and *LAMTOR2*, requiring observed positive status and excluding non-applicable tiers (252 unique HP:0000118 terms; HPO release v2026-09-01, JAX API retrieval 2026-11-20; Tables S9 and S11). Lin BMA similarity and exact permutations (C(8,4) = 70 and C(6,2) = 15) ran at float64 precision with two-contrast Holm correction, paired with a 268-term secondary clinical sensitivity matrix (Table S9b: Contrast 1 BORC intra vs BLOC-1 HPS exact P = 0.0143, Holm P = 0.0286; Contrast 2 BORC–EndoMAP CNS vs BLOC-1 HPS exact P = 0.0667, Holm P = 0.0667) and equal-depth six-term subsampling (1,000 replicates, seed 5982: median Δ 0.225, 728/1,000 draws with nominal P ≤ 0.05).

#### S5. AlphaGenome 2 Predicted Human CNS Chromatin, Neighbor-Exon Masking, Full-Locus AVI Saturation, and Wild-Type UCSC Track Hub

**Predicted Human CNS Chromatin and Width-Matched Null Control.** Extending the cell-type-aware non-coding framework of Lee et al. (Main Ref. 32), we retrieved all 660 ENCODE cCREs within ±50 kb of each MANE Select gene body from the UCSC REST combined ENCODE cCRE GRCh38 track (zero missing Z-scores; Table S16). Direct 1-Mb AlphaGenome 2 interval prediction (client v2.0.0) used exclusively assay-tissue conditions with experimental training data (output values at BORC loci are sequence-based model predictions distinct from locus sequencing reads) across seven neural conditions (56 calls): motor neuron (CL:0000100, predicted ATAC-seq, H3K27ac, H3K4me3), brain glutamatergic neuron (UBERON:0000955_CL:0000679, scATAC-seq 10X), brain GABAergic neuron (UBERON:0000955_CL:0000617, scATAC-seq 10X), primary motor cortex oligodendrocyte (UBERON:0001384_CL:0000128, scATAC-seq 10X), astrocyte (UBERON:0001384_CL:0000127, scATAC-seq 10X), microglia (UBERON:0001384_CL:0000129, scATAC-seq 10X), and dorsolateral prefrontal cortex (UBERON:0009834, DNase-seq, H3K27ac, H3K4me3, H3K27me3, and intact Hi-C 2,048-bp contact maps). Empirical 95th-percentile thresholds over non-cCRE locus background classified 563/660 (85.3%) elements as predicted CNS-open across the seven accessibility tracks (544 opened in at least one of the six scATAC/ATAC lineages and 19 opened exclusively via prefrontal cortex DNase-seq, labeled explicitly as prefrontal-cortex DNase-only in Table S16 and the UCSC cCRE track) and 326/660 (49.4%) as predicted CNS-active. Exact enumeration of width-matched same-locus non-cCRE background windows yielded descriptive null expectations of 317.1/660 (48.05%, 1.78×) for CNS-open and 44.6/660 (6.76%, 7.31×) for CNS-active without independence-assuming Poisson-binomial P values (because adjacent cCREs share correlated chromatin signals). Predicted prefrontal cortex Hi-C TSS contact scores were distance-normalized and cross-annotated with GTEx v10 Brain *cis*-eQTL overlaps (96 cCREs; Table S16).

**Neighbor-Gene Exon Masking, Full-Locus Saturation, and UCSC Track Hub.** Complete AlphaGenome Atlas saturation scanned 364,031 bp (363,659 bp inside ±50 kb plus 372 bp overhang on two boundary-straddling cCREs; 1,092,093 substitutions) spanning all eight MANE Select gene bodies (173,647 bp including the 74-kb *BORCS5* intron 2), strand-aware 5-kb upstream promoter and 2-kb downstream 3' flanks (exact 16,000 bp of 2-kb proximal promoters across both strands), and all 660 ±50-kb cCREs. All three substitutions per base pair were evaluated before position-level collapsing (non-coding maximum AVI Phred excluding coding missense, termination, start-loss, and stop-loss modalities). To prevent adjacent-gene exon and splicing spillover across gene-dense ±50-kb loci, all 2,287 non-BORC GENCODE v46 exons within ±50 kb were masked (±10 bp splice margin) alongside extragenic splicing attributions across distal cCRE, promoter, and proximal-flank compartments, and non-BORC protein-coding exons (±10 bp) were masked inside BORC deep introns (including antisense *ITGA7* overlap in *BLOC1S1*). In Pass 1 (base-pair compartment summaries), extragenic bases whose top modality was merged splicing or overlapping neighboring exons ±10 bp were masked, totaling 55,340 masked bp (28,469 extragenic neighbor exon only, 15,095 extragenic splicing only, 11,481 both, and 295 intronic overlapping coding neighbor exon). In Pass 2 (SNV-level hotspot extraction for Table S17 and the UCSC non-coding hotspot track), extragenic SNVs were filtered both when merged splicing was the top modality and when secondary splicing attribution reached $\geq 0.30$, yielding 54,598 non-coding AVI $\geq 15$ SNVs and 0/32 splicing-led or $\geq 0.30$-threshold hits across the 16 distal CNS-open cCRE and 16 promoter hotspots in Table S17 (while 23/32 retain sub-threshold residual splicing attributions up to 0.292). Table S17 reports the single 10-bp variant-bin CNS-open flag and the parent ENCODE cCRE-span CNS-open flag (matching Table S16) in separate columns. Inside the 973,730-bp ±50-kb domains, qualifying non-coding AVI $\geq 15$ spanned 25,413 bp (2.61%), compressing inside predicted CNS-open chromatin to 13,334 bp (1.37%) at Phred $\geq 15$ and 4,439 bp (0.46%) at Phred $\geq 20$. At the cCRE element level across matched non-coding compartments, 471 predicted CNS-open cCREs carried median 9.96% (IQR 2.48%–22.87%) qualifying bases with AVI $\geq 15.0$ versus 6.45% (IQR 1.57%–12.44%) across 91 closed cCREs (two-sided Mann-Whitney $P = 2.44e-03$; all-scanned-bases sensitivity 563 vs 97, median 15.58% vs 7.85%, two-sided $P = 2.58e-04$; base-level descriptive OR = 3.574). All 18 wild-type-only GRCh38 binary tracks (7 bigBed tracks with AutoSql schemas and 11 bigWig tracks, including BED12 split-codon exon blocks on the PTM/crosslink track at display priority 4 [third bigBed track] so *BORCS8* Ser109 renders as two exon blocks totaling 3 nt across Exons 4 and 5, the curated 322-SNV track at display priority 5, and the neighbor-masked non-coding AVI $\geq 15$ track at display priority 9 matching all 54,598 SNVs) were compiled into a validated UCSC

Track Hub paired with a static HTML explorer pre-sorted by cohort, assay class, and descending unfitted class-matched priority with cohort filters and sort toggles (Data and Code Availability Inventory).

#### S6. Out-of-Sample External Evaluation on *BORCS7* Alleles and Public-Only Harmonized HPO Venn Architecture

**Out-of-Sample *BORCS7* Protocol and SpliceAI-2 Input Disclosure.** After locking the 322-SNV catalog, 94-SNV benchmark (zero *BORCS7* positives), 15-model wild-type human AlphaFold 3 ensemble, 25,056-SNV locus saturation atlas, and general five-class rules, we evaluated all nine distinct *BORCS7* variants (NM_144591.5 / NP_653192.2) reported in 11 individuals from 10 unrelated families (FI–FX, De Pace et al., medRxiv 2026-12-01, doi:10.64898/2026.12.01.26369150, Main Ref. 14) alongside our index family carrying homozygous p.Gln83Ter (2021 DGM abstract P63, doi:10.1055/a-1359-5026, Main Ref. 10; subsequent 2021–2022 abstracts, Main Refs. 11, 12; Daimagüler 2022 University of Cologne doctoral dissertation Section 4.2.1 pp. 70–82, Main Ref. 13; and Research Square preprint 2026-12-04, doi:10.21203/rs.3.rs-11967562/v1, Main Ref. 15; Table S18). The external De Pace et al. series comprises five coding SNVs (p.Val32Glu, p.Val39Glu, c.3G>C, p.Gln10Ter, p.Arg54Ter), three intronic canonical splice SNVs (c.204+2T>A, c.248+2T>C, c.270-2A>G), and one multi-exon deletion outside SNV scope. Native M0 logistic regression was fitted exclusively on the locked 94-SNV benchmark (reproducible within a maximum absolute difference of $4.9 \times 10^{-5}$). Because SpliceAI-2 checkpoints were not re-executed on external *BORCS7* SNVs, SpliceAI-2 1D/2D inputs to M0 are zero-imputed for the six *BORCS7* coding SNVs (the five external De Pace et al. coding SNVs plus index-family p.Gln83Ter; all six carry AVI splicing attribution $\leq 0.1883$, below the 0.40 splicing gate), and M0 is omitted for the three intronic canonical splice SNVs. In the saturation archive, the regulatory fallback draws from the two available chromatin/TF channels (DNase and ChIP-TF, excluding RNA-seq to match the primary rule), and zero of the ten *BORCS7* alleles trigger that fallback. Evaluations on the five functionally tested external alleles represent out-of-sample checks of frozen rules, whereas untested alleles (p.Val39Glu, c.204+2T>A, and 44 unresolved Class I ClinVar VUS) serve as open prospective predictions archived under a permanent Zenodo DOI. Of five functionally tested external variants, three follow standard consequence and 55-nt NMD classes (p.Arg54Ter, c.248+2T>C, c.270-2A>G), one represents a start-loss peripheral route (c.3G>C, bypassing the coding-missense Class I gate into Class IV via AVI Phred $23.96 \geq 18$, M0 0.1171, nominating expression/stability testing suitable for evaluating hypothesized Met2 re-initiation), and one provides a non-trivial missense structural-assay confirmation (p.Val32Glu). Index-family p.Gln83Ter evidence from Main Ref. 15 (His-SNAPIN co-purification retaining all six assayed subunits with 29.8% truncated BORCS7 recovery across 4 purifications; peripheral LAMP1 fluorescence 12.4% vs 6.5% across 3 paired transfections) is recorded separately in Table S15, kept distinct from the external De Pace et al. series, and excluded from the *BORCS7* HPO profile and variant benchmark.

**Missense Cluster, Base Rate, and Non-Missense Routing.** Variant c.95T>A (p.Val32Glu, chr10:102854381:T>A, gnomAD allele count 54/1,562,180, 0 homozygotes) carries pLDDT 90.22, 10 Å packing 159.2, 1.13 contacts (BORCS8 Val13 15/15 at 3.48 Å), AVI Phred 29.20, AVI AlphaMissense attribution 0.8229, and locked M0 0.5311, routing to Class I and matching preserved protein abundance with impaired BORCS5/BLOC1S1 co-immunoprecipitation, HeLa lysosome dispersal, and LC3B autophagy. Untested c.116T>A (p.Val39Glu, chr10:102854402:T>A, absent from gnomAD) carries pLDDT 90.26, packing 186.7, 4.13 contacts (BORCS5 Cys93/Tyr96/Gln97 and BORCS8 Met6), AVI Phred 31.70, AVI AlphaMissense attribution 0.8336, and M0 0.8329, routing to Class I as an open prospective prediction. Because c.95T>A and c.116T>A lie 21 bp apart in one spatial cluster and the substitution-aware Class I rule covers 341/684 (49.9%) of *BORCS7* sense missense SNVs, statistical resolution is coarse. Evaluating functionally validated p.Val32Glu alone (1 vs 36 controls and 1 vs 12 ordered-core controls) gave zero-shot AVI AlphaMissense attribution ROC-AUC 1.0000 / 1.0000 (AP 1.0000 / 1.0000; exact rank-chance probabilities 1/37 [$P = 0.027$] and 1/13 [$P = 0.077$]), standalone AVI Phred 0.9722 / 0.9167, and 10 Å packing 0.9444 / 0.8333. In the descriptive two-allele sensitivity check pooling clustered untested p.Val39Glu (2 vs 36 and 2 vs 12, violating cluster independence with chance probability 1/703), AVI AlphaMissense attribution scored 1.0000 / 1.0000, AVI Phred 0.9722 / 0.9167, and 10 Å packing 0.9583 / 0.8750. Nonsense c.28C>T (p.Gln10Ter, M0 0.9783) and c.160C>T (p.Arg54Ter, M0 0.9780) routed to Class IIIa, matching p.Arg54Ter mRNA depletion (~0.35× WT). All three canonical splice variants (c.204+2T>A, c.248+2T>C, c.270-2A>G; AVI splicing 0.901–1.065) routed uniformly via general DNA rules to Class II, while separate post-splicing columns in Table S18 document that terminal-exon p.(Asn90LysfsTer2) (N90K*) falls inside the NMD-escape Class IIIb tier alongside p.Gln83Ter (M0*

*0.9448). Table S15 separates 12 baseline alleles, 1 index-family* BORCS7 *p.Gln83Ter allele, and 6 out-of-sample external* BORCS7* alleles (19 alleles total).

**Public-Only Expanded 13-Gene HPO Matrix and Harmonized Venn.** All public *BORCS7* phenotype analyses exclude unpublished chart records and rely exclusively on the 57 harmonized HP:0000118 terms from De Pace et al. (n = 11, excluding mortality terms HP:0003811 and HP:0003826). Expanded 13 × 13 Lin BMA clustering (271 terms, Table S9c, Figure 1A–B) yielded BORC-5 intra-group mean 0.6055 vs BORC-5–HPS 0.1754 ($\Delta = 0.4302$), exact minimum $C(9,5) = 126$ permutation $P = 1/126 = 0.00794$ (Holm $P = 0.01587$), and 953/1,000 six-term draws at $P \leq 0.05$. The expanded public three-set harmonized Venn (Table S19, Figure 1C, 211 union terms across 13 roots: BLOC-1-specific A = 48, Shared B = 54, BORC-specific C = 142; exclusive and overlap counts: BLOC-1-only 44, Shared-only 24, BORC-only 112, BLOC-1 ∩ Shared 1, BLOC-1 ∩ BORC 1, Shared ∩ BORC 27, all three 2) expanded Shared-to-BORC overlap from 23/54 (42.6%) to 29/54 (53.7%) via six newly bridged phenotypes (HP:0002188 Delayed CNS myelination, HP:0009830 Peripheral neuropathy, HP:0010636 Schizencephaly, HP:0025100 Abnormal hippocampus morphology, HP:0032327 Interhemispheric cyst, and HP:0032388 Periventricular nodular heterotopia), noting the 142-versus-48 set-depth asymmetry between BORC-specific (34 individuals in 24 families: *BORCS5* 17/10, *BORCS8* 6/4, *BORCS7* 11/10) and BLOC-1-specific sets.

#### S7. Genome-Wide Physical Interactome (Orders 1–3), OMIM Phenotype Mapping, Provenance & Depth Audits, and Full-Universe BH/BY-FDR HPO Signature

**Textmining-Free Physical Network and Sensitivity Graphs.** Human physical interactions from STRING v12.0 (Taxon 9606; Main Ref. 45) were filtered on combined experimental and curated database probability ($1 - (1 - \text{exp})(1 - \text{db}) \geq 0.400$, zero textmining) and merged with the 11 direct EndoMAP.v1 crosslinks ($Q \leq 0.05$; Main Ref. 22), tracing orders 1–3 from either all eight BORC subunits (All-8 seeds) or the five BORC-specific subunits (*BORCS5*, *BORCS6*, *BORCS7*, *BORCS8*, *KXD1*; Spec-5 seeds). Promiscuous polyubiquitin hubs (UBC, UBB, UBA52, RPS27A) were excluded in the primary physical graph, while five sensitivity graphs retained polyubiquitin hubs, removed EndoMAP at 0.400 or 0.700 cutoffs, or used STRING functional networks (textmining-free experimental+database ≥ 0.700 and full combined ≥ 0.700). Curated EBI IntAct physical interactors (MI-score ≥ 0.40; Main Ref. 46) were annotated per gene in Table S21. Reactome mapped only two of eight BORC subunits (R-HSA-432722, R-HSA-199992; Main Ref. 47), and transient effectors *ARL8A*, *ARL8B*, *PLEKHM2*, and *KIF5B* lack OMIM disease annotations in HPO release v2026-09-01. Six HPS-axis genes carry neurological HPO terms (*AP3B1*, *AP3D1*, *BLOC1S5*, *BLOC1S6*, *HPS1*, and *HPS6*); excluding them reconciles the non-HPS signature and order-decay denominators from full neurological pools (2,134 − 6 = 2,128 order 1–3 non-HPS neurological interactors; 3,458 − 6 = 3,452 non-HPS external neurological OMIM genes).

**Global OMIM Information Content, Provenance Offset, and Query Term-Depth Audit.** Filtering OMIM phenotypic entries (aspect P, non-negated, within HP:0000118; Main Refs. 48, 49) yielded 8,465 OMIM diseases and 4,973 OMIM genes (3,460 neurological OMIM genes under HP:0000707; 3,463 including the three non-OMIM BORC-5 genes). Intra-BORC-5 similarity averaged Lin 0.5873 (range 0.4706–0.6882) and Resnik 1.9298 (mixed raw-JAX sensitivity 0.5514). On the sole OMIM-indexed pair (*BORCS8–SNAPIN*), Lin shifted from 0.5117 curated to 0.3765 raw OMIM (offset +0.1352; pure OMIM searches ranked *BORCS8* #818/4,972 [16.45%] and *SNAPIN* #2,646/4,972 [53.22%]; uncurated 3-gene mean 0.4167). Because OMIM genes carry a median of 20 terms versus 57 in external *BORCS7*, query term depth correlates with Lin similarity to raw OMIM *BORCS8* and *SNAPIN* (Spearman $\rho = +0.7510$ all OMIM; +0.6094 neuro OMIM; 20-term subsampling of *BORCS7* over 200 replicates gives median rank #624.5/4,972, IQR 409.5–848.2, 12.56%). Restricting the comparator pool to depth-matched OMIM genes with 45–75 HPO terms (n = 578 all OMIM; n = 561 neuro), external *BORCS7* (57 terms) still ranked #4/578 (top 0.69%; neuro #4/561, top 0.71%) against pure raw OMIM *BORCS8* and *SNAPIN* targets (#13/4,972, top 0.26% unstratified) and #1/578 (top 0.17%) adding Orphanet *BORCS5* (Table S20). In the provenance-unadjusted five-fold LOGO benchmark carrying the +0.135 curation offset, external *BORCS7* (#1/4,972, Lin 0.6275 vs *PRUNE1* 0.6066) and *BORCS5* (#1/4,972, Lin 0.6286 vs *ASNS* 0.6050) ranked first on Lin and Resnik, alongside *BORCS8* (#47 Lin / #37 Resnik), *BLOC1S1* (#62 Lin), and *SNAPIN* (#248 Lin / #14 Resnik).

**Permutations, Degree- and Depth-Adjusted Decay, 9-Complex Rank, and BH/BY-FDR Signature.** In provenance-unadjusted curated-versus-OMIM comparisons carrying the +0.135 curation offset, depth-matched random five-gene draws (3,000 draws) yielded 0/3,000 exceedances against 3,458 neurological OMIM genes (null = $0.3560 \pm 0.0511$, $Z = +4.53$, empirical floor $P < 3.3 \times 10^{-4}$) and 2,134 order 1–3 neurological interactors (null = $0.3626 \pm 0.0557$, $Z = +4.03$, $P < 3.3 \times 10^{-4}$). Across nine Mendelian complexes (comparing curated BORC-5 against eight raw OMIM complexes), BORC-5 (0.5873, rank 6 of 9) exceeded HOPS (0.4356), V-ATPase CNS (0.3489), and axonal kinesins (0.3421), approached hypomyelinating leukodystrophies (0.6178), and remained below NCL (0.6845), BLOC-1 HPS (0.6937), BLOC-2/3 HPS (0.7249), and AP-4 deficiency (0.7683). Because the +0.135 curation offset accounts for 89% of the gap between curated Order-0 BORC-5 (0.5873) and raw OMIM Order-1 non-HPS interactors (0.4356, while uncurated three-gene BORC averages 0.4167), no inferential P value is assigned to the mixed-provenance Order 0 versus Order 1 contrast. External order 1 to ≥4 decay across raw OMIM genes on the primary physical graph reached unadjusted $\rho = -0.0605$ ($P$ = 3.73e-04) from All-8 seeds (degree+depth partial $\rho = -0.0357$, $P = 0.0360$; degree-only $\rho = -0.0256$, $P = 0.132$) and $\rho = -0.0995$ ($P$ = 4.67e-09) from Spec-5 seeds (degree+depth partial $\rho = -0.0794$, $P$ = 2.98e-06). Across all six graphs (primary plus five sensitivity; Table S20), 6/6 replicate unadjusted (4/6 degree+depth-adjusted) under All-8 seeds, whereas 4/6 replicate unadjusted (pure STRING physical 0.700 $P = 0.191$, full STRING combined 0.700 $P = 0.109$) and 4/6 replicate degree+depth-adjusted (3/6 in both) under Spec-5 seeds. Exact one-sided Fisher tests with both Benjamini-Hochberg (BH-FDR) and arbitrary-dependence Benjamini-Yekutieli (BY-FDR) adjustment ran across all 19,095 phenotypic HP:0000118 terms with global OMIM IC ≥ 1.5 against 2,128 order 1–3 non-HPS neurological interactors (12 BH / 3 BY terms at $q < 0.05$) and 3,458 external OMIM neurological genes (14 BH / 2 BY; Table S22, Supplemental Figure S1D). The three BY-FDR-significant terms against order 1–3 interactors are HP:0006808 Cerebral hypomyelination (BY $q = 0.00038$; vs all OMIM neuro BY $q = 0.00040$), HP:0012110 Hypoplasia of the pons (BY $q = 0.0470$; vs all OMIM neuro BY $q = 0.0458$), and HP:0003429 CNS hypomyelination (BY $q = 0.0470$; vs all OMIM neuro BY $q = 0.0715$), whereas HP:0012690 T2 hypointense thalamus (2/5 vs 1/2,128 [0.05%], BH $q = 0.038$) drops to BY $q = 0.399$. Restricting the Fisher comparator pool to deeply annotated neurological genes with ≥35 direct HPO terms ($n = 830$ order 1–3 non-HPS interactors and $n = 1,295$ OMIM neurological genes; Table S22) retained 4 BH / 1 BY terms against interactors and 6 BH / 1 BY terms genome-wide: HP:0006808 Cerebral hypomyelination survived conservative BY-FDR in both (3/830, BH $q = 0.00017$, BY $q = 0.0017$; 7/1,295, BH $q = 0.00027$, BY $q = 0.0028$), while HP:0012110 Hypoplasia of the pons (20/830, BH $q = 0.0165$, BY $q = 0.1721$; 32/1,295, BH $q = 0.0233$, BY $q = 0.2428$) and HP:0003429 CNS hypomyelination (20/830, BH $q = 0.0165$, BY $q = 0.1721$; 43/1,295, BH $q = 0.0350$, BY $q = 0.3651$) remained BH-FDR significant and HP:0012690 T2 hypointense thalamus attenuated (BH $q$ = 0.205 / 0.085). In provenance auditing, manual MRI-level curation mapped 4/4 (100%) hypomyelinating BORC-5 genes directly to child term HP:0006808, whereas raw OMIM maps only 13/78 (16.7%) HP:0003429 neurological genes to HP:0006808 (7/43 [16.3%] in ≥35-term OMIM and 3/20 [15.0%] in ≥35-term interactors), and raw uncurated OMIM *BORCS8* (OMIM:620987) carries HP:0003429, HP:0012110, and HP:0012690 without HP:0006808 while raw OMIM *SNAPIN* (OMIM:621393) carries neither hypomyelination nor pontine hypoplasia; *BLOC1S1* also carries 16 curated terms below the 35-term depth filter.

#### S8. Multi-Omics Network Mining: Developmental BrainSpan, BioPlex 3.0 and OpenCell Proteomics, DepMap CRISPR Chronos, HPA Single-Cell, and Cross-Species Animal Models

**BrainSpan Developmental Human Brain RNA-seq.** To resolve human prenatal-to-adult brain expression across the 37-gene BORC/BLOC-1/ARL8/Ragulator/kinesin/HOPS/TFEB network, we mined the complete GENCODE v10 BrainSpan RNA-seq matrix (524 samples across 237 prenatal and 287 postnatal specimens spanning 8 post-conception weeks (PCW) to 40 years; Main Ref. 50). Legacy HGNC symbols (*LOH12CR1* for *BORCS5*, *C17orf59* for *BORCS6*, *C10orf32* for *BORCS7*, *MEF2BNB* for *BORCS8*, and *C19orf50* for *KXD1*) matched 37/37 network genes unambiguously by Ensembl gene identifier. Median RPKM trajectories across seven life stages (Early Prenatal 8–13 PCW, Mid Prenatal 16–24 PCW, Late Prenatal 25–37 PCW, Infancy 4–10 months, Childhood 1–11 years, Adolescence 13–19 years, Adult 21–40 years) plus cerebellum and thalamus medians are tabulated in Table S23. All eight BORC subunits are expressed from 8 PCW onward; *SNAPIN* peaks prenatally (18.69 RPKM at 25–37 PCW, prenatal-to-postnatal ratio 1.041), whereas *BORCS5* increases 54% postnatally (2.72 to 4.19 RPKM, ratio 0.649) alongside postnatal increases in *BORCS7* (7.14 to 8.90 RPKM, infancy peak 12.54) and *BORCS8* (4.08 to 4.79 RPKM).

**BioPlex 3.0 and OpenCell Proteomics, DepMap CRISPR, HPA Single-Cell, and Cross-Species Models.** Unbiased affinity-purification mass spectrometry from BioPlex 3.0 (HEK293T 10K and HCT116 5.5K networks; Main Ref. 51), resolved by canonical Swiss-Prot UniProt accessions to map legacy gene symbols (including *LOC729991*/Q96FH0 for *BORCS8*, *CNO*/Q9NUP1 for *BLOC1S4*, *MUTED*/Q8TDH9 for *BLOC1S5*, *PLDN*/Q9UL45 for *BLOC1S6*, *C7orf59*/Q0VGL1 for *LAMTOR4*, and *HBXIP*/O43504 for *LAMTOR5* while excluding readthrough *BORCS8-MEF2B*/Q02080), extracted 502 network interactions and recovered 25 of 28 intra-BORC subunit pairs identically in both HEK293T (25 pairs) and HCT116 (25 pairs), including all 7/7 intra-BORC partners for BORCS8. OpenCell HEK293T endogenous-tag quantitative proteomics (Main Ref. 52) quantified absolute protein copy numbers across 35 of 37 network proteins (all 8/8 BORC subunits; RUFY4 and PAX7 unquantified; 28 AP-MS edges and 9 subcellular localizations), identifying BORCS8 (27,936 copies per cell, 46.4 nM) as the lowest-abundance, stoichiometry-limiting BORC subunit, 8.7-fold below SNAPIN (243,189 copies, 404.0 nM), 5.6-fold below BLOC1S2 (155,504), 5.3-fold below BLOC1S1 (147,154), and 4.4-fold below BORCS7 (122,538). DepMap CRISPR Chronos scores across 1,257–1,258 cancer cell lines for the eight BORC subunits (1,257 for *BORCS8*, 1,258 for the remaining seven subunits; Main Ref. 53) showed mild cell-line depletion across all eight BORC subunits (mean Chronos −0.3287 in *SNAPIN* to +0.0243 in *BLOC1S1*; fraction essential $< -0.50$ spanning 0.0% to 12.2%), contrasting with strong essentiality in *VPS41* (−0.7734, 81.9%) and *LAMTOR2* (−0.6066, 61.7%). HPA v25.1 single-cell and single-nuclei profiles (Main Ref. 54) contrasted CNS excitatory neurons and oligodendrocytes against skeletal myonuclei and PAX7 myosatellite cells (*BORCS5* 59.6/144.1 vs 1.2 myonuclei nCPM; *BORCS7* 26.6/31.0 vs 0.2 myonuclei nCPM; Table S23). Cross-species organismal phenotypes combined 860 allele-level Mouse Genome Informatics (MGI) and International Mouse Phenotyping Consortium (IMPC) mouse phenotype records (183 unique genotypes, separating abnormal phenotype counts from normal-phenotype annotations) with Alliance of Genome Resources ortholog queries across all 37 network genes (Main Ref. 55), documenting 8/8 eight-subunit BORC ortholog conservation across mouse, zebrafish (ZFIN), worm (WormBase), and fly (FlyBase), embryonic, perinatal, or preweaning lethality across five mouse knockouts (*Borcs5*, *Borcs8*, *Bloc1s1*, *Bloc1s2*, *Snapin*), motor axonopathy in *Borcs7* Q87X, and total ZFIN phenotype annotations encompassing brain and eye defects in *borcs8* (25 total annotations), cerebellar hypoplasia and fourth-ventricle enlargement in *snapin* (21 total), locomotor/startle defects in *borcs7* (5 total), and eye/integument iridophore and melanocyte pigmentation defects in *bloc1s1* (37 total; Table S24).

#### S9. Primary-Source Patient-Level Neuroimaging Co-Occurrence Compilation and Exhaustive 5,040-Assignment Ordered-Core Control-Fold Sensitivity

**Primary-Source Patient-Level Neuroimaging Co-Occurrence and Vital-Status Stratification.** Every published individual across all five BORC-5 cohorts was audited row-by-row from open-access primary full texts and tables (53 individual rows in Table S25b; 5-gene summary in Table S25), tallying 53 individuals across 38 families. Seventeen early courses without postnatal MRI separated explicitly into 12 terminated fetuses across 11 pregnancies (elective or medical termination of pregnancy [ToP] for severe fetal CNS malformations, including one *BLOC1S1* twin gestation) and 5 spontaneous intrauterine fetal demises (IUFD), neonatal deaths, or early-infant deaths, alongside 32 evaluated postnatal brain MRIs and four surviving individuals without reported or reviewed postnatal MRI (with unreported primary fields coded as not reported [NR] separately from confirmed normal findings). In *BORCS5* (17 individuals, 10 families; Mencacci et al., Main Ref. 6), six protein-truncating variant (PTV) pregnancies were terminated at 21–25 weeks (F-V:1–3, F-VI:1, F-VII:1–2; all with markedly thin brainstems), zero spontaneous perinatal deaths occurred, and 9/9 neuroradiology-reviewed postnatal MRIs combined diffuse hypomyelination or markedly delayed myelination (F-VIII:2, F-IX:1) with a thin brainstem or small pons, while F-IV:1 (corpus callosum agenesis and polymicrogyria only) and Mahmood abstract-only MRI details were NR. In *BORCS8* (6 individuals, 4 families; De Pace et al., Main Ref. 5), zero terminations or perinatal deaths occurred, 5/5 primary De Pace et al. MRIs (FI:1, FI:2, FII:1, FII:2, FIII:1) showed both supratentorial hypomyelination and mild pontine hypoplasia, and 1/1 Abdel-Hamid et al. scan confirmed pontine hypoplasia with myelination NR (excluded from the 22-scan primary denominator; a separate fetal Cureus 2026 splice case is noted separately). In *BORCS7* (12 individuals, 11 families; De Pace et al., Main Ref. 14, and Cirak et al. index case, doi:10.21203/rs.3.rs-11967562/v1, Main Ref. 15), one pregnancy (FX:1) was terminated and two ended in spontaneous perinatal death (FII:2 stillbirth, FII:1 day-3 neonatal death); across 8 postnatal MRIs, 6/8 showed hypomyelination or delayed myelination (FIII:1, FIV:1, FV:1 normalizing at 5–10 years, FVI:1, FVIII:1, Cirak index; 1 confirmed unremarkable FI:1; 1 NR FIX:1), 3/8 showed pontine hypoplasia (FIV:1, FVI:1, Cirak index; 1 confirmed unremarkable FI:1; 4 NR FIII:1, FV:1, FVIII:1, FIX:1), and 3/8 documented both (3/4 with both features explicitly reported; FVII:1 had no MRI). In *BLOC1S1* (11 individuals, 7 families; De Pace et al., Main Ref. 8), two twin fetuses from one pregnancy (FVII:2a/b) were terminated at 20 weeks 4 days and two infants died early without MRI (FVII:1 day 1, FIV:1 before 1 year; FVII carries a 3.9-kb contiguous deletion), while 6/6 postnatal MRIs (FI:1, FII:1, FII:2, FIII:1, FV:1, FVI:1) showed profound hypomyelinating leukodystrophy with pontine dimensions NR (FV:2 lacked reviewed MRI). In *SNAPIN* (7 individuals, 6 families; Yousaf et al., Main Ref. 7), three pregnancies were terminated at 18–23 weeks (Family B II-3, Family C II-2, Family C II-3; brainstem dysgenesis in 2/3) and one ended in spontaneous IUFD at 26 weeks (Family A II-1), while postnatal MRIs in three live-born patients left co-occurrence NR across all three cases (Family E II-3 day-3 MRI showing pontocerebellar hypoplasia too early for myelination, myelination NR; Family D II-2 8-year MRI showing delayed myelination, pons NR; Karaca-1 bulbar hypoplasia, myelination NR). Across all 32 postnatal scans, hypomyelination or delayed myelination appeared in 27/32 (84.4%), pontine or brainstem hypoplasia in 20/32 (62.5%), and both in the same patient in 17/32 (53.1%) overall, 17/22 (77.3%) across primary BORC-specific cohorts, and 17/18 (94.4%) excluding the four *BORCS7* scans lacking explicit pontine statements.

**Exhaustive Ordered-Core Control-Fold Permutation Sensitivity.** Inside ordered helical cores (pLDDT $\geq 70$; 6 missense positives in 4 spatially independent positive clusters versus 12 missense controls in 8 spatially independent control-only clusters), we verified that refitted seven-feature M0 collapse (ROC-AUC 0.3750, AP 0.2997) persists across all alternative balanced fold assignments by exhaustively enumerating every balanced assignment of the eight control-only clusters while holding each of the four positive clusters in its own out-of-fold split. Across all 5,040 balanced 5-fold assignments ($8! / [2!2!2!1!1!] = 5,040$), refitted seven-feature M0 yielded median ROC-AUC 0.4722 (IQR 0.4167–0.5139, range 0.2361–0.5972, 62.8% below 0.50) and median AP 0.3405 (range 0.2578–0.4041). Across all 2,520 balanced 4-fold assignments ($8! / [2!]^4 = 2,520$), median ROC-AUC was identically 0.4722 (IQR 0.4167–0.5139, range 0.2361–0.6528, 60.2% below 0.50), confirming small-sample supervised collapse relative to unfitted AVI AlphaMissense attribution (ROC-AUC 0.9167, AP 0.8857).

#### Supplemental Note 1: Reproducible Primary Data Provenance and Verification

Every dataset analyzed in this study was assembled from public repositories without unpublished clinical cohorts, private patient phenotypes, or synthetic data:

1. **Cryo-EM-Fitted Reference (PDB 9TQB / EMD-56129):** Octameric *C. elegans* BORC structure fitted via crosslink-informed AlphaFold flexible refinement into the 7.8 Å cryo-EM map EMD-56129 (749 modeled Cα atoms and 5,896 heavy atoms; de Araujo et al. 2026, Main Ref. 20). Map EMD-62312 (Ge et al. Structure 2025, Main Ref. 21) serves as a qualitative literature comparator.

2. **Human AlphaFold 3 Octamer Ensemble & EndoMAP.v1 Crosslinks:** Fifteen wild-type human octamer models across three seeds (1,385 residues, 846 core residues at pLDDT $\geq 70$), matching GRCh38 translations except common polymorphism Ala157 in KXD1 (rs7648, AF 0.5467, 247,839 homozygotes; pLDDT 35.1, zero contacts), redistributed under the AlphaFold 3 Output Terms of Use. All seven inter-subunit and one intra-subunit within-BORC EndoMAP.v1 crosslinks (Sheet 2c rows 663, 664, 697, 698, 752, 921, 941, and 11316; Zenodo DOI 10.5281/zenodo.15194057) are evaluated in Table S14.

3. **ClinVar Normalization, Frameshift PTC Translation, and Study-Specific SCV Provenance:** Authoritative NCBI ClinVar VCV XML records (440 raw hits) filtered to 255 intragenic MANE Select variants (251 SNVs, 4 P/LP small frameshift indels with explicit indel anchor, first altered residue, translated PTC, and final exon-junction distance fields) with 100% GRCh38 reference identity, genomic-position exon assignment, and zero blank HGVS c. or coding consequence fields. Tumor-RNA entries citing PMID 31275557 (29 VCVs, 42 SCVs; 27 abnormal, 2 uncertain, 0 normal controls) remain segregated from germline cohorts.

4. **Allele-Exact gnomAD v4.1 PASS Annotation, MANE-Translated LOCO, and gnomAD v4.1.1 Constraint:** Variant observations derive from gnomAD v4.1 (9,753 raw records → 7,154 PASS → 73 disjoint PASS variants with reported

homozygotes: 71 SNVs and 2 indels), while gene-level LOEUF and missense O/E metrics match gnomAD v4.1.1 exome constraint. All 322 SNVs in Table S7 carry direct allele-exact gnomAD v4.1 PASS exome/genome homozygote counts and allele frequencies (195 in both exomes and genomes, 68 exome-only, 8 genome-only, 51 unobserved; NA when an allele or its exome/genome dataset is absent, distinct from observed 0; 13 ClinVar alleles carry PASS homozygotes: 10 coding/splice-region overlaps plus 3 UTR/intronic tumor-RNA entries).

5. **Unconditional Illumina SpliceAI-2 Checkpoints:** Two SHA-256-verified multispecies checkpoints (01: acd33bc8ce3b0d637fc9f6010e8d38d893935352c44ea6a3956ddf5cbf5958d7; 02: e9421aaf8610d178b4f85a1caeb88c006edcac6450ecb90c4a470de5caf3c343) executed unconditionally across all 322 public SNVs in 1D and exact top-1,024 2D modes.

6. **Direct 1-Mb AlphaGenome 2 and AlphaGenome Atlas AVI:** Direct AlphaGenome 2 (client v2.0.0) scored all 14 germline ClinVar P/LP SNVs across four tissues (Table S6) and quantified exact-endpoint MANE brain junction shifts across all 15 selected splice candidates (Table S6b, including *BLOC1S1* c.442C>G and distinguishing shifted non-canonical donor chr19:19186098-19186893(−) from canonical MANE Intron 2 chr19:19186098-19186892(−) in *BORCS8* c.150+1G>T). Published standalone AVI Phred and modality attributions are evaluated without training any secondary supervised model.

7. **GTEx v10, HPA v25.1, and HPO Ontology Provenance:** GTEx v10 bulk medians/eQTLs and HPA v25.1 brain/muscle profiles are cached locally. HPO release v2026-09-01 (JAX API retrieval 2026-11-20) spans 451 rows in Table S11 (341 literature-curated rows plus 110 JAX API rows, zero retracted literature). The 268-term sensitivity matrix (Table S9b) incorporates four secondary clinical series: Fisher Y et al., Am J Med Genet A 2025;197(11):e64164 (doi:10.1002/ajmg.a.64164); Mahmood A et al., Int J Dev Neurosci 2026;86(6):e70182 (doi:10.1002/jdn.70182); Abdel-Hamid MS et al., Clin Genet 2026;109(2):396-397 (doi:10.1111/cge.70075); and Tamhankar PM et al., Cureus 2026 (doi:10.7759/cureus.116976).

8. **Post-Translational Modification (PTM) Provenance, Stratified Controls, and 15-Model AF3 SASA:** Reviewed UniProtKB entries (preserving ECO codes) and EBI Proteins Proteomics PTM records (retrieved 2026-11-21) yielded 51 cataloged positions (28 phosphorylation, 18 ubiquitination-annotated lysines including 3 dual SUMOylation sites, BORCS5 Gly2 N-myristoylation, 3 standalone N-terminal acetylations, and BORCS6 Arg128 methylation). EBI sources comprise PRIDE PXD012174 (27/28 phosphosites; Ochoa D et al., Nat Biotechnol 2020;38(3):365-373, PMID: 31819260), PTMeXchange PeptideAtlas build 604 (18 di-Gly lysines across 7 PXDs, 40 UNIMOD:121 USIs; Kim W et al., Mol Cell 2011;44(2):325-340, PMID: 21906983), PeptideAtlas build 596 (3 SUMO2 annotations in PXD004927), and PXD003700 (BORCS6 Arg128). Human UniProtKB O95295 annotates SNAPIN Ser50 PKA phosphorylation by mouse homology (ECO:0000250 from Q9Z266), supported by human WT/S50A/S50D mutagenesis in INS-1 cells and human islet phosphoserine reactivity (Song WJ et al., Cell Metab 2011;13(3):308-319, PMID: 21356520), and de Araujo et al. (Main Ref. 20) tested SNAPIN S50A and S50E effects on BORC assembly. BORCS5 Gly2 N-myristoylation is supported by chemical proteomics (Broncel M et al., Angew Chem Int Ed 2015;54(20):5948-5951, PMID: 25807930; ECO:0000269) and G2A mutagenesis (Main Ref. 1). Across 46 EBI-supported positions, 36 carry exclusively shared isoform peptides logged in Table S12. Across all 15 models, SNAPIN Ser50 $O\gamma$ drops from rigid monomer mean 19.14 $Å^2$ (range 17.14–20.36 $Å^2$) to 0.00 $Å^2$ in all 15 octamers. Rigid Met1-excised N-atom SASA raises octamer N-SASA from 11.52 to 55.34 $Å^2$ (BORCS5 Gly2), 6.42 to 48.77 $Å^2$ (BLOC1S2 Ala2), and 8.38 to 49.58 $Å^2$ (SNAPIN Ala2) while monomer-to-octamer ΔSASA stays 0.00 $Å^2$. BORCS6 Arg128 acceptor SASA sums guanidinium nitrogens (NE+NH1+NH2 = 100.25 $Å^2$; NH1+NH2 = 85.37 $Å^2$). Low-confidence occupancy (pLDDT $< 70$) contrasted 22/28 phosphosites vs 2/18 ubiquitination-annotated lysines (two-sided Fisher $P = 1.03e-05$; excluding SNAPIN Ser50, $P = 3.44e-06$). Pooled ΔSASA (median 0.58 vs 21.79 $Å^2$, exploratory Mann-Whitney $P = 0.0258$) vanished after pLDDT stratification (within pLDDT $\geq 70$, median 46.03 vs 41.25 $Å^2$, $n = 6$ vs 16, $P = 1.000$; double-minimum-tail exact pLDDT-stratified rank-sum $P = 0.899$). Against unannotated BORC Ser/Thr/Tyr (80/181, 44.2%), low-confidence phosphosite enrichment persisted (Fisher $P = 9.06e-04$; joint subunit-by-residue stratified exact $P = 4.66e-04$; excluding BORCS6, $P = 1.70e-03$), whereas ubiquitination-annotated lysines matched unannotated BORC lysines (16/18 [88.9%] vs 39/48 [81.2%], Fisher $P = 0.713$). Intersecting all 51 PTM positions with 322 SNVs yielded 55 unique SNVs across 72 variant-

PTM pairs: 6 PTM-codon SNVs (4 amino-acid-altering VUS plus 2 synonymous alleles) and 49 flanking-only alleles within ±3 residues.

#### Supplemental Note 2: Guide to Main and Supplemental Tables

Both Main Tables (Tables 1–2, maintaining ≤ 8 main display items alongside Main Figures 1–6) and all twenty-nine Supplemental Tables (Tables S1–S25b, including S6b, S9b, S9c, and S25b; 31 tables total) are provided as standalone UTF-8 CSV files and compiled in the numerically typed multi-sheet Excel workbook listed in the Data and Code Availability Inventory:

- **Table 1:** Clinician-oriented 12-column summary of human disease status (OMIM / Orphanet / ClinGen), GENCODE v46 MANE Select transcript length, pure-CDS 3n exon symmetry, 55-nt NMD escape fraction, AlphaFold 3 core and interface fractions, residues modeled in PDB 9TQB, GTEx v10 CNS median TPM, gnomAD v4.1.1 LOEUF and missense O/E constraint, and ClinVar P/LP, unresolved clinical, and gnomAD PASS homozygote counts across all eight human BORC subunits.
- **Table 2:** Clinician-readable ten-row, 11-column stacked ablation and reference benchmark (Panel A: Full Benchmark $n = 94$; Panel B: Missense Reference) comparing supervised native models, unfitted full-cohort scores, the three-consequence-indicator baseline, and unfitted single-feature coding-missense references across spatially disjoint 5-fold CV, 8-gene LOGO, disjoint-chromosome CV, 8-gene missense (6 vs 36 across 4 positive clusters), ordered core (pLDDT ≥ 70, 6 vs 12; showing M0 collapse to 0.375 / 0.300 vs AVI AlphaMissense attribution 0.917 / 0.886, paired ΔROC +0.056, 95% CI −0.062 to +0.228), 3-positive-gene missense (6 vs 14), and pooled/nested 13/14 operating points (paired missense M0 Native minus M0 Genomic-Only: ΔROC +0.3009).
- **Table S1:** All 28 inter-subunit pairs comparing 15-model human AlphaFold 3 contact means and SDs, *C. elegans* PDB 9TQB integer contacts, human ordered-core Kirchhoff GNM cross-correlation means and SDs, and PDB 9TQB GNM cross-correlations.
- **Table S2:** Thirteen-gene × 22-column gene summary combining GTEx v10 CNS/non-CNS median TPMs, un-clumped *cis*-eQTL counts, and gnomAD v4.1.1 exome constraint metrics across all eight BORC genes and five BLOC-1 comparators.
- **Table S3:** Full GTEx v10 median TPM matrix across all 13 BORC and BLOC-1 genes and all 13 adult CNS regions.
- **Table S4:** Complete catalog of 255 localized GRCh38 MANE Select ClinVar variants (251 SNVs and 4 P/LP frameshift indels with translated PTC columns), genomic-position exon number, separate codon-start exon, VCV accessions, review stars, germline functional SCV flags, and structured tumor-RNA columns.
- **Table S5:** Complete catalog of 73 disjoint gnomAD v4.1 PASS variants with reported homozygotes (71 SNVs and 2 coding indels with corrected MANE Select coding consequences) storing both raw VEP and MANE-translated coding consequences.
- **Table S6:** Direct 1-Mb AlphaGenome 2 v2.0.0 four-tissue gene-level RNA-seq, splicing, and polyadenylation scorer outputs across all 14 germline ClinVar P/LP SNVs.
- **Table S6b:** Complete 15-variant coordinate-matched AlphaGenome 2 brain splice-junction table matching Figure 4C1–C2 row-for-row across germline P/LP, unresolved clinical (including *BORCS5* c.203-1G>T, *SNAPIN* c.129C>A, *BLOC1S1* c.152G>A, and *BLOC1S1* c.442C>G), flagged control (*BLOC1S1* c.202G>A), and tumor-RNA splice candidates (*SNAPIN* c.143G>A, *BLOC1S2* c.55G>A, *BLOC1S2* c.172+2T>G, *KXD1* c.254+1G>A), reporting brain splice-site and junction scores, canonical intron REF/ALT signals and percent changes, and strongest alternative junction REF/ALT signals, percent changes, pseudocount $+10^{-4}$ ratios, and raw ratios.
- **Table S7:** Complete 322-SNV Dual-Track master table with allele-exact gnomAD v4.1 PASS exome/genome counts (NA vs observed 0), separate disjoint control flag, zero blank HGVS c. or coding consequence fields,

MANE-translated LOCO, PTC-gated NMD sensitivity, Track 1 features, unconditional SpliceAI-2 1D/2D deltas, published AVI Phred and six derived modality attributions, native M0/M1 scores, substitution-aware five-class nominations, and structured tumor-RNA columns.

- **Table S8:** Complete 228-variant catalog separating 199 germline unresolved clinical SNVs (ranked within classes by unfitted class-matched predictors) from 29 tumor-RNA-annotated splicing SNVs, with allele-exact gnomAD counts and primary/secondary assay nominations.
- **Table S9:** Complete $12 \times 12$ HPO Lin BMA semantic similarity matrix across 252 primary terms (exported rounded to four decimal places).
- **Table S9b:** Complete $12 \times 12$ HPO Lin BMA matrix for the 268-term secondary clinical sensitivity analysis.
- **Table S9c:** Expanded $13 \times 13$ HPO Lin BMA matrix across 271 unique HP:0000118 terms incorporating public external *BORCS7* phenotypes (De Pace et al. 2026, $n = 11$, 57 terms; exact $P = 0.00794$, Holm $P = 0.01587$).
- **Table S10:** Complete 1,385-residue structural, elastic-network, MANE-translated LOCO depletion, and *in silico* sense-missense saturation atlas across all eight human BORC subunits.
- **Table S11:** Complete 451-row curated HPO evidence table (341 literature-curated rows with primary locators plus 110 JAX HPO API rows and documented exclusions).
- **Table S12:** Complete 51-site human BORC PTM atlas integrating UniProtKB/ECO evidence, EBI PRIDE/PeptideAtlas builds, PXDs, spectral USIs, 15-model AF3 SASA means/SDs/ranges, rigid Met1-excised N-atom SASA, and all 55 overlapping or ±3-residue flanking SNVs.
- **Table S13:** Complete 21-row prioritized allele table matching the Top 18 germline unresolved clinical SNVs shown in Figure 6C row-for-row (14 Class I + 3 Class II + 1 Class IIIb ranked by class-matched unfitted predictors), supplemented with two tumor-RNA splicing reference alleles (*SNAPIN* c.143G>A, *BLOC1S2* c.55G>A) and flagged population control *BLOC1S1* c.202G>A (p.Asp68Asn, 6 homozygotes) with brain AlphaGenome 2 junction REF→ALT summaries (complete 15-variant breakdown in Table S6b) and allele-exact gnomAD PASS homozygote counts.
- **Table S14:** Complete evaluation of all seven within-BORC inter-subunit EndoMAP.v1 crosslinks plus the intra-subunit BORCS6 Lys224–Lys119 link (row 11316), reporting XlinkX scores, residue pLDDTs, 15-model AF3 Cα–Cα and Nζ–Nζ means, SDs, min–max ranges, and 30 Å compliance counts.
- **Table S15:** Published allele-by-endpoint functional audit spanning 19 BORC alleles across five genes separating 12 pre-lock alleles, 1 index-family *BORCS7* p.Gln83Ter row (Research Square 2026-12-04), and 6 out-of-sample external *BORCS7* alleles, contrasting structural/genomic features and assay-class assignments against published assembly, cellular lysosome-rescue, and autophagy outcomes.
- **Table S16:** Complete catalog of all 660 ENCODE cCREs (GRCh38, zero missing Z-scores) within ±50 kb of the eight human BORC gene bodies, annotated with AlphaGenome 2 predicted CNS cell-type accessibility peaks (including explicit prefrontal-cortex DNase-only designation for 19 DNase-only open elements), distance-normalized prefrontal cortex Hi-C contact Z-scores, GTEx Brain *cis*-eQTL overlaps, and neighbor-masked peak non-coding AVI Phred.
- **Table S17:** Complete 53-row catalog of neighbor-masked non-coding promoter, deep-intronic cryptic-splicing, deep-intronic regulatory, and distal predicted CNS-open cCRE hotspots across all eight BORC genes (0/32 splicing-led or $\geq 0.30$-threshold hits across combined distal and promoter hotspots; 23/32 retain sub-threshold residual splicing attributions up to 0.292), separating single 10-bp variant-bin CNS-open status from parent cCRE-span CNS-open status alongside GRCh38 coordinates, AVI Phred, leading modality, ENCODE cCRE accession, dominant predicted CNS cell type, predicted Hi-C contact Z-score, and clickable AlphaGenome Atlas URLs.
- **Table S18:** Out-of-sample evaluation of locked structural models, precomputed saturation scores, locked 94-SNV native M0 fits (with SpliceAI-2 zero-imputation disclosure across the five external coding SNVs plus index-family p.Gln83Ter), and general DNA five-class routing across all nine external *BORCS7* variants (5

tested: 1 non-trivial missense p.Val32Glu, 3 consequence-class, 1 peripheral start-loss c.3G>C; 4 untested incl. p.Val39Glu, plus p.Gln83Ter comparator).

- **Table S19:** Complete 211-row public-only harmonized three-set HPO Venn membership table (HPO release 2026-09-01, 13 harmonization roots) contrasting BLOC-1-specific (48), Shared (54), and BORC-specific subunits including public external *BORCS7* (142), flagging the six terms bridged into Shared-and-BORC overlap (23/54 → 29/54).
- **Table S20:** Unified 33-row nosological-entity summary table compiling five-fold LOGO retrieval ranks across 4,972 OMIM genes, 3,000-draw depth-matched permutations, curation-provenance and query term-depth sensitivity controls (including depth-matched 45–75 term retrieval #4/578 [top 0.69%] vs pure OMIM *BORCS8*+*SNAPIN* and #1/578 [top 0.17%] vs 3 uncurated JAX targets), nine-complex cohesion benchmarking (BORC-5 rank 6 of 9), and unadjusted plus degree- and HPO-depth-adjusted network-order decay across all 12 graph × seed combinations.
- **Table S21:** Complete 2,943-gene Order 0–3 physical interactome × OMIM × HPO master table (STRING v12.0 physical exp+db ≥ 400 + EndoMAP.v1, zero textmining, polyubiquitin hubs removed), listing Lin and Resnik BMA to BORC-5, OMIM disease identifiers and names, shortest physical and functional paths, EndoMAP crosslinks, and EBI IntAct curated seed overlaps.
- **Table S22:** Complete 85-row full-universe BH-FDR and arbitrary-dependence BY-FDR BORC-5 HPO signature table across all 19,095 phenotypic HP:0000118 terms (IC ≥ 1.5), contrasting BORC-5 against 2,128 order 1–3 non-HPS neurological interactors (12 BH / 3 BY at $q < 0.05$), 3,458 external OMIM neurological genes (14 BH / 2 BY), and depth-matched (≥35 HPO terms) sensitivity backgrounds.
- **Table S23:** Complete 37-gene BORC-network multi-omics atlas integrating BrainSpan developmental human brain RNA-seq across all seven prenatal-to-adult life stages (524 samples, including Adolescence 13–19 years, plus cerebellum and thalamus medians), HPA v25.1 single-cell excitatory neuron, oligodendrocyte, skeletal myonuclei, and PAX7 myosatellite counts (nCPM), DepMap CRISPR Chronos cell-line essentiality (up to 1,258 cell lines; 1,257 for *BORCS8*), OpenCell HEK293T absolute protein copy numbers (35/37 quantified; all 8/8 BORC subunits) and subcellular localizations, and UniProt-resolved BioPlex 3.0 HEK293T and HCT116 AP-MS BORC partner counts (25/28 intra-BORC pairs in both lines).
- **Table S24:** Complete 37-gene cross-species organismal model catalog integrating 860 allele-level MGI/IMPC mouse phenotype records (183 unique genotypes; abnormal phenotype counts excluding normal-phenotype records, lethality, neurological, and muscular phenotypes plus representative alleles) with Alliance of Genome Resources ortholog symbols and total phenotype counts across all 37 genes in zebrafish (ZFIN), worm (WormBase), and fly (FlyBase).
- **Table S25:** Gene-level primary-source postnatal brain MRI co-occurrence summary across all five BORCopathy genes (53 published individuals in 38 families; explicitly separating 12 terminated fetuses across 11 pregnancies [6 *BORCS5*, 3 *SNAPIN*, 2 *BLOC1S1* twins in 1 pregnancy, 1 *BORCS7*] from 5 spontaneous fetal, neonatal, or early-infant deaths [2 *BORCS7*, 2 *BLOC1S1*, 1 *SNAPIN*]; 32 postnatal MRIs), quantifying hypomyelination or delayed myelination (27/32), pontine or brainstem hypoplasia (20/32), same-patient co-occurrence (17/32 overall; 17/22 [77.3%] across primary BORC-specific cohorts; 17/18 [94.4%] excluding four *BORCS7* scans lacking explicit pontine statements), and explicit patient IDs while distinguishing unreported fields (NR) from confirmed normal scans.
- **Table S25b:** Individual-patient 53-row catalog mapping every published individual across all 38 families (*BORCS5* 17, *BORCS8* 6, *BORCS7* 12, *BLOC1S1* 11, *SNAPIN* 7) with primary source, family and individual ID, biallelic variant, vital-status category (ToP vs spontaneous fetal/neonatal/early-infant death vs postnatal survivor/childhood death), exact primary MRI myelination and pontine/brainstem descriptions, and composite co-occurrence flags matching Table S25 row-for-row.

#### Data and Code Availability Inventory

- `README_REPRODUCE_v29.md`: Step-by-step offline rebuild commands (`01` through `08`, including `04d --relabel-cached`, `04e --offline-rebuild`, `05b --offline-rebuild`, `06b`, `06c`, `06d`, `06e`, and `07b`) and runtime instructions.
- `LICENSES_AND_DATA_TERMS.md`: Third-party database licenses (BrainSpan, BioPlex 3.0, OpenCell, DepMap, MGI/IMPC, Alliance of Genome Resources, STRING v12.0, EBI IntAct, Reactome, OMIM, HPO), AlphaFold 3 Output Terms of Use notice, DeepMind AlphaGenome non-commercial / non-training compliance record, ENCODE data policy, and MIT code license.
- `requirements_v29.txt`: Pinned Python package versions verified in clean offline end-to-end rebuild testing.
- `SHA256SUMS.txt`: Root cryptographic SHA-256 manifest verifying every file on disk and inside the public scientific archive.
- `00_Public_Inputs/`: Compressed human AlphaFold 3 octamer models (`af3_human_15models/*.cif.gz`), PDB 9TQB (`pdb_00009tqb.cif.gz`), verbatim EndoMAP.v1 within-BORC crosslink table (`endomap_v1_borc8_within_complex_crosslinks.tsv`), ClinVar XML records, gnomAD v4.1 PASS tables (`gnomad_variants_pass/*.json`), GTEx v10, HPA v25.1 (`borc_network_39genes_single_cell_single_nuclei_atlas.tsv`), frozen multi-omics caches (`multiomics_v29/`: BrainSpan 524-sample JSON, BioPlex 3.0 AP-MS JSON, OpenCell copy-number/AP-MS JSON, 37-gene Alliance cross-species JSON, 860-record MGI/IMPC mouse TSV, DepMap master JSON), GENCODE v46 GTF snapshots (`gtf_*.json`), frozen ±50-kb non-BORC GENCODE v46 neighbor-exon snapshot (`borc8_neighbor_genes_gencode_v46_exons_50kb.tsv`), public-only HPO caches and harmonized 3-set Venn inputs (`hpo_venn_inputs/`, excluding unpublished clinical-chart records), genome-wide STRING v12.0 / EBI IntAct / Reactome / JAX OMIM HPO `v2026-09-01` snapshots (`network_omim_hpo_v21/`), locus saturation archive, UCSC ENCODE ±50-kb cCRE snapshot (`borc8_encode_ccres_50kb_ucsc_v19.tsv`), `hg38.chrom.sizes`, and UniProtKB/EBI PTM snapshots (`ptm_uniprot_ebi/*.json`).
- `01_Gene_Anchors_and_Variants/` through `04_Track3_MultiAtlas_DualTrack_Synthesis/`: Normalized GRCh38 catalogs, frozen upstream SpliceAI-2, AlphaGenome 2, and neighbor-masked full-locus AlphaGenome Atlas saturation outputs, Track 1–3 tables, and JSON summaries.
- `05_Figures_and_Tables/Figures/`: Main Figures 1–6 and Supplemental Figures S1–S3 in four publication formats (`450-DPI PNG`, `PDF`, `SVG`, `PPTX`).
- `05_Figures_and_Tables/Tables/`: 31 standalone CSV tables (`csv/Table_1_*.csv`, `Table_2_*.csv`, `Table_S1_*.csv` through `Table_S25b_*.csv`, including `Table_S6b_AG2_15_Brain_Jxn.csv` and `Table_S25b_BORC5_53_Patients.csv`) and `BORC_Systems_DualTrack_Tables_Main_and_Supplement_v29.xlsx`.
- `06_Manuscript/`: Public Main Manuscript (`.md`, `.docx`, `medRxiv_Preprint.pdf`, `AJHG_Review_Manuscript.pdf`), Supplemental Material (`.md`, `.docx`, `Supplement.pdf`), and `Manuscript2_v29_Verification_Audit_Report.json`.
- `07_Code/`: All 16 public reproducible Python scripts (`01_refresh_public_inputs_v10.py` through `08_build_manuscript2_public_v29.py`, including `04e`, `05b_mine_multiomics_animal_models_and_brainspan_v29.py`, `06c_external_borcs7_out_of_sample_validation_v28.py`, `06d_borc_network_order1to3_omim_hpo_entity_v28.py`, `06e_v29_clinical_mri_and_core_fold_sensitivity.py`, `07_generate_manuscript2_figures_and_tables_v29.py`, and `07b_build_ucsc_trackhub_and_explorer_v29.py`).

- `08_UCSC_TrackHub_and_Explorer/`: Validated wild-type-only GRCh38 UCSC Genome Browser Track Hub (`hub.txt`, `genomes.txt`, `hg38/trackDb.txt`, 18 compiled `bigBed`/`bigWig` binary tracks with BED12 split-codon PTM exons at display priority 4, AutoSql schemas, `borc8_v29_hub_description.html`, sortable interactive `index.html` explorer, and `README_UCSC_TrackHub_and_Zenodo_v29.md`).

### Supplemental Figure S1

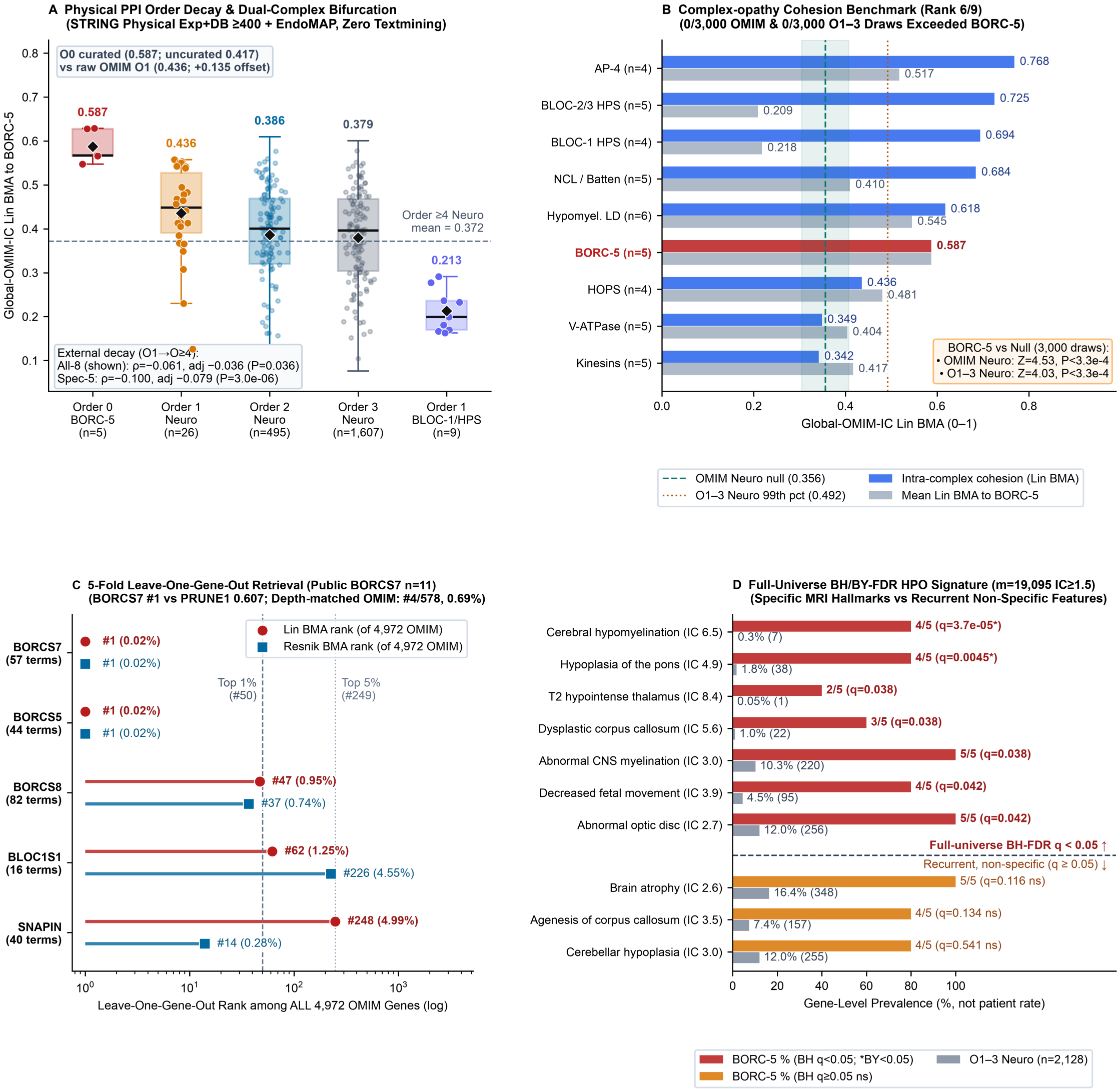



**Supplemental Figure S1. Degree- and depth-adjusted physical interactome order decay, complex-opathy cohesion benchmarking, provenance- and depth-controlled retrieval from public external *BORCS7* phenotypes alone, and full-universe BH/BY-FDR HPO signature of BORC-5.**

(A) Global-OMIM-IC Lin Best-Match-Average (BMA) similarity to BORC-5 across network orders in the textmining-free physical human interactome (STRING v12.0 physical exp+db $\geq 400$ + EndoMAP.v1, polyubiquitin hubs removed), contrasting curated BORC-5 (Order 0, 0.587; uncurated three-gene mean 0.417) with 26 Order-1 non-HPS neurological interactors (0.436; mixed curation provenance carries the +0.135 offset without an inferential P value), monotonic external decay across raw OMIM Orders 1–≥4 (All-8 shown: unadjusted Spearman $\rho = -0.061$, joint degree- and HPO-depth-adjusted partial $\rho = -0.036$, $P = 0.036$; Spec-5 unadjusted $\rho = -0.100$, $P = 4.7 \times 10^{-9}$, adjusted partial $\rho = -0.079$, $P = 3.0 \times 10^{-6}$), and immediate one-hop divergence of nine BLOC-1/2/3 HPS genes (0.213; Tables S20–S21).

(B) Provenance-unadjusted intra-complex Lin BMA cohesion (blue/red bars) versus mean similarity to BORC-5 (gray bars) across curated BORC-5 (rank 6 of 9 complexes) and eight raw OMIM-annotated reference Mendelian disease complexes, calibrated against 3,000 annotation-depth-matched random five-gene draws from all 3,458 external OMIM neurological genes (null = 0.356, $Z = +4.53$, empirical floor $P < 3.3 \times 10^{-4}$) and 2,134 order 1–3 neurological interactors (including six neurological HPS genes; 99th pct = 0.492, $Z = +4.03$, $P < 3.3 \times 10^{-4}$).

(C) Five-fold leave-one-gene-out retrieval ranks among all 4,972 OMIM genes on Lin BMA (red circles) and Resnik BMA (blue squares), ranking author-mapped external *BORCS7* alone (57 terms; Lin 0.6275 vs *PRUNE1* 0.6066) and *BORCS5* first (rank 1, top 0.02%) in the curated-vs-OMIM benchmark. Controlling target provenance against raw uncurated OMIM targets (*BORCS8* + *SNAPIN*) alone, external *BORCS7* ranked #13/4,972 (top 0.26%) unstratified and #4/578 (top 0.69%) within the depth-matched 45–75 HPO term pool (Table S20).

(D) Gene-level prevalence (k/5 genes) across ten neuroimaging and clinical HPO terms in curated BORC-5 versus 2,128 order 1–3 non-HPS neurological interactors (gray; excluding six neurological HPS genes), with both Benjamini-Hochberg (BH-FDR) and conservative Benjamini-Yekutieli (BY-FDR) q values adjusted across all 19,095 phenotypic HPO terms at global OMIM IC $\geq 1.5$ without pre-filtering. Three core neuroimaging terms spanning two hallmarks survive BY-FDR $q < 0.05$ against order 1–3 interactors (cerebral hypomyelination BY $q = 0.0004$, pontine hypoplasia BY $q = 0.047$, CNS hypomyelination BY $q = 0.047$; cerebral hypomyelination and pontine hypoplasia also survive against all 3,458 OMIM neurological genes; note manual-versus-OMIM child-term granularity in Supplemental Methods S7), whereas rare two-gene sub-terms (T2 hypointense thalamus, BY $q = 0.399$) and recurrent non-specific features (brain atrophy BH $q = 0.116$) do not (Table S22).

### Supplemental Figure S2

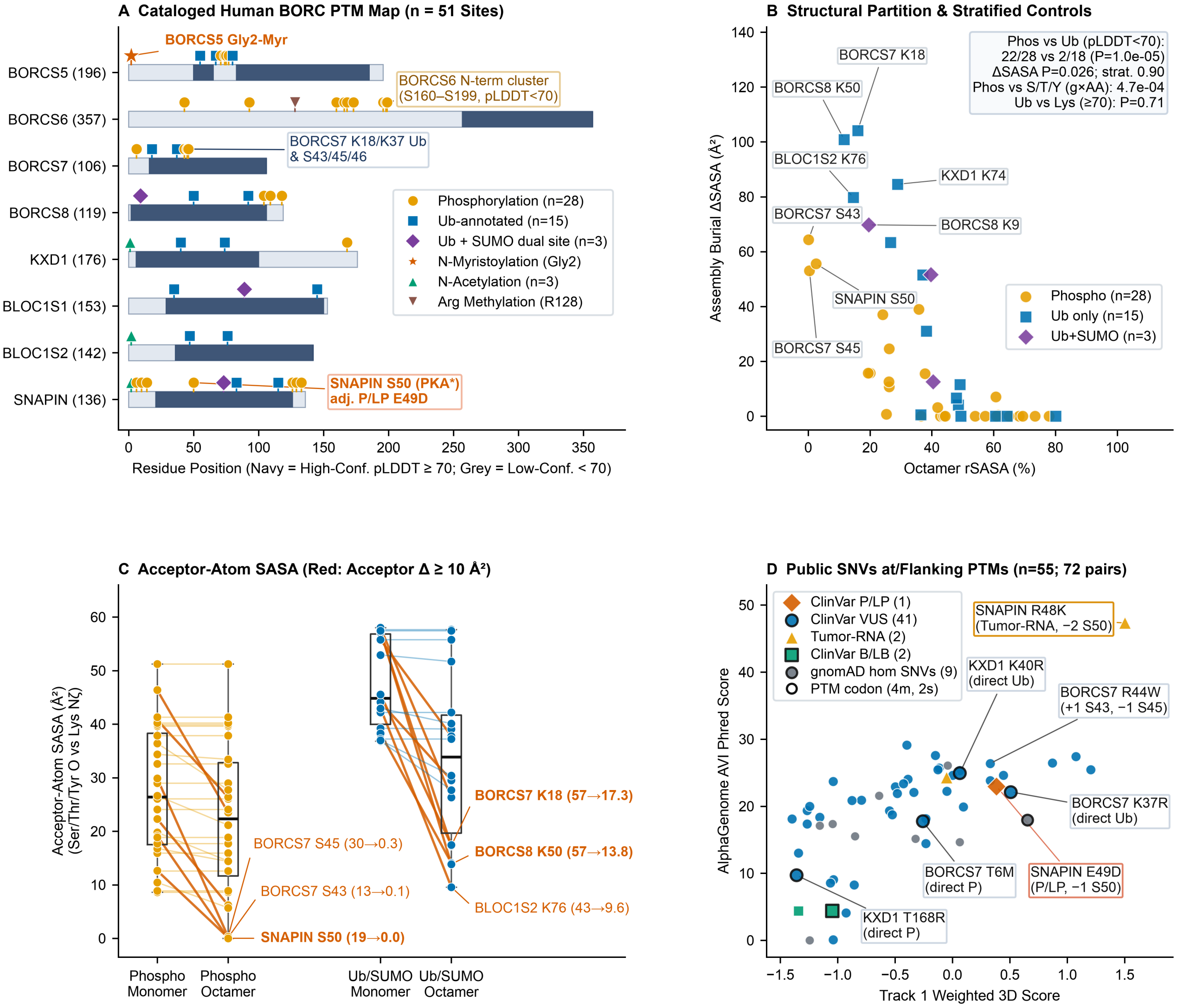



**Supplemental Figure S2. Cataloged post-translational modification (PTM) positions, 15-model AlphaFold 3 solvent accessibility, and overlapping public GRCh38 SNVs across human BORC.**

(A) Positions of 51 cataloged modifications on the eight human BORC sequences. Navy segments have mean pLDDT $\geq 70$; light gray segments have mean pLDDT $< 70$. The asterisk in "SNAPIN S50 (PKA*)" indicates that human UniProtKB annotates SNAPIN Ser50 PKA phosphorylation by mouse homology (ECO:0000250), supported separately by human mutagenesis and islet phosphoserine reactivity (Supplemental Note 1).

(B) Mean octamer relative SASA and rigid assembly-induced residue burial (ΔSASA) for 28 phosphosites and 18 ubiquitination-annotated lysines, including three SUMO-coannotated sites. The inset reports background comparisons against unannotated BORC Ser/Thr/Tyr and Lys residues; Table S12 gives 15-model dispersion.

(C) Paired isolated-chain and octamer acceptor-atom SASA for these 46 sites. Red lines mark a mean acceptor-atom loss $\geq 10$ $Å^2$. SNAPIN Ser50 Oγ averaged 19.14 $Å^2$ in the isolated chain (15-model range 17.14–20.36 $Å^2$) and 0.00 $Å^2$ in each of the 15 assembled models.

(D) Mapping of all 55 unique public GRCh38 SNVs intersecting or flanking the 51 PTM positions (6 direct PTM-codon variants [4 amino-acid-changing, 2 synonymous] and 49 flanking variants within ±3 residues across 72 variant-PTM pairs), marking germline likely pathogenic *SNAPIN* p.Glu49Asp immediately adjacent to SNAPIN Ser50.

### Supplemental Figure S3

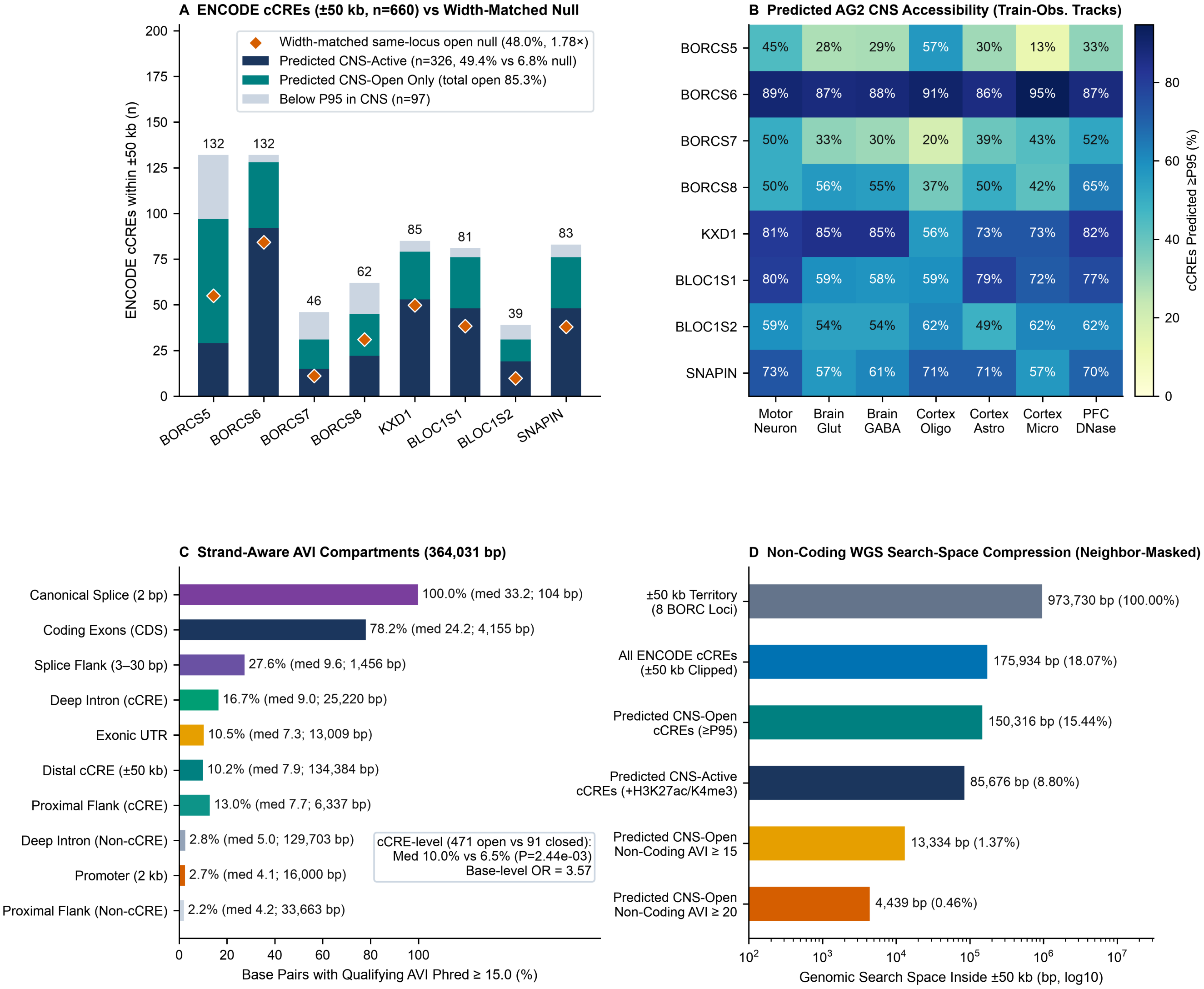


**Supplemental Figure S3. AlphaGenome 2 predicted human CNS chromatin, width-matched same-locus null control, and neighbor-masked strand-aware non-coding AVI saturation across the eight human BORC loci.**

(A) ENCODE candidate *cis*-regulatory elements (cCREs, n = 660, zero missing UCSC combined Z-scores) within ±50 kb of each BORC gene body partitioned by AlphaGenome 2 predicted human CNS chromatin state (training-observed assay-tissue conditions): predicted CNS-active (n = 326, 49.4% vs 6.8% width-matched null, 7.31×), predicted CNS-open only (total open n = 563, 85.3% vs 48.0% null, 1.78×), and below P95 (n = 97). Red diamonds mark exact width-matched same-locus non-cCRE null expectations per gene (reported descriptively).

(B) Percentage of ±50-kb ENCODE cCREs meeting the 95th non-cCRE background percentile across seven AlphaGenome 2 predicted human CNS tracks (motor neuron ATAC-seq, five brain/motor-cortex single-cell ATAC-seq lineages, and dorsolateral prefrontal cortex DNase-seq; Table S16).

(C) Percentage of base pairs with qualifying neighbor-masked AVI Phred ≥ 15.0 (masking 55,340 bp overlapping neighboring GENCODE v46 exons ±10 bp or extragenic splicing attributions) across all 10 strand-aware compartments (CDS, canonical 2-bp splice sites, and 8 non-coding compartments including proximal flank cCRE and non-cCRE compartments) spanning exactly 364,031 scanned base pairs (1,092,093 SNVs, including 16,000 bp of 2-kb promoters), showing internal AlphaGenome element-level Mann-Whitney concordance across 471 predicted CNS-open versus 91 closed cCREs (median 9.96% vs 6.45%, two-sided $P = 2.44 \times 10^{-3}$; descriptive base-level OR = 3.57) and 16.7% versus 2.8% inside deep-intronic cCREs versus non-cCRE deep introns.

(D) Non-coding whole-genome sequencing (WGS) search-space compression clipped inside the 973,730-bp ±50-kb BORC regulatory territory from all ENCODE cCREs (18.07%) and predicted CNS-active cCREs (8.80%) to neighbor-masked predicted CNS-open qualifying high-impact bases at AVI Phred ≥ 15 (13,334 bp, 1.37%) and ≥ 20 (4,439 bp, 0.46%; Table S17).
